# Where does a stroke ICU trajectory simulator lose accuracy in other hospitals?

**DOI:** 10.64898/2026.12.12.26370303

**Authors:** Ping Lei, Yanyi Xu, Yuxia Zhang, Nicolas Ray, Ying Gao

## Abstract

**Objective:** Our stroke ICU trajectory simulator models changes in patient condition, fulfilment of transfer-readiness criteria, and ICU exit as distinct steps. We assessed its performance across hospitals, where predictions diverged from records, and whether revised inputs or additional training data improved accuracy.

**Materials and Methods:** We externally validated the frozen MIMIC-IV simulator in 2,911 patients with stroke from 36 US eICU hospitals, against a frozen gradient boosting model (GBM). The primary measure was the 24-hour live ICU exit Brier score, with hospital-bootstrap 95% confidence intervals (CIs). Subsequent analyses revised respiratory-support and Glasgow Coma Scale (GCS) mappings (Part 2) and expanded training data with held-out hospital evaluation (Part 3); neither was an independent validation.

**Results:** Prediction accuracy was similar (Brier 0.1591 vs 0.1587; difference +0.0003, 95% CI −0.0030 to 0.0036). The simulator predicted 77% would meet transfer criteria within 72 hours, versus 44% derived from eICU records, revealing a discrepancy before ICU exit. Revising inputs improved simulator accuracy without parameter changes (Brier difference −0.0105, 95% CI −0.0182 to −0.0047); GBM also improved. After updating, the simulator remained less accurate than refitted GBM (+0.0091, 0.0062 to 0.0127). Additional training hospitals modestly improved the simulator (−0.0029, −0.0045 to −0.0017), but GBM gained more (difference in gains +0.0022, 0.0012 to 0.0031) and remained more accurate (+0.0084, 0.0053 to 0.0121).

**Discussion:** The simulator did not outperform GBM, but its structure exposed discrepancies obscured by overall accuracy measures.

**Conclusion:** Across hospitals, accurate prediction also depends on how local records are interpreted and mapped to model inputs.

## BACKGROUND AND SIGNIFICANCE

When patients with stroke can leave the intensive care unit (ICU) depends not only on their need for intensive care but also on clinical decisions, bed availability and receiving wards. Conventional ICU length-of-stay models predict departure directly. Yet their accuracy may decline across hospitals,[1–4] and an overall prediction offers little insight into where discrepancies arise.

We recently developed a stroke ICU trajectory simulator using MIMIC-IV, a single-centre database.[5] The simulator follows patients hour by hour, modelling changes in clinical condition, fulfilment of pre-specified transfer-readiness criteria, and whether patients remain in the ICU, transfer or leave. These criteria combine fixed clinical and record-derived conditions, including absence of respiratory support and stable neurological assessments; they do not represent clinicians’ transfer decisions. By distinguishing these stages, the simulator allows prediction discrepancies to be examined along the ICU pathway. At the development centre, its 24-hour accuracy did not differ clearly from that of the best direct prediction model, while calibration was better at 48 and 72 hours. Removing any stage reduced accuracy.[5]

However, the criteria rely on Glasgow Coma Scale (GCS) assessments, respiratory support and infusion records, which may be documented differently across hospitals. Whether the simulator retains its predictive performance elsewhere therefore requires independent external validation in a different setting. Beyond overall accuracy, we also ask whether its staged structure can locate discrepancies and whether refining input definitions or adding training data can improve predictions.

## OBJECTIVE

We evaluated the simulator in three parts. Part 1 independently validated the frozen simulator against the best-performing frozen direct prediction model, examined where prediction discrepancies arose, and assessed variation across hospitals. Part 2 examined whether revising input definitions identified as potentially problematic improved prediction accuracy. Part 3 used the revised inputs and progressively expanded training data to assess how both models benefited from additional patients and hospitals. Parts 2 and 3 were designed after earlier results were known, in the same hospitals; they are follow-up analyses, not independent external validations.

## MATERIALS AND METHODS

### Data and population

We used the eICU Collaborative Research Database (eICU-CRD) version 2.0, containing de-identified records of ICU admissions across US hospitals in 2014–2015.[6–8] The starting cohort was our established stroke cohort of 8,279 first ICU unit stays in 176 hospitals.[9] We excluded 2,693 stays with unspecified stroke subtype, which was required by the simulator (Figure 1).

**Figure 1.**
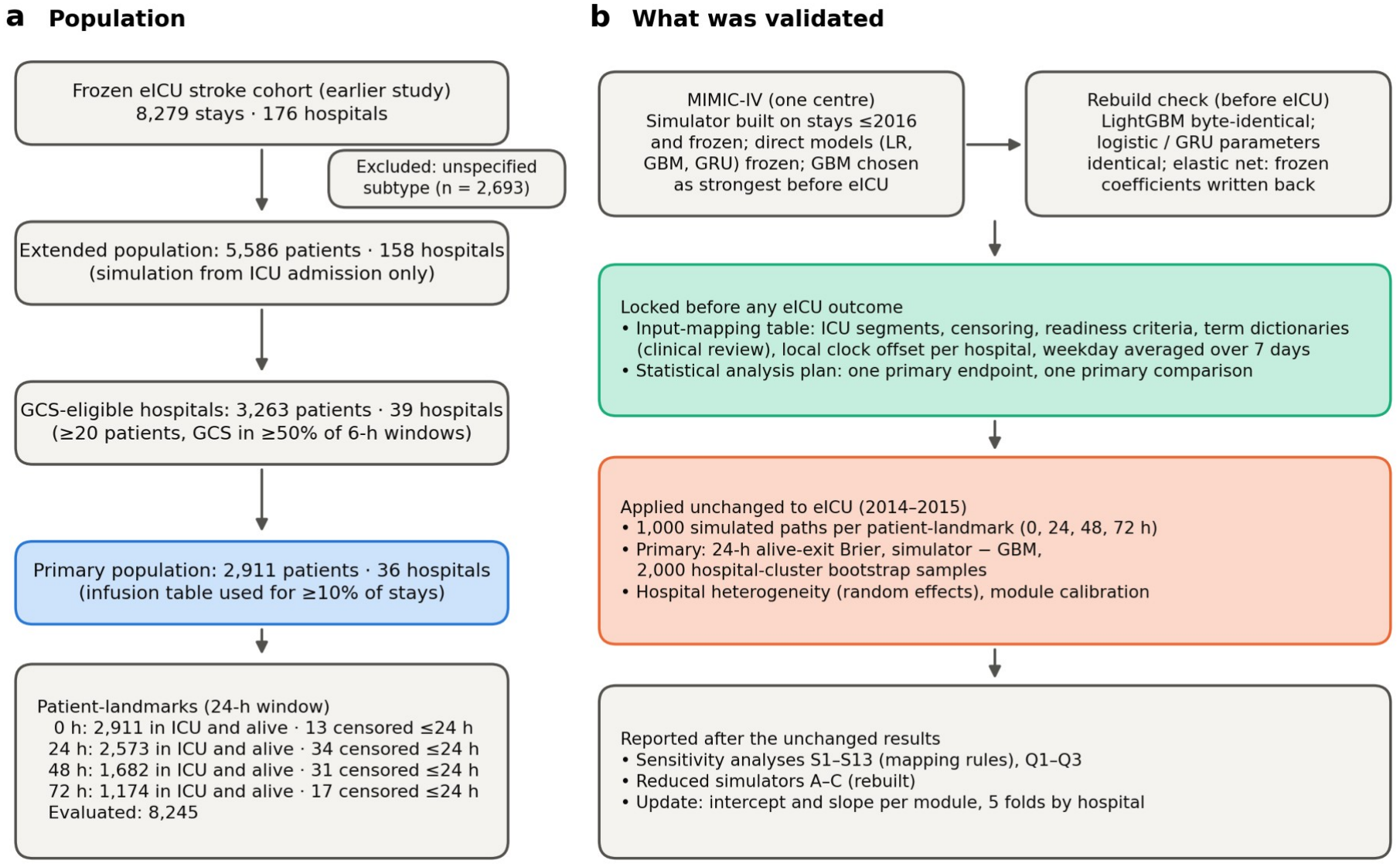
Study population and validation design. (a) Selection of the primary population (2,911 patients, 36 hospitals) from the previously established stroke cohort (8,279 stays, 176 hospitals), showing the extended population (5,586 patients, 158 hospitals), GCS-eligible hospitals (3,263 patients, 39 hospitals), patient-landmarks, and censoring. (b) External validation of the frozen simulator and direct prediction models using locked input-mapping rules, without parameter changes. *Alt text:* A population flow diagram tracing 8,279 ICU stays to 2,911 patients across 36 hospitals, alongside a diagram showing frozen MIMIC-IV models applied to eICU through locked input mappings.

Because the transfer-readiness criteria rely on GCS assessments and infusion records, we selected hospitals based on data completeness before examining outcomes. Eligible hospitals had at least 20 patients, GCS documentation in at least 50% of 6-hour windows (39 hospitals), and infusion-table records for at least 10% of stays. The primary population comprised 2,911 patients from 36 hospitals (Table 1).

**Table 1.** Characteristics of the primary population, the 39 GCS-eligible hospitals and the extended population. Region was missing for 80, 80 and 242 patients, respectively. The extended population includes all patients with a specified stroke subtype; it was used only for simulation from ICU admission.

| **Characteristic** | **Primary population** | **GCS-eligible hospitals** | **Extended population** |
|---|---|---|---|
| Hospitals, n | 36 | 39 | 158 |
| Patients, n | 2,911 | 3,263 | 5,586 |
| Patients per hospital, median (IQR) [range] | 52 (21–110) [10–309] | 53 (22–114) [10–309] | 9 (3–43) [1–309] |
| Age, years, median (IQR) | 69 (57–79) | 68 (56–79) | 68 (57–79) |
| Female, n (%) | 1,400 (48.1) | 1,561 (47.8) | 2,698 (48.3) |
| Stroke subtype, n (%) |  |  |  |
| Ischaemic stroke | 1,685 (57.9) | 1,835 (56.2) | 3,198 (57.3) |
| Intracerebral haemorrhage | 943 (32.4) | 1,114 (34.1) | 1,840 (32.9) |
| Subarachnoid haemorrhage | 283 (9.7) | 314 (9.6) | 548 (9.8) |
| Reperfusion therapy (ischaemic stroke), n (%) | 507 (30.1) | 541 (29.5) | 935 (29.2) |
| Source of ICU admission, n (%) |  |  |  |
| Emergency department | 1,978 (67.9) | 2,269 (69.5) | 3,672 (65.7) |
| **Characteristic** | **Primary population** | **GCS-eligible hospitals** | **Extended population** |
| Direct admission / other | 531 (18.2) | 556 (17.0) | 1,136 (20.3) |
| Hospital ward | 217 (7.5) | 238 (7.3) | 395 (7.1) |
| Operating room | 153 (5.3) | 167 (5.1) | 303 (5.4) |
| Another ICU | 32 (1.1) | 33 (1.0) | 80 (1.4) |
| First unit, n (%) |  |  |  |
| Neuro ICU | 1,263 (43.4) | 1,455 (44.6) | 2,152 (38.5) |
| Medical-surgical ICU | 1,009 (34.7) | 1,112 (34.1) | 2,255 (40.4) |
| Surgical ICU | 241 (8.3) | 264 (8.1) | 424 (7.6) |
| Medical ICU | 240 (8.2) | 260 (8.0) | 321 (5.7) |
| Cardiac or cardiothoracic ICU | 158 (5.4) | 172 (5.3) | 434 (7.8) |
| Teaching hospital, n (%) | 1,383 (47.5) | 1,626 (49.8) | 2,140 (38.3) |
| US region, n (%) |  |  |  |
| Midwest | 1,117 (38.4) | 1,117 (34.2) | 1,906 (34.1) |
| South | 886 (30.4) | 1,238 (37.9) | 1,786 (32.0) |
| Northeast | 493 (16.9) | 493 (15.1) | 529 (9.5) |
| West | 335 (11.5) | 335 (10.3) | 1,123 (20.1) |
| ICU stay, hours, median (IQR) | 57 (34–121) | 58 (34–123) | 55 (33–119) |
| Died in the ICU, n (%) | 248 (8.5) | 296 (9.1) | 483 (8.6) |
| Left the ICU alive, n (%) | 2,484 (85.3) | 2,745 (84.1) | 4,647 (83.2) |
| Censored, n (%) |  |  |  |
| Step-down discharge without linked stay | 172 (5.9) | 184 (5.6) | 396 (7.1) |
| Other-ICU discharge without linked stay | 7 (0.2) | 38 (1.2) | 60 (1.1) |
| Truncated at 720 hours, n (%) | 17 (0.6) | 18 (0.6) | 37 (0.7) |

An extended population of 5,586 patients from 158 hospitals was used only for simulations beginning at ICU admission. Each stay began with the first ICU unit admission, included subsequent ICU unit stays separated by no more than 60 minutes, and was followed for up to 30 days. Transfers to step-down units or other ICUs without linked subsequent records were treated as censored.

### Locked documents

Before examining any eICU outcomes, we locked the input-mapping table and statistical analysis plan. Newly mapped eICU terms underwent clinical review. Subsequent changes were limited to coding corrections, with each correction and its impact documented. We followed the TRIPOD+AI,[10] STRESS[11] and RECORD[12] reporting guidelines.

### The frozen simulator and comparators

We externally validated the frozen simulator using the pre-specified input-mapping rules (Supplementary Tables S1–S2). The simulator follows patients hourly, modelling clinical condition, ICU death, destination and fulfilment of transfer-readiness criteria. Clinical condition is represented by four states from a frozen hidden Markov model,[13] updated every 6 hours. Destination includes remaining in the ICU, transferring to another unit type or leaving the ICU. The criteria require 6 consecutive hours without respiratory support, continuous vasopressors or intravenous antihypertensives, new neurological deterioration, continuous sedation, seizures or critical metabolic abnormalities, and at least 24 hours since reperfusion therapy. Fulfilment is determined at the end of the 6-hour period.

Before applying the models to eICU, we reconstructed them using the original development code and random seeds and verified them against the frozen files. Two elastic-net modules differed by up to 1.3 × 10⁻³ (unseeded solver); their frozen coefficients were written back into the rebuilt modules (Supplementary Report S6). Because eICU timestamps appeared to follow Coordinated Universal Time, we estimated hospital-specific local offsets from laboratory sampling patterns. As weekday information was unavailable, each simulated trajectory was assigned a random starting weekday. GCS assessments absent for more than 6 hours were treated as not meeting the neurological criterion. Comparators included frozen logistic regression, gradient boosting (GBM)[14] and gated recurrent unit models.[15] GBM had been selected as the best-performing direct model before accessing eICU data.

### Outcomes and analysis

At ICU admission and 24, 48 and 72 hours (landmarks), the simulator generated 1,000 trajectories for each patient still in the ICU. The sole primary measure was the Brier score for predicting live ICU exit within the following 24 hours, pooled across landmarks. Patient-landmarks censored within that period were excluded. The primary comparison was the Brier score difference between simulator and GBM, with 95% confidence intervals estimated from 2,000 hospital-level bootstrap samples. Differences were considered clear when the interval excluded zero. All three parts used the same measure and statistical approach. Leave-one-hospital-out analyses assessed the influence of individual hospitals.

To examine where prediction discrepancies arose, we compared predicted and observed ICU exit across landmarks and by recorded fulfilment of transfer-readiness criteria. We also examined the simulator’s components, including time to first fulfilment, time from fulfilment to ICU exit, and hour of exit. Secondary measures included Brier scores, calibration slopes and C statistics for 24-, 48- and 72-hour predictions, together with length-of-stay distributions. Between-hospital variation was summarised using random-effects meta-analysis and 95% prediction intervals;[1] hospitals were not ranked. Three simplified simulators were evaluated: (A) removing the readiness step; (B) excluding hour of day, weekend and unit type from the destination step; and (C) assuming readiness persisted once attained. In a separate model-updating analysis, module-specific intercepts and slopes were re-estimated using five hospital-based folds.

Pre-specified sensitivity analyses varied input-mapping rules (S1–S13, Q1–Q3; Supplementary Table S3). S13 was added after the plan was locked but before outcomes were examined. Respiratory support was frequently identified through ventilator-setting labels, many reflecting patients’ own respiratory rates. Following our earlier eICU study,[9] S13 counted these labels only for stays with documented invasive ventilation and no non-invasive ventilation record. After reviewing the results, we added a descriptive analysis of the proportion of ICU hours in which each readiness criterion was unmet, without altering the models or mapping rules.

### Part 2: input refinement and model updating

Part 2 was designed after the Part 1 results became available. Its analysis plan underwent clinical review and was locked before implementation.

We revised two input definitions. For respiratory support, invasive ventilation began only when supported by a definite invasive record: an invasive treatment entry, endotracheal tube, tracheostomy, or device documented as invasive. Ventilator-setting labels could extend this period only within 24 hours of the most recent support record, provided no non-invasive ventilation was recorded in between. Patient respiratory rate alone did not extend the period, and these labels were excluded from stays with any non-invasive ventilation. For GCS, records containing only the total score were also accepted as assessments, and the assessment window was extended from 6 to 8 hours. Both time windows were exploratory modelling choices rather than clinically validated thresholds. The original plan specified a 12-hour respiratory window. An outcome-blind review found a median interval of 20.9 hours between ventilator-setting labels and the nearest definite record. The window was therefore extended to 24 hours in plan version 1.1, retaining the 12-hour rule for sensitivity analysis.

We evaluated successive model configurations: U1a, revised respiratory mapping alone; U1, both revised mappings without changing simulator parameters; U2, U1 with the two readiness-transition modules re-estimated; and U3, U2 with the destination module re-estimated and the remaining modules recalibrated. Re-estimation used the original development algorithms and settings in five hospital-based folds, evaluated only in held-out hospitals. Modules were not updated when their rarest outcome had fewer than 50 events in a fold. GBM was evaluated using the U1 inputs (GBM-U1) and refitted in the same folds (GBM-local). The primary comparison was U3 versus GBM-local; the key secondary comparison was U1 versus the original simulator. Differences between successive configurations were not attributed to individual changes. Sensitivity analyses examined the 12-hour respiratory window (U1a-12h) and a 12-hour GCS window (U1-GCS12).

### Part 3: learning curves with expanded training data

Part 3 was designed after Parts 1 and 2. Before training, an outcome-blind review examined clock offsets, the remaining transfer-readiness inputs, unit types and admission sources, identifying no additional mapping errors. With clinical reviewer approval, Part 3 adopted the revised input definitions from Part 2 (U1), and the analysis plan was locked.

Using the same five hospital-based folds, we re-estimated all simulator modules except the frozen condition states, alongside GBM, at each training point using the original development algorithms and settings. The training points were:

- **R0:** Development data, retrained using the same procedure, serving as the reference for all Part 3 comparisons.
- **Group 1:** 25% and 50% of development patients.
- **Group 2a:** Development data plus 25%, 50%, 75% or 100% of eICU training hospitals in each fold, added as complete hospitals in a fixed random order.
- **Group 2b:** Development data plus 25%, 50% or 75% of patients sampled within each eICU training hospital.
- **Group 3:** eICU training hospitals alone, with R0 parameters retained for modules with insufficient events, as described below.

When the rarest outcome for a module had fewer than 50 events, its parameters were carried forward from the preceding training point within that group, or from R0. Each eICU training stay was assigned a random starting weekday.

Two primary comparisons were evaluated separately: the simulator trained on all available data (group 2a, 100%) versus R0, and the same simulator versus GBM trained on identical data. The key secondary measure compared their improvements: Δ = (simulator, all − simulator, R0) − (GBM, all − GBM, R0), with all four Brier scores recalculated in each bootstrap sample. A positive Δ indicates greater improvement for GBM. Learning curves were examined descriptively. At the 100% training point, sensitivity analyses excluded the hospital lacking usable GCS records (S-a) and shifted clock offsets by 1 hour for eight hospitals (S-b).

### Software

Analyses were conducted in Python 3.9.6 using pandas, scikit-learn 1.6.1,[16] LightGBM 4.6.0 and PyTorch 2.8.0. The use of artificial intelligence tools is detailed in the Acknowledgements.

## RESULTS

### Population

The 2,911 patients had a median age of 69 years, and 48.1% were women. Ischaemic stroke accounted for 57.9% of cases, intracerebral haemorrhage for 32.4% and subarachnoid haemorrhage for 9.7% (Table 1). Median ICU length of stay was 57 hours; 8.5% died in the ICU and 85.3% left alive. Of 8,340 patient-landmarks, only 95 (1.1%) were censored within 24 hours.

### Part 1: independent external validation

#### Overall performance

Across 8,245 patient-landmarks, Brier scores were 0.1591 for the simulator and 0.1587 for GBM, a difference of +0.0003 (95% CI −0.0030 to 0.0036). Excluding hospitals one at a time gave differences from −0.0005 to +0.0009. As in the development cohort, GBM discriminated better (24-hour C statistic 0.690 vs 0.671). At longer horizons, however, the simulator was better calibrated, with slopes of 0.85 and 1.05 at 48 and 72 hours against 0.61 and 0.67 for GBM (Table 2).

**Table 2.** Performance of the frozen simulator and direct models in the primary population. Primary comparison, simulator A − GBM: +0.0003 (95% CI −0.0030 to 0.0036; 2,000 hospital-cluster bootstrap samples). Landmark-specific differences: admission +0.0031 (0.0009 to 0.0053); 48 h −0.0039 (−0.0083 to −0.0003); 72 h −0.0059 (−0.0107 to −0.0009). All models were developed in MIMIC-IV and frozen; GBM was chosen as the strongest direct model before any eICU data were used. Direct models predict only to 72 hours. Observed proportion of 24-hour alive exit: 0.214. Patient-landmarks at 48 and 72 hours: 8,151 and 8,080.

|  | **Simulator A** | **Simulator B (all L1)** | **LR** | **GBM** | **GRU** |
|---|---|---|---|---|---|
| **Primary: 24-h alive-exit Brier** (8,245 patient-landmarks) | **0.1591** | 0.1576 | 0.1618 | **0.1587** | 0.1598 |
| Admission landmark (n=2,898) | 0.0922 | 0.0919 | 0.1005 | 0.0891 | 0.0932 |
| 24-h landmark (n=2,539) | 0.2197 | 0.2173 | 0.2160 | 0.2169 | 0.2148 |
| 48-h landmark (n=1,651) | 0.1901 | 0.1877 | 0.1939 | 0.1940 | 0.1940 |
| 72-h landmark (n=1,157) | 0.1491 | 0.1480 | 0.1504 | 0.1550 | 0.1571 |
| 24-h alive-exit C statistic | 0.671 | 0.680 | 0.658 | 0.690 | 0.674 |
| 24-h alive-exit calibration slope | 0.72 | 0.81 | 0.57 | 0.58 | 0.56 |
| 24-h alive exit, predicted − observed | −0.048 | −0.041 | −0.034 | −0.050 | −0.020 |
| 48-h alive-exit Brier | 0.228 | 0.224 | 0.232 | 0.230 | 0.228 |
| 48-h calibration slope | 0.85 | 0.96 | 0.59 | 0.61 | 0.62 |
| 72-h alive-exit Brier | 0.225 | 0.222 | 0.234 | 0.231 | 0.226 |
| 72-h calibration slope | 1.05 | 1.14 | 0.62 | 0.67 | 0.71 |
| 24-h ICU-death C statistic | 0.789 | 0.787 | 0.788 | 0.814 | 0.790 |
| 72-h ICU-death Brier | 0.0418 | 0.0419 | 0.0414 | 0.0429 | 0.0417 |
| LOS Wasserstein, full stay (h) | 10.4 | 12.4 | — | — | — |
| LOS Wasserstein, to 72 h (h) | 2.58 | 2.47 | 3.57 | 1.85 | — |

#### Predicted and observed ICU exit

All models underestimated live ICU exits. Overall, 21.4% of patient-landmarks were followed by live ICU exit within 24 hours; the simulator predicted 16.6% and GBM 16.4% (Figure 2). The shortfall lay mainly among patients whose criteria had not yet been confirmed in the records: 17.8% observed, against 12.5% (simulator) and 11.9% (GBM).

**Figure 2.**
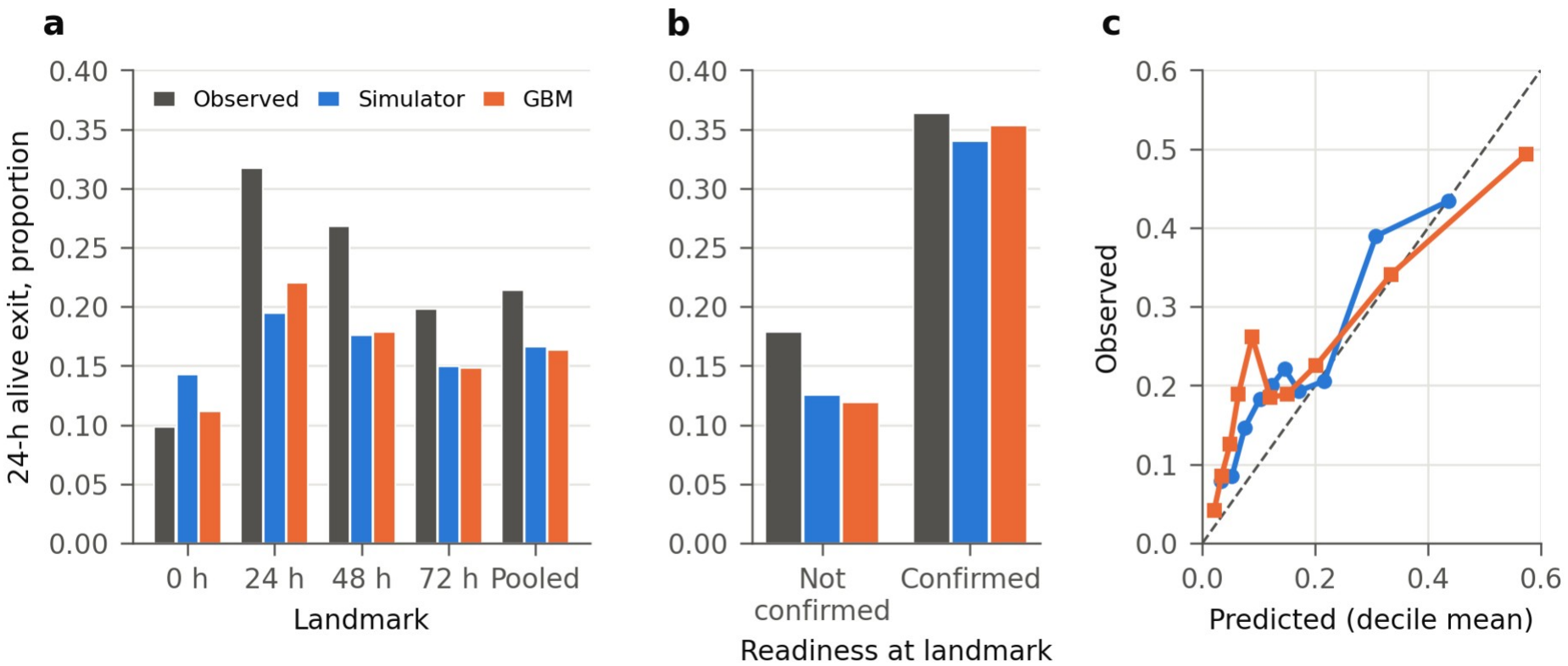
Underprediction of live ICU exit by both models. (a) Observed and predicted proportions of live ICU exit within 24 hours at each landmark for the simulator and GBM. (b) The same proportions stratified by whether transfer-readiness criteria had been fulfilled according to the records. (c) Calibration across deciles of predicted risk. *Alt text:* Bar charts and calibration plots showing that both models underestimate live ICU exits, particularly when record-derived transfer-readiness criteria have not yet been fulfilled.

In the simulator, patients met the readiness criteria much earlier than the eICU records indicated (Figure 4a): 48% by 24 hours, against 25% in the records, and 77% by 72 hours, against 44%. Per hour, the simulator entered the criteria more often than the records (0.033 vs 0.023) and left them less often (0.035 vs 0.064). Once the criteria were met, the simulator came close to the records: median time from confirmation to live exit was 44 hours, against 41 hours (Figure 4b). The timing of exit was less accurately reproduced: 48.4% of simulated exits occurred between 19:00 and 07:00, against 26.5% observed (Figure 4c).

#### Readiness criteria in the records (post hoc)

Two criteria were unmet substantially more often in eICU records than in the development data (Table 3). Respiratory support was flagged in 55.6% of ICU hours, against 45.7% in MIMIC-IV through 2016. GCS assessments were absent for more than 6 hours in 15.7% of hours, versus 4.5%. All six criteria were met in 24.6% of eICU hours, against 37.0%. Across 28 hospitals with at least 20 patients, the proportion of hours flagged for respiratory support ranged from 21.1% to 99.9%. Among patient-landmarks with respiratory support flagged and criteria not yet confirmed, 16.7% left the ICU alive within 24 hours; the simulator predicted 9.4% and GBM 5.0%.

**Table 3.** Share of ICU hours in which each readiness criterion was not met (post hoc). Values are percentages of ICU hours. A criterion may be unmet together with others. S13 counted ventilator-setting labels only in stays with definite invasive ventilation and no non-invasive record. Not pre-specified; added after the results were seen; no model or rule was changed.

| **Criterion not met** | **eICU, primary coding** | **eICU, S13 coding** | **MIMIC-IV ≤2016 (development)** | **MIMIC-IV 2017–2019** |
|---|---|---|---|---|
| Respiratory support | 55.6 | 33.6 | 45.7 | 27.7 |
| Neurological (any) | 33.8 | 33.8 | 27.1 | 22.1 |
| GCS not recorded for >6 h | 15.7 | 15.7 | 4.5 | 4.5 |
| Continuous sedation | 19.9 | 19.9 | 18.3 | 14.9 |
| Confirmed GCS decline | 3.5 | 3.5 | 5.5 | 3.7 |
| Metabolic abnormality or treatment | 18.3 | 18.3 | 13.4 | 11.8 |
| IV antihypertensive infusion | 9.0 | 9.0 | 7.3 | 5.0 |
| Vasopressor infusion | 7.4 | 7.4 | 10.8 | 7.8 |
| Within 24 h of reperfusion | 3.8 | 3.8 | 3.1 | 3.2 |
| **All six criteria met** | **24.6** | **36.4** | **37.0** | **55.4** |
| ICU hours, n | 316,566 | 316,566 | 377,014 | 240,495 |

Under the stricter S13 rule, respiratory support was flagged in 33.6% of hours and all six criteria were met in 36.4%, close to the development data. Both models improved, GBM more: Brier 0.1502 for the simulator and 0.1430 for GBM (+0.0072, 95% CI 0.0042 to 0.0109).

#### Model structure and variation between hospitals

Unlike at the development centre, no simplified simulator was less accurate than the full model (Table 4). The version in which readiness, once attained, could not be lost (C) performed better, with a full-minus-simplified Brier difference of +0.0020 (95% CI 0.0005 to 0.0039).

**Table 4.** Sensitivity analyses, simplified simulators and recalibration. Differences are simulator A minus comparator in 24-hour alive-exit Brier score; positive values mean simulator A is worse. CIs from 2,000 hospital-cluster bootstrap samples. At the development centre, each simplified simulator was worse than the full simulator (simplified minus full +0.0018, +0.0047 and +0.0023, all CIs excluding zero).[5] Full results in Supplementary Table S3.

| **Analysis** | **Simulator A** | **Comparator** | **Difference (95% CI)** | **Conclusion** |
|---|---|---|---|---|
| ***Simulator A vs GBM*** |  |  |  |  |
| Primary analysis | 0.1591 | 0.1587 | +0.0003 (−0.0030 to 0.0036) | No clear difference |
| S1 Step-down discharge counted as exit | 0.1690 | 0.1689 | +0.0001 (−0.0039 to 0.0038) | No clear difference |
| S2 Clock offset +1 h / −1 h | 0.1588 / 0.1592 | 0.1589 / 0.1591 | −0.0001 / +0.0001 | No clear difference |
| S3 All weekdays / all weekends | 0.1591 / 0.1592 | 0.1587 / 0.1589 | +0.0004 / +0.0003 | No clear difference |
| S7 39 GCS-eligible hospitals (3,244 patients) | 0.1556 | 0.1550 | +0.0006 (−0.0029 to 0.0038) | No clear difference |
| S4–S6, S8–S12 Other mapping rules | 0.1587–0.1593 | 0.1584–0.1591 | +0.0002 to +0.0005 | No clear difference (all) |
| **S13 Stricter respiratory-support coding** | **0.1502** | **0.1430** | **+0.0072 (+0.0042 to +0.0109)** | **GBM better** |
| Q2 Inverse probability of censoring weighting | 0.1594 | 0.1591 | +0.0003 (−0.0030 to 0.0036) | No clear difference |
| Q3 First unit neuro ICU (1,256 patients, 9 hospitals) | 0.1452 | 0.1466 | −0.0014 (−0.0056 to 0.0041) | No clear difference |
| ***Full simulator A vs simplified simulator*** |  |  |  |  |
| (A) No readiness step | 0.1591 | 0.1563 | +0.0028 (−0.0023 to 0.0094) | No clear difference |
| (B) No hour, weekend or unit in destination | 0.1591 | 0.1593 | −0.0003 (−0.0009 to 0.0004) | No clear difference |
| (C) Readiness never lost once confirmed | 0.1591 | 0.1571 | +0.0020 (+0.0005 to +0.0039) | Simplified better |
| ***Update (recalibration, 5 folds by hospital)*** |  |  |  |  |
| Updated simulator A vs GBM | 0.1586 | 0.1587 | −0.0001 (−0.0054 to 0.0044) | No clear difference |
| Updated vs original simulator A | 0.1586 | 0.1591 | −0.0004 (−0.0031 to 0.0016) | No clear difference |

Recalibration narrowed the underprediction of 24-hour live ICU exits from −0.048 to −0.026, but did not clearly improve the Brier score (updated minus original −0.0004, 95% CI −0.0031 to 0.0016). For two condition-state transitions, slopes of 23–92 in every fold showed that the frozen predictions barely separated patients in eICU.

Calibration varied more across hospitals than the two models differed overall (Figure 3). The 95% prediction interval was −0.023 to 0.018 for the hospital-level simulator-minus-GBM Brier difference and 0.28 to 1.38 for the simulator’s calibration slope (pooled 0.83). The primary finding was unchanged in 16 of 17 sensitivity analyses; S13 was the exception (Table 4; Supplementary Table S3).

**Figure 3.**
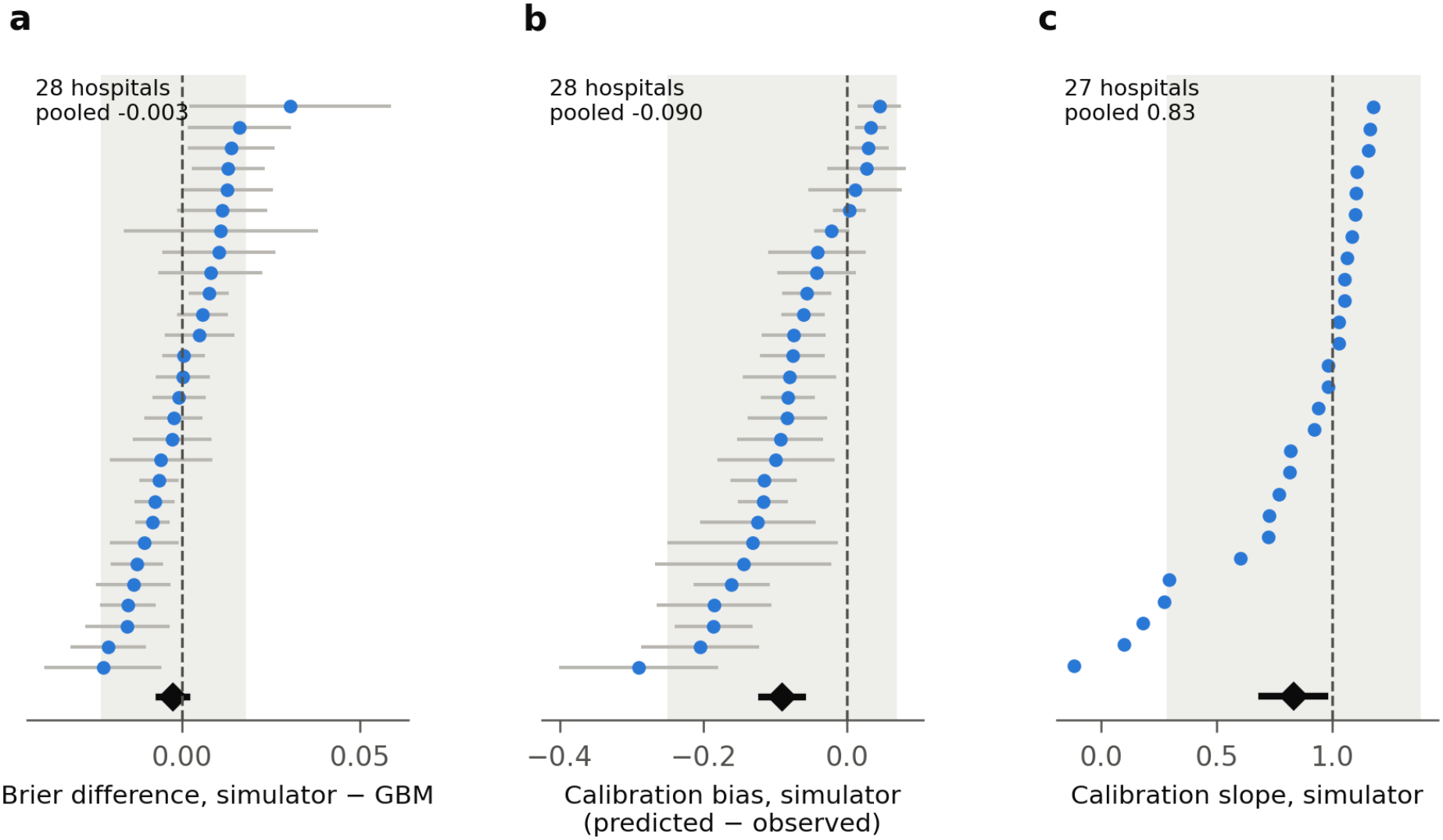
Between-hospital variation in predictive performance. (a) Hospital-level differences in the 24-hour live ICU exit Brier score (simulator minus GBM), with 95% confidence intervals. (b) Simulator calibration bias (mean predicted minus observed proportion), with 95% confidence intervals. (c) Simulator calibration slopes. Diamonds and black bars indicate pooled random-effects estimates and their 95% confidence intervals; shaded bands represent 95% prediction intervals. Eight hospitals with fewer than 20 patients, and hospitals with insufficient events for panel (c), contributed to pooled estimates but are not displayed individually. Hospitals are anonymised and ordered by estimate for readability, not ranked. *Alt text:* Three forest plots showing substantial between-hospital variation, with a pooled Brier score difference near zero, a pooled calibration bias of −0.090, and a pooled calibration slope of 0.83.

**Figure 4.**
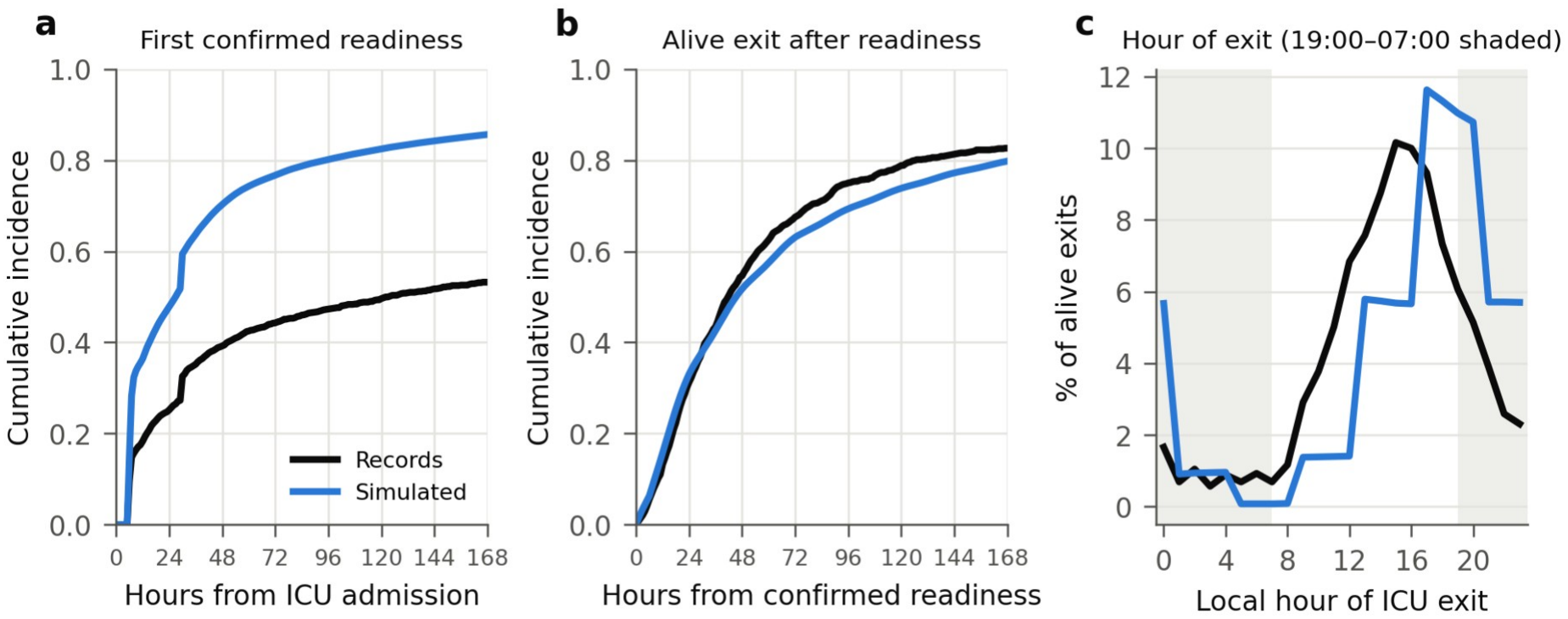
Simulated and record-derived ICU trajectories. (a) Cumulative incidence of first fulfilment of transfer-readiness criteria from ICU admission, comparing simulations with estimates derived from records and treating death as a competing event. (b) Cumulative incidence of live ICU exit after fulfilment of the criteria, comparing simulated and recorded trajectories. (c) Distribution of ICU exit by hour of day in simulations and records. *Alt text:* Three panels showing earlier predicted fulfilment of transfer-readiness criteria than indicated by records, similar intervals from fulfilment to ICU exit, and a greater proportion of simulated exits occurring at night.

### Part 2: performance after input refinement

With the revised input definitions, respiratory support was flagged in 29.8% of ICU hours (22.4% under the 12-hour rule), GCS assessments were missing in 11.0%, and all six criteria were met in 40.9%, against 24.6% under the Part 1 rules and 37.0% in the development data.

In the key secondary comparison, revising the inputs alone, without changing simulator parameters, lowered the Brier score from 0.1591 to 0.1486, a difference of −0.0105 (95% CI −0.0182 to −0.0047) (Table 5). The gap between mean predicted and observed 24-hour live exit narrowed from −0.048 to −0.009. The calibration slope increased from 0.72 to 0.96, and the C statistic from 0.671 to 0.730.

**Table 5.** Part 2: correction of two readiness inputs and re-estimation in held-out hospitals. 24-h measures over the same 8,245 patient-landmarks as Part 1; CIs from 2,000 hospital-cluster bootstrap samples. Re-estimated models were evaluated only in hospitals held out from their fold. Predicted − observed: mean predicted minus observed proportion leaving alive within 24 hours (observed 0.214). First readiness: cumulative incidence from ICU admission with death as a competing event; record-derived values, which are not clinically confirmed readiness, are computed under each model’s own inputs (U2 and U3 use the U1 inputs). Differences between consecutive candidates are not interpreted as the effect of each step. Part 2 was designed after the Part 1 results were seen and run according to a plan locked thereafter; it is not an independent external validation.

| **Model** | **Inputs** | **Parameters** | **24-h Brier** | **Calibration slope** | **C statistic** | **Predicted − observed** | **First readiness by 72 h, simulated / observed (%)** |
|---|---|---|---|---|---|---|---|
| Simulator A (Part 1) | Part 1 | Frozen | 0.1591 | 0.72 | 0.671 | −0.048 | 77 / 44 |
| U1a | Respiratory corrected | Frozen | 0.1505 | 0.91 | 0.718 | −0.017 | 77.9 / 64.2 |
| U1 | Respiratory and GCS corrected | Frozen | 0.1486 | 0.96 | 0.730 | −0.009 | 78.1 / 71.6 |
| U2 | As U1 | Readiness transitions re-estimated | 0.1479 | 0.96 | 0.732 | −0.016 | 75.3 / 71.6 |
| U3 | As U1 | U2 + destination re-estimated, others recalibrated | 0.1467 | 1.08 | 0.743 | −0.006 | 79.4 / 71.6 |
| **Model** | **Inputs** | **Parameters** | **24-h Brier** | **Calibration slope** | **C statistic** | **Predicted − observed** | **First readiness by 72 h, simulated / observed (%)** |
| GBM (Part 1) | Part 1 | Frozen | 0.1587 | 0.58 | 0.690 | −0.050 | — |
| GBM-U1 | As U1 | Frozen | 0.1424 | 0.87 | 0.763 | +0.008 | — |
| GBM-local | As U1 | Re-estimated | 0.1376 | 0.92 | 0.778 | +0.006 | — |
| **Comparison** | **Difference (95% CI)** | **Conclusion** |  |  |  |  |  |
| **Primary: U3 − GBM-local** | **+0.0091 (+0.0062 to +0.0127)** | **GBM-local better** |  |  |  |  |  |
| **Key secondary: U1 − simulator A** | **−0.0105 (−0.0182 to −0.0047)** | **U1 better** |  |  |  |  |  |
| U1a − simulator A | −0.0086 (−0.0152 to −0.0035) | U1a better |  |  |  |  |  |
| U1 − U1a | −0.0019 (−0.0033 to −0.0009) | U1 better |  |  |  |  |  |
| U2 − U1 | −0.0007 (−0.0011 to −0.0002) | U2 better |  |  |  |  |  |
| U3 − U2 | −0.0013 (−0.0048 to +0.0018) | No clear difference |  |  |  |  |  |
| U3 − simulator A | −0.0124 (−0.0231 to −0.0048) | U3 better |  |  |  |  |  |
| GBM-U1 − GBM | −0.0163 (−0.0273 to −0.0077) | GBM-U1 better |  |  |  |  |  |
| GBM-local − GBM | −0.0211 (−0.0346 to −0.0111) | GBM-local better |  |  |  |  |  |
| U1 − GBM-U1 | +0.0062 (+0.0029 to +0.0100) | GBM-U1 better |  |  |  |  |  |
| Sensitivity: U1a-12h − U1a | +0.0003 (+0.0000 to +0.0007) | U1a better (very small) |  |  |  |  |  |
| Sensitivity: U1-GCS12 − U1 | −0.0004 (−0.0010 to +0.0001) | No clear difference |  |  |  |  |  |

GBM improved even more with the revised inputs. Its Brier score was 0.1424 with the U1 definitions (−0.0163 against the original GBM) and 0.1376 after local re-estimation. In the primary comparison, U3 (0.1467) remained less accurate than GBM-local (+0.0091, 95% CI 0.0062 to 0.0127). U3 calibration slopes were 1.08, 1.09 and 1.23 at 24, 48 and 72 hours, indicating that its predictions spread patients too little. Under the revised rules, 72% of patients met the record-derived criteria by 72 hours, compared with 44% under the Part 1 rules. The simulator predicted 78% with U1 and 75% after re-estimating readiness transitions (U2). Simulated night-time exits were 48.4% for U1 and 32.0% for U3, against 26.5% observed. Both sensitivity analyses agreed (Table 5).

### Part 3: performance with expanded training data

Retraining on the development data reproduced the Part 2 baseline: R0 matched the frozen simulator with U1 inputs (0.1486), and retrained GBM matched GBM-U1 (0.1424). Of 583 module fits, six retained earlier parameters because of insufficient events, as anticipated before training: five in group 1 (25%) and one in a fold of group 3, whose models were therefore trained mainly, not only, on eICU data.

Adding all eICU training hospitals (on average 2,329 patients from 29 hospitals per fold) to the 3,131 development patients improved the simulator: the Brier score fell from 0.1486 to 0.1456, a difference of −0.0029 (95% CI −0.0045 to −0.0017) (Table 6, Figure 5). Most of the improvement came with the first half of the hospitals: 0.1473 at 25%, 0.1461 at 50%, 0.1455 at 75% and 0.1456 at 100%. GBM improved more, from 0.1424 to 0.1373, and was still improving at 100%. It remained more accurate than the simulator trained on identical data (+0.0084, 95% CI 0.0053 to 0.0121). The difference in gains also favoured GBM (Δ +0.0022, 95% CI 0.0012 to 0.0031). The simulator’s C statistic increased from 0.730 to 0.744 and its calibration slope from 0.96 to 1.13; GBM’s slope rose from 0.87 to 1.00.

**Figure 5.**
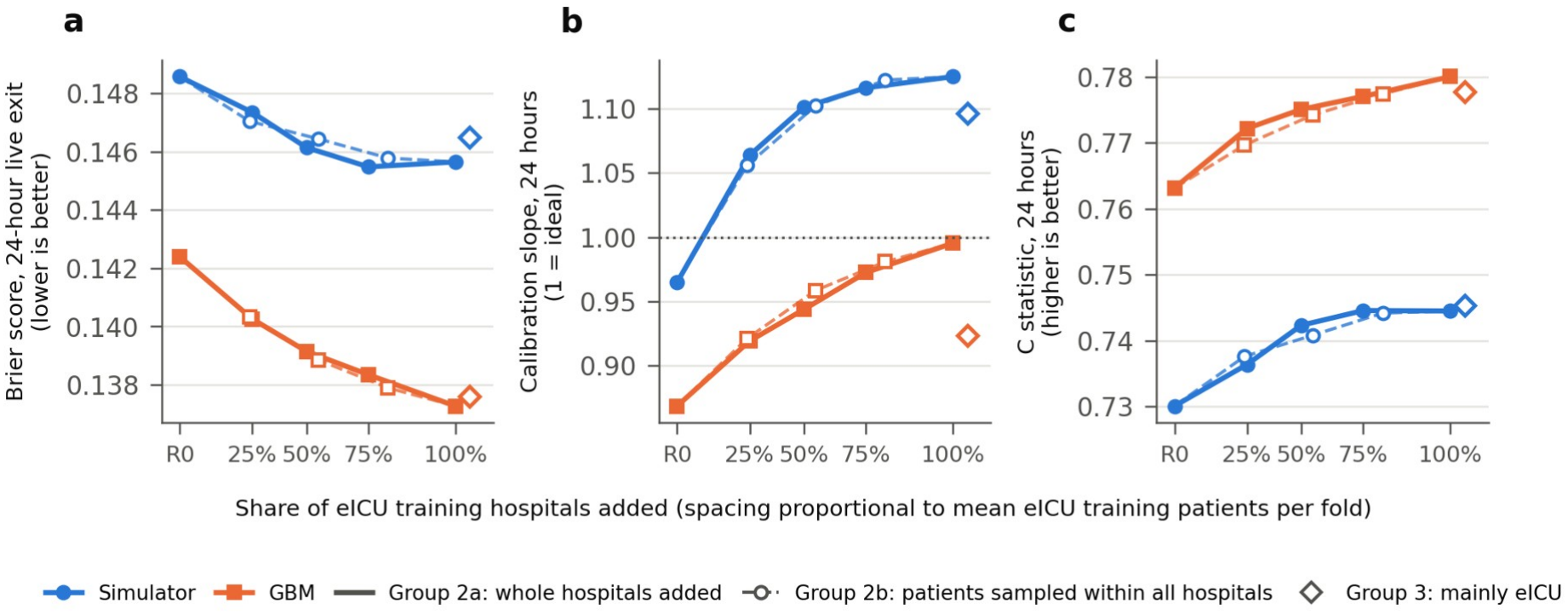
Learning curves with expanded training data (Part 3). (a) Brier score for 24-hour live ICU exit, (b) calibration slope and (c) C statistic of the simulator (blue) and GBM (orange) by training configuration. Solid lines: development data alone (R0) plus 25%, 50%, 75% or 100% of eICU training hospitals, added as complete hospitals (group 2a). Dashed lines with open markers: the same patient fractions sampled across all eICU training hospitals (group 2b); at 100% this is the same training set as group 2a. Open diamonds: predominantly eICU training data (group 3); in one fold, one module retained its R0 parameters. Horizontal spacing is proportional to the mean number of eICU training patients per fold. All configurations were evaluated only in held-out hospitals. The curves are descriptive and shown without confidence intervals; group 1 and the sensitivity analyses are reported in Table 6. *Alt text:* Learning curves showing modest improvement and an early plateau in the simulator’s Brier score, while GBM continues to improve as more eICU hospitals are added and maintains lower Brier scores throughout.

**Table 6.** Part 3: learning curve under data expansion (group 2a) and pre-specified comparisons. 24-h alive-exit Brier over the same 8,245 patient-landmarks as Parts 1 and 2 (8,155 in S-a); CIs from 2,000 hospital-cluster bootstrap samples, paired across models. All training points share the 3,131 development patients except group 3. Re-estimated models were evaluated only in hospitals held out from their fold. Δ = (simulator, all − simulator, R0) − (GBM, all − GBM, R0); Δ > 0 means GBM gained more. In S-b the reference is R0 evaluated with the same shifted clock. Group 2b and group 1 Brier scores, 48- and 72-hour results and path measures are in Supplementary Table S18. Part 3 was designed after the results of Parts 1 and 2 were seen and run according to a plan locked thereafter; it is not an independent external validation. ᵃ eICU training hospitals only, except that in one fold one module (P1b) had fewer than 50 events and kept the R0 parameters.

| **Training point** | **eICU training patients, mean per fold** | **eICU hospitals, mean** | **Simulator Brier** | **GBM Brier** | **Simulator slope / C** | **GBM slope / C** |
|---|---|---|---|---|---|---|
| R0 (development data, retrained) | 0 | 0 | 0.1486 | 0.1424 | 0.96 / 0.730 | 0.87 / 0.763 |
| + 25% of eICU hospitals | 613 | 7.8 | 0.1473 | 0.1403 | 1.06 / 0.736 | 0.92 / 0.772 |
| + 50% | 1,071 | 14.8 | 0.1461 | 0.1391 | 1.10 / 0.742 | 0.94 / 0.775 |
| + 75% | 1,594 | 21.8 | 0.1455 | 0.1383 | 1.12 / 0.745 | 0.97 / 0.777 |
| + 100% | 2,329 | 28.8 | 0.1456 | 0.1373 | 1.13 / 0.744 | 1.00 / 0.780 |
| Mainly eICU (group 3)<sup>a</sup> | 2,329 | 28.8 | 0.1465 | 0.1376 | 1.10 / 0.745 | 0.92 / 0.778 |
| **Comparison** | **Difference (95% CI)** | **Conclusion** |  |  |  |  |
| **Primary 1: simulator, all data − simulator R0** | **−0.0029 (−0.0045 to −0.0017)** | **All data better** |  |  |  |  |
| **Primary 2: simulator, all data − GBM, all data** | **+0.0084 (+0.0053 to +0.0121)** | **GBM better** |  |  |  |  |
| **Key secondary: Δ, difference in gains** | **+0.0022 (+0.0012 to +0.0031)** | **GBM gained more** |  |  |  |  |
| **Comparison** | **Difference (95% CI)** | **Conclusion** |  |  |  |  |
| Group 2a − 2b, simulator, at 25% / 50% / 75% | +0.0003 / −0.0003 / −0.0003 | No clear difference at 25% and 50%; 2a better at 75% (very small) |  |  |  |  |
| Group 2a − 2b, GBM, at 25% / 50% / 75% | −0.0001 / +0.0003 / +0.0004 | No clear difference |  |  |  |  |
| Group 3 − group 2a 100%, simulator | +0.0008 (−0.0015 to +0.0034) | No clear difference |  |  |  |  |
| Group 3 − group 2a 100%, GBM | +0.0003 (−0.0021 to +0.0031) | No clear difference |  |  |  |  |
| Group 1, simulator: 50% − 25% / 100% − 50% | +0.0002 (−0.0001 to +0.0005) / +0.0005 (+0.0001 to +0.0008) | No clear difference / 50% better (very small) |  |  |  |  |
| Group 1, GBM: 50% − 25% / 100% − 50% | −0.0032 (−0.0048 to −0.0018) / −0.0020 (−0.0028 to −0.0010) | More data better |  |  |  |  |
| Reference: R0 − frozen simulator (U1 inputs) | −0.00002 (−0.00004 to +0.00000) | Same starting point |  |  |  |  |
| S-a, without the hospital lacking usable GCS values: primary 1 / primary 2 / Δ | −0.0029 / +0.0082 / +0.0021 | As primary |  |  |  |  |
| S-b, clock offset −8 in 8 hospitals: primary 1 / primary 2 / Δ | −0.0030 / +0.0083 / +0.0019 | As primary |  |  |  |  |

24-h alive-exit Brier over the same 8,245 patient-landmarks as Parts 1 and 2 (8,155 in S-a); CIs from 2,000 hospital-cluster bootstrap samples, paired across models. All training points share the 3,131 development patients except group 3. Re-estimated models were evaluated only in hospitals held out from their fold. Δ = (simulator, all − simulator, R0) − (GBM, all − GBM, R0); Δ > 0 means GBM gained more. In S-b the reference is R0 evaluated with the same shifted clock. Group 2b and group 1 Brier scores, 48- and 72-hour results and path measures are in Supplementary Table S18. Part 3 was designed after the results of Parts 1 and 2 were seen and run according to a plan locked thereafter; it is not an independent external validation. <sup>a</sup> eICU training hospitals only, except that in one fold one module (P1b) had fewer than 50 events and kept the R0 parameters.

At corresponding training fractions, adding complete hospitals (group 2a) and sampling patients across all hospitals (group 2b) produced Brier scores differing by no more than 0.0004. Training predominantly on eICU data (group 3) showed no clear difference from combining both databases: +0.0008 (95% CI −0.0015 to 0.0034) for the simulator and +0.0003 (95% CI −0.0021 to 0.0031) for GBM. Case mix also differed: 36.5–50.8% of patients were in a neuro ICU, against 7.9–26.1%. More development data alone (group 1) left the simulator almost unchanged (0.1479, 0.1481 and 0.1486 at 25%, 50% and 100%), whereas GBM improved (0.1476, 0.1444 and 0.1424). Both sensitivity analyses agreed (Table 6).

At every training point, the simulator predicted that 78–79% of patients would meet the criteria by 72 hours, against 72% in the records. Simulated night-time exits fell from 48.4% at R0 to 41.5% with all eICU hospitals and were 31.6% with mainly eICU training, against 26.5% observed.

## DISCUSSION

In this independent external validation across 36 hospitals, the simulator showed no clear difference from the strongest direct prediction model for live ICU exit within 24 hours. None of the three simplified simulators performed worse than the full model, and one achieved a lower Brier score. Yet the approaches offer different perspectives. Direct models predict whether a patient leaves the ICU, whereas the simulator represents the pathway through distinct stages, making discrepancies within an overall prediction more visible.

These discrepancies emerged at different stages across settings. At the development centre, in later years, the simulator overpredicted ICU exit, with the discrepancy arising after patients met the transfer-readiness criteria;[5] in eICU, it underpredicted exit, with the discrepancy appearing earlier. Both patterns resulted in poor calibration, but at different points along the simulated pathway. Although the simulator offered no overall accuracy advantage, its structure helped identify where predictions diverged.

The findings also highlight the importance of clinical documentation when models are applied across hospitals. Prolonged gaps in GCS recording were more than three times as common in eICU as in the development data, while respiratory support was flagged during more than half of ICU hours. Among patients flagged for respiratory support who had not yet met the record-derived criteria, approximately one in six left the ICU alive within 24 hours, substantially more than either model predicted. The same criteria may therefore represent different clinical states across databases.

Revising the respiratory-support and GCS mappings increased the proportion of patients meeting the criteria within 72 hours, as derived from eICU records, from 44% to 72%, while the frozen simulator’s predictions changed little. Revising the inputs alone, without altering model parameters, substantially improved prediction accuracy. This suggests that the initial discrepancy may partly reflect how readiness was inferred from records, rather than solely the failure of patterns learned in the development data to generalise. However, these findings identify where discrepancies arose without establishing their causes. Neither mapping was independently validated against clinical assessments.

Respiratory support is a clear example. In our earlier eICU study, ventilator-setting labels were used to establish ventilation timing only when other records confirmed invasive ventilation;[9] the initial mapping in this study omitted that restriction and may have overidentified respiratory support. Applying a stricter rule improved both models, with a larger improvement for GBM. Because GBM uses the respiratory-support indicator directly, it may be more sensitive to its definition; we did not test this. Thus, apparently identical inputs may carry different meanings across hospitals, and can materially shift predictions even when model parameters are unchanged.

Separating the ICU pathway into stages can make prediction discrepancies easier to examine, but it also increases reliance on how those stages are defined and documented. Its usefulness therefore depends on whether the underlying criteria retain comparable meanings across settings. Here, recalibration could not restore discrimination in modules whose frozen predictions barely distinguished between patients. This does not diminish the potential value of the structure; rather, it illustrates that interpretability and predictive accuracy are distinct. In our study, the simulator helped locate discrepancies without outperforming the direct model.

Expanding the training data did not resolve all these limitations. Adding hospitals improved simulator performance, but the gains plateaued relatively early and were smaller than those achieved by GBM. Increasing development data alone brought little further improvement. Different components also responded differently: the simulated time to first meeting the criteria remained distant from the record-derived estimates, whereas the simulated timing of ICU exit moved closer to the observed pattern. Because the condition states and readiness criteria remained fixed during training, we could not determine whether these constraints limited further improvement.

Previous studies have reported declining accuracy and substantial between-hospital variation in ICU prediction models.[1–4] Our findings are consistent with this experience, while showing how a staged simulator can reveal discrepancies that aggregate performance measures leave unresolved. To our knowledge, comparable multicentre external validation of an ICU trajectory simulator has not been reported. Applying such models in new settings therefore requires attention not only to predictive accuracy, but also to whether local records and model-defined criteria describe comparable clinical states.

### Limitations

First, hospitals were selected for relatively complete GCS and infusion records, limiting generalisability to settings with less complete documentation. The eICU data (2014–2015) overlap temporally with the development data; this study therefore examines transfer across hospitals rather than across time. The neuro ICU subgroup came from only nine hospitals.

Second, discrepancies arising from the model cannot be fully distinguished from those arising from input mapping. Sensitivity analyses varied individual rules but could not establish which definitions best reflected clinical practice. The locked respiratory-support mapping omitted a restriction used in our earlier study, and S13 demonstrated that restoring it substantially changed model performance. Clinical records also provide an incomplete account of transfer decisions, as staff judgement and bed availability were unavailable. Consequently, fulfilment of record-derived criteria does not establish clinical readiness for transfer or indicate whether transfer timing was appropriate.

Third, Parts 2 and 3 were developed after reviewing earlier results and used the same hospitals. Although each followed a separately locked analysis plan, their findings require confirmation in independent data. Part 3 re-estimated all modules except the frozen condition-state model, retaining the original model types. Its learning curves remain descriptive: group 2a varied patient numbers and hospitals simultaneously, while group 3 differed in case mix and retained R0 parameters for one module in one fold. The analysis of individual readiness criteria was also post hoc.

Finally, some temporal information had to be inferred. Local clock offsets were estimated from laboratory sampling patterns and could be verified only within one hour. Because weekdays were unavailable, simulated trajectories were assigned random starting weekdays. The performance difference between the simulator and direct model was small, establishing neither superiority nor equivalence. These findings do not support assessments of individual transfer decisions or comparisons of care quality between hospitals.

## CONCLUSION

In this independent external validation across 36 US hospitals, the stroke ICU trajectory simulator showed no predictive accuracy advantage over a direct model. Its staged structure nevertheless revealed discrepancies obscured by overall performance measures: the simulator predicted substantially earlier fulfilment of transfer-readiness criteria than was derived from eICU records. Revising respiratory-support and GCS mappings improved accuracy without changing model parameters. Additional training data brought further, modest improvement, although the direct model benefited more.

Applying such models across hospitals requires attention not only to predictive performance but also to how local clinical records are interpreted and translated into model inputs. By distinguishing patient condition, fulfilment of transfer-readiness criteria and ICU exit, the simulator provides a way to examine where predictions diverge across settings.

## Supporting information

Supplementary Material 1: results and reports (S1, S3, S4, S6-S13, S15, S16, S18, S19)

Supplementary Material 2: locked documents, English translations (S2, S5, S14, S17)

## Data Availability

eICU-CRD and MIMIC-IV are available through PhysioNet to credentialed researchers who have completed the required data use agreement; the authors cannot redistribute these data. Analysis code and the locked analysis documents are available at https://github.com/ping-ai685/stroke-icu-simulator-eicu. The frozen and re-estimated models and the frozen term dictionaries contain no patient records but are derived from credentialed data; they will be shared through PhysioNet under credentialed access.

https://physionet.org/content/eicu-crd/2.0/

https://physionet.org/content/mimiciv/3.1/

## AUTHOR CONTRIBUTIONS (CRediT)

PL conceived the study, curated the data, designed the methods, wrote the analysis software, performed and validated the formal analysis, produced the visualizations, and wrote the original draft. YX contributed to the conception, methodology, and formal analysis. YZ contributed to validation. NR contributed to reviewing and editing the manuscript. YG contributed to validation and revised the manuscript critically for important clinical content in stroke and critical care. All authors reviewed and edited the manuscript, and all authors read and approved the final manuscript.

## ETHICS

This study is a secondary analysis of two de-identified databases distributed through PhysioNet under credentialed access: the eICU Collaborative Research Database (eICU-CRD) version 2.0 and MIMIC-IV version 3.1. Collection of the MIMIC-IV data and creation of that research resource were reviewed by the Institutional Review Board of Beth Israel Deaconess Medical Center, which granted a waiver of informed consent and approved the data sharing initiative. eICU-CRD is de-identified to the Safe Harbor provision of the US Health Insurance Portability and Accountability Act, certified by an independent third party (Privacert; HIPAA certification no. 1031219-2). The corresponding author completed the CITI Program course Data or Specimens Only Research and signed the PhysioNet Credentialed Health Data Use Agreement (v1.5.0) before accessing either database. As the work involved only secondary analysis of existing de-identified datasets, no additional institutional review board approval or informed consent was required.

## STUDY REGISTRATION

This study was not registered. The input-mapping table and the statistical analysis plan were locked before any eICU outcome was examined, and the plans for Parts 2 and 3 were each locked before those analyses were run; all four are provided in the Supplementary Material (S2, S5, S14 and S17).

## PATIENT AND PUBLIC INVOLVEMENT

Patients and members of the public were not involved in the design, conduct, reporting or dissemination of this study.

## ACKNOWLEDGEMENTS

We thank the clinical reviewer of the eICU term lists, and the School of Public Health, Fudan University, and the Institute of Global Health, University of Geneva, for their institutional support.

## Use of artificial intelligence

The authors designed the study and interpreted its findings. Claude (Anthropic; Claude Opus 5.5, accessed through Claude Code) assisted with writing and refining analysis code, executing analyses under the authors’ direction, preparing the input-mapping table and analysis plans from author-defined specifications, producing tables and figures, and drafting and revising manuscript text. GPT-6 Pro (OpenAI, through ChatGPT) was used to comment on drafts and to suggest language edits, which the authors reviewed sentence by sentence before accepting them. All analyses were conducted locally using controlled-access data; no individual-level patient data were transmitted to external services. The authors reviewed the locked documents, verified all reported numerical results against the analysis outputs, and critically reviewed and revised the complete manuscript. The authors accept full responsibility for its content.

## DATA AVAILABILITY

The eICU Collaborative Research Database (eICU-CRD) and MIMIC-IV are available through PhysioNet to credentialed researchers who have completed the required data use agreement (eICU-CRD v2.0). The authors cannot redistribute these datasets. Analysis code (Python scripts), the locked input-mapping table, the statistical analysis plan and the plans for Parts 2 and 3 will be made available at https://github.com/ping-ai685/stroke-icu-simulator-eicu. The frozen model package, the models re-estimated in Parts 2 and 3 and the frozen term dictionaries contain no patient records but are derived from credentialed data; they will be shared through PhysioNet under credentialed access and are available meanwhile from the corresponding author to investigators with access to MIMIC-IV and eICU-CRD.

## SUPPLEMENTARY MATERIAL

Supplementary material is provided in two files: the supplementary results and reports (S1, S3, S4, S6–S13, S15, S16, S18 and S19), and English translations of the four locked documents (S2, S5, S14 and S17).

S1. Simulator modules from the development study.

S2. Locked input-mapping table (v1.0), including clock offsets and weekday handling.

S3. Complete sensitivity analyses, including ICU exit prediction bias.

S4. Module-level calibration results.

S5. Locked statistical analysis plan (v1.0).

S6. Model reconstruction and verification report.

S7. Frozen terminology dictionaries and clinical review.

S8. Transfer-readiness criteria by hospital (post hoc).

S9. Censoring distributions and inverse probability of censoring weighting diagnostics.

S10. Comparison of the primary population with patients from non-included hospitals.

S11. Recalibration parameters by fold.

S12. Implementation log, including three coding corrections and the post hoc analysis.

S13. TRIPOD+AI, STRESS, and RECORD reporting checklists.

S14. Locked Part 2 analysis plan (v1.1), amendment record, and frozen list of non-invasive ventilation boundary devices.

S15. Outcome-blind quality-control assessment for Part 2.

S16. Part 2 model updating and recalibration by fold, including 48- and 72-hour results.

S17. Locked Part 3 analysis plan (v1.0) and outcome-blind input review (Part 3a).

S18. Complete Part 3 results across training configurations (groups 1, 2a, 2b, and 3), prediction horizons (24, 48, and 72 hours), and trajectory measures.

S19. Part 3 training datasets by fold, including sample sizes, case mix, and modules retaining earlier parameters.

