## Supplementary Material 1: results and reports (S1, S3, S4, S6-S13, S15, S16, S18, S19) for "Where does a stroke ICU trajectory simulator lose accuracy in other hospitals?"

All tables in this supplement were generated by script from summary results (no patient-level data). Hospitals are not identified. Differences are first minus second in the 24-hour live ICU exit Brier score unless stated otherwise; negative values mean the first is more accurate. 95% confidence intervals (CIs) come from 2,000 hospital-cluster bootstrap samples (seed 20261111). A difference is called clear only when its CI excludes zero.

The four locked documents are provided in Supplementary material 2, each as an English translation of the locked Chinese original:

- S2. Input-mapping table v1.0 (locked 11 November 2026)
- S5. Statistical analysis plan v1.0 (locked 11 November 2026)
- S14. Part 2 analysis plan v1.1 (locked 13 November 2026), with its amendment record and the frozen list of non-invasive boundary devices
- S17. Part 3 analysis plan v1.0 (locked 14 November 2026), with the outcome-blind input check (Part 3a)

The Chinese originals and the analysis code will be deposited in the code repository; the frozen model package and the frozen term dictionaries will be shared through PhysioNet under credentialed access (see Data Availability).

#### Contents



S1. Simulator modules ... 2
S3. Sensitivity analyses ... 3
S4. Module-level calibration in eICU ... 6
S6. Rebuild verification of the frozen models ... 8
S7. Frozen term dictionaries and clinical review ... 9
S8. Readiness criteria in the records (post hoc) ... 11
S9. Censoring and inverse probability of censoring weights ... 13
S10. Primary versus non-included hospitals ... 13
S11. Recalibration parameters by fold (Part 1 model updating) ... 15
S12. Implementation log summary ... 19
S13. Reporting checklists ... 22

S15. Part 2 outcome-blind quality control 29
S16. Part 2 re-estimation, recalibration and results at 48 and 72 hours 31
S18. Part 3 results for every training point 38
S19. Part 3 training sets and inherited modules 44


### S1. Simulator modules

The simulator validated here is configuration A of the development study, frozen on 6 November 2026 and used without change. It advances each patient one hour at a time through a fixed sequence of modules.

| Module | Predicts | Time step | Risk set | Algorithm |
| --- | --- | --- | --- | --- |
| D2-0 | First condition state (one of four hidden Markov model states) | Hour 6 | Alive in ICU at hour 6 | Logistic regression with natural cubic splines (L1) |
| D2 | Next condition state, by current state 0 / 1 / 2 / 3 | Every 6 hours | Alive in ICU | Elastic net (L2) / LightGBM (L3) / L1 / L2 |
| D1 | Death in the ICU | Hourly | Alive in ICU | L1 |
| C1 | Stay / move to the other unit type / leave the ICU | Hourly | Alive in ICU | L1 (no candidate met the selection criterion) |
| D3a | Readiness gained (criteria not met → met) | Hourly | Criteria not met | L3 |
| D3b | Readiness lost (criteria met → not met) | Hourly | Criteria met | L3 |
| P1a | Direct hospital discharge within 1 hour of ICU exit | At exit | Alive exits | L1 (no candidate met the selection criterion) |
| P1b | ICU readmission / in-hospital death / hospital discharge | Hourly to 72 hours | Alive exits not directly discharged | L3 |

The four condition states, by their codes in the frozen model, are: neurological impairment with renal dysfunction (0); neurological impairment with respiratory support (1); neurological impairment with low support (2); and neurologically preserved with low support (3). States are computed from forward-filtered (past-only) probabilities of the hidden Markov model frozen in our earlier study.

Inputs for all ICU modules: condition state; readiness criteria met now, ever confirmed, and hours since confirmation; hours in the ICU; unit type; hour of day (4-hour blocks); weekend; age; stroke subtype; and reperfusion therapy. In the development study, each module had three candidate algorithms (L1, L2 and L3) with fixed hyperparameter grids. Among candidates with a calibration slope of 0.8–1.2 in the internal validation period, the one with the lowest log loss was chosen, or a more interpretable candidate within 1% of it; if none qualified, L1 was used. Module formulas are given in the development study’s supplement.

The transfer-readiness criteria are met when, for 6 consecutive hours, there is no respiratory support; no continuous vasopressor or intravenous antihypertensive; no new neurological decline, continuous sedation or seizure; no critical metabolic abnormality; and at least 24 hours have passed since reperfusion therapy. They are confirmed at the end of those 6 hours. The criteria are a fixed set of clinical and record-derived conditions and do not represent a clinician’s decision to transfer.

---

### S3. Sensitivity analyses

Pre-specified sensitivity analyses S1–S12 and Q1–Q3 are defined in the input-mapping table (S2, section 11) and the statistical analysis plan (S5). S13 was added after locking but before any outcome or prediction had been seen (S12). Each analysis changes one rule and re-derives the inputs; the models are not changed.

**Table S3a. Primary comparison under each sensitivity analysis (24-hour live ICU exit).**

| Analysis | Change from the locked rules | Patient-landmarks | Brier, simulator | Brier, GBM | Simulator − GBM (95% CI) | Conclusion | Exit bias, simulator / GBM |
|---|---|---|---|---|---|---|---|
| Primary analysis | As locked | 8,245 | 0.1591 | 0.1587 | +0.0003 (−0.0030 to +0.0036) | No clear difference | −0.048 / −0.050 |
| S1 | Step-down or other-unit exits counted as ICU exit; no chaining of later records | 8,178 | 0.1690 | 0.1689 | +0.0001 (−0.0039 to +0.0038) | No clear difference | −0.064 / −0.066 |
| S2 (+1 h) | Clock offset +1 hour in all hospitals | 8,245 | 0.1588 | 0.1589 | −0.0001 (−0.0033 to +0.0031) | No clear difference | −0.046 / −0.049 |
| S2 (−1 h) | Clock offset −1 hour in all hospitals | 8,245 | 0.1592 | 0.1591 | +0.0001 (−0.0031 to +0.0032) | No clear difference | −0.049 / −0.051 |
| S3 (weekdays) | All days treated as weekdays | 8,245 | 0.1591 | 0.1587 | +0.0004 (−0.0030 to +0.0037) | No clear difference | −0.047 / −0.050 |
| S3 (weekends) | All days treated as weekend days | 8,245 | 0.1592 | 0.1589 | +0.0003 (−0.0030 to +0.0037) | No clear difference | −0.049 / −0.049 |
| S4 | GCS entries with total score only counted as an assessment | 8,245 | 0.1591 | 0.1587 | +0.0003 (−0.0030 to +0.0036) | No clear difference | −0.047 / −0.050 |
| S5 | Verbal score used as recorded (not set to non-assessable under invasive ventilation) | 8,245 | 0.1591 | 0.1587 | +0.0003 (−0.0030 to +0.0037) | No clear difference | −0.048 / −0.050 |
| S6 | Bridging interval for interval records 12 hours | 8,245 | 0.1589 | 0.1584 | +0.0005 (−0.0029 to +0.0038) | No clear difference | −0.049 / −0.051 |
| S7 | All patients with specified subtype in the 39 GCS-eligible hospitals | 8,591 | 0.1556 | 0.1550 | +0.0006 (−0.0029 to +0.0038) | No clear difference | −0.042 / −0.046 |
| S8 | Incomplete or out-of-definition hypertonic saline names interpreted leniently | 8,245 | 0.1590 | 0.1587 | +0.0003 (−0.0030 to +0.0036) | No clear difference | −0.048 / −0.050 |
| S9 | Duration of treatment entries 12 hours instead of 6 | 8,245 | 0.1593 | 0.1591 | +0.0002 (−0.0030 to +0.0034) | No clear difference | −0.049 / −0.052 |
| S10 | Readiness criteria without treatment entries | 8,245 | 0.1587 | 0.1585 | +0.0002 (−0.0030 to +0.0034) | No clear difference | −0.045 / −0.047 |
| S11 | Reperfusion without alteplase from the infusion table | 8,245 | 0.1590 | 0.1588 | +0.0002 (−0.0031 to +0.0036) | No clear difference | −0.047 / −0.050 |
| S12 | Reperfusion without mechanical thrombolysis entries | 8,245 | 0.1591 | 0.1587 | +0.0004 (−0.0030 to +0.0037) | No clear difference | −0.047 / −0.050 |

| Analysis | Change from the locked rules | Patient-landmarks | Brier, simulator | Brier, GBM | Simulator − GBM (95% CI) | Conclusion | Exit bias, simulator / GBM |
|---|---|---|---|---|---|---|---|
| S13 | Ventilator-setting labels counted only in stays with definite invasive ventilation and no non-invasive record (added after locking, before outcomes were seen) | 8,245 | 0.1502 | 0.1430 | +0.0072 (+0.0042 to +0.0109) | Simulator worse | −0.020 / −0.005 |
| Q2 | Censored patient-landmarks included with inverse probability of censoring weights | 8,245 | 0.1594 | 0.1591 | +0.0003 (−0.0030 to +0.0036) | No clear difference | −0.047 / −0.050 |
| Q3 | First ICU unit a neuro ICU (1,256 patients, 9 hospitals) | 3,659 | 0.1452 | 0.1466 | −0.0014 (−0.0056 to +0.0041) | No clear difference | −0.020 / −0.020 |
| Q1 | Patient-level instead of hospital-level bootstrap (for comparison with the development study only) | 8,245 | 0.1591 | 0.1587 | +0.0003 (−0.0016 to +0.0022) | No clear difference | — |

Exit bias is the mean predicted minus the observed proportion leaving the ICU alive within 24 hours. The primary conclusion was unchanged in 16 of 17 analyses (S1–S13 counted with S2 and S3 as two analyses each, plus Q2 and Q3); Q1 is reported only for comparison with the development study, which used a patient-level bootstrap. In S1, stays are not chained across step-down units, so the number of patient-landmarks differs. In S7 the population is larger (3,244 patients in 39 hospitals).

**Table S3b. Unweighted and inverse-probability-of-censoring-weighted (IPCW) results by horizon (Q2).**

| Horizon | Brier, simulator (unweighted / IPCW) | Brier, GBM (unweighted / IPCW) | Simulator − GBM, unweighted (95% CI) | Simulator − GBM, IPCW (95% CI) |
|---|---|---|---|---|
| 24 h | 0.1591 / 0.1594 | 0.1587 / 0.1591 | +0.0003 (−0.0030 to +0.0036) | +0.0003 (−0.0030 to +0.0036) |
| 48 h | 0.2281 / 0.2280 | 0.2304 / 0.2301 | −0.0023 (−0.0103 to +0.0047) | −0.0022 (−0.0102 to |

| Horizon | Brier, simulator (unweighted / IPCW) | Brier, GBM (unweighted / IPCW) | Simulator − GBM, unweighted (95% CI) | Simulator − GBM, IPCW (95% CI) |
| --- | --- | --- | --- | --- |
| | | | | +0.0047) |
| 72 h | 0.2254 / 0.2250 | 0.2305 / 0.2298 | −0.0051 (−0.0166 to +0.0042) | −0.0048 (−0.0163 to +0.0044) |

The unweighted and weighted estimates in Table S3b were computed in the same bootstrap samples, so the unweighted 24-hour interval in this table matches Table S3a.

---

#### S4. Module-level calibration in eICU

Frozen module predictions were compared with what was observed in the eICU primary population (2,911 patients, 36 hospitals), using the Part 1 inputs. Rows are patient-hours (or patient-windows for condition-state modules, and alive exits for P1a) in each module’s risk set. For multiclass modules, calibration is shown for each class against all others.

| Module | Algorithm | Outcome class | Rows at risk | Observed | Predicted (mean) | Calibration intercept | Calibration slope | C statistic |
| --- | --- | --- | --- | --- | --- | --- | --- | --- |
| D1 ICU death | L1 | event | 316,566 | 0.0008 | 0.0007 | 0.05 | 0.97 | 0.834 |
| D2-0 first condition state | L1 | state 0 | 2,911 | 0.0666 | 0.1397 | −0.86 | 0.60 | 0.606 |
| D2-0 first condition state | L1 | state 1 | 2,911 | 0.1481 | 0.2482 | −0.66 | 0.69 | 0.619 |
| D2-0 first condition state | L1 | state 2 | 2,911 | 0.0701 | 0.0636 | 0.11 | 0.51 | 0.588 |
| D2-0 first condition state | L1 | state 3 | 2,911 | 0.7152 | 0.5485 | 0.75 | 1.03 | 0.587 |
| D2 from state 0 | L2 | state 0 | 7,418 | 0.7476 | 0.7883 | −0.23 | 17.97 | 0.548 |
| D2 from state 0 | L2 | state 1 | 7,418 | 0.1259 | 0.1163 | 0.09 | 0.77 | 0.562 |
| D2 from state 0 | L2 | state 2 | 7,418 | 0.0280 | 0.0191 | 0.40 | 0.85 | 0.538 |
| D2 from state 0 | L2 | state 3 | 7,418 | 0.0984 | 0.0764 | 0.28 | 0.77 | 0.523 |

| Module | Algorithm | Outcome class | Rows at risk | Observed | Predicted (mean) | Calibration intercept | Calibration slope | C statistic |
| --- | --- | --- | --- | --- | --- | --- | --- | --- |
| D2 from state 1 | L3 | state 0 | 7,748 | 0.1212 | 0.1066 | 0.15 | 1.01 | 0.687 |
| D2 from state 1 | L3 | state 1 | 7,748 | 0.7555 | 0.7929 | −0.22 | 0.79 | 0.589 |
| D2 from state 1 | L3 | state 2 | 7,748 | 0.0318 | 0.0234 | 0.32 | 0.67 | 0.565 |
| D2 from state 1 | L3 | state 3 | 7,748 | 0.0915 | 0.0772 | 0.19 | 0.54 | 0.546 |
| D2 from state 2 | L1 | state 0 | 4,195 | 0.0522 | 0.0563 | −0.08 | 0.51 | 0.597 |
| D2 from state 2 | L1 | state 1 | 4,195 | 0.0477 | 0.0576 | −0.20 | 0.34 | 0.561 |
| D2 from state 2 | L1 | state 2 | 4,195 | 0.7194 | 0.6821 | 0.18 | 0.60 | 0.544 |
| D2 from state 2 | L1 | state 3 | 4,195 | 0.1807 | 0.2039 | −0.15 | 0.76 | 0.562 |
| D2 from state 3 | L2 | state 0 | 28,800 | 0.0277 | 0.0293 | −0.06 | 0.94 | 0.663 |
| D2 from state 3 | L2 | state 1 | 28,800 | 0.0214 | 0.0260 | −0.20 | 0.98 | 0.514 |
| D2 from state 3 | L2 | state 2 | 28,800 | 0.0252 | 0.0269 | −0.07 | 0.95 | 0.578 |
| D2 from state 3 | L2 | state 3 | 28,800 | 0.9257 | 0.9178 | 0.11 | 0.89 | 0.594 |
| D3a readiness gained | L3 | event | 237,107 | 0.0232 | 0.0329 | −0.40 | 0.99 | 0.840 |
| D3b readiness lost | L3 | event | 76,548 | 0.0643 | 0.0347 | 0.67 | 1.28 | 0.762 |
| C1 destination | L1 | stay | 316,318 | 0.9904 | 0.9941 | −0.50 | 0.49 | 0.723 |
| C1 destination | L1 | move to other unit type | 316,318 | 0.0017 | 0.0003 | 1.68 | 0.76 | 0.654 |
| C1 destination | L1 | leave ICU | 316,318 | 0.0078 | 0.0056 | 0.34 | 0.51 | 0.738 |
| P1a direct discharge | L1 | event | 2,470 | 0.1490 | 0.0847 | 0.70 | 0.37 | 0.594 |
| P1b post-exit outcomes | L3 | no event | 108,105 | 0.9891 | 0.9925 | −0.39 | 0.72 | 0.706 |
| P1b post-exit outcomes | L3 | ICU readmission | 108,105 | 0.0006 | 0.0012 | −0.74 | 0.19 | 0.575 |
| P1b post-exit outcomes | L3 | in-hospital death | 108,105 | 0.0008 | 0.0012 | −0.36 | 0.79 | 0.861 |
| P1b post-exit outcomes | L3 | hospital discharge | 108,105 | 0.0095 | 0.0050 | 0.65 | 0.72 | 0.737 |

For the condition-state transition from state 0, the calibration slope of 17.97 for remaining in state 0 reflects frozen predictions that barely varied between patients (C statistic 0.548); see also S11.

---

#### S6. Rebuild verification of the frozen models

Before any eICU data were used, every model was rebuilt from the development code and seeds on MIMIC-IV only, and checked against the frozen files (statistical analysis plan, section 2.2, step 5). The software environment was identical to the development study (Python 3.9.6, scikit-learn 1.6.1, LightGBM 4.6.0 with deterministic settings, PyTorch 2.8.0, same machine). The 13 frozen model files were read only; their SHA-256 hashes are recorded in the repository.

| Level | Criterion | Result |
| --- | --- | --- |
| Determinism (same settings rebuilt twice) | Difference = 0 | Passed |
| Parameters: 11 logistic and LightGBM modules | Difference $\leq 10^{-6}$; LightGBM byte-identical | Passed (difference 0; byte-identical) |
| Parameters: 2 elastic-net modules (condition-state transitions from states 0 and 3) | Difference $\leq 10^{-6}$ | Not passed: largest coefficient differences $4.0 \times 10^{-4}$ and $1.3 \times 10^{-3}$ in the first rebuild, $2.2 \times 10^{-7}$ and $1.1 \times 10^{-7}$ in a second. The frozen coefficients were therefore written back into the rebuilt modules, after which the difference was 0 |
| Direct baselines (GBM, gated recurrent unit network) | Byte-identical / identical | Passed |
| System level: three direct baselines | Prediction difference $\leq 10^{-6}$ | Passed (difference 0) |
| System level: simulator B (all logistic modules) | Prediction difference $\leq 10^{-6}$ | Passed (difference 0) |
| System level: simulator A | Prediction | Not attainable in principle (see below). |

| Level | Criterion | Result |
| --- | --- | --- |
| | difference $\leq 10^{-6}$ | Primary-measure Brier score 0.12379 against 0.12379 |
| Loading from frozen parameters | Two runs identical | Passed (difference 0) |

The elastic-net modules were fitted with the saga solver, whose random seed the development code did not fix, so each refit differs slightly; the size of the difference varied from run to run. In the development study’s temporal validation, parallel processes had each refitted these modules, so the stored predictions of simulator A themselves came from slightly different coefficients, and the system-level criterion for simulator A could not be met exactly. Simulator B, which has no elastic-net module, reproduced exactly, confirming that the simulation engine is deterministic. From then on, every run loaded the two elastic-net modules from the frozen coefficients, intercepts and scaling parameters, and checked all parameters against the frozen files automatically. Because the complete model objects could not be serialised, the models were rebuilt and checked in every run, including every parallel process.

---

#### S7. Frozen term dictionaries and clinical review

The input-mapping table (S2) sets the rules; the frozen dictionaries list which eICU terms each rule uses. New eICU term lists were reviewed by the clinical reviewer of our earlier eICU study before locking (two rounds of comments and four confirmations; dictionary v1.0). A pre-lock check found 10 further spellings of hypertonic saline, added with the reviewer’s agreement (v1.1). During formal extraction, 62 new terms appeared, all in records of later ICU units chained to the first unit (15 stays, 0.2%), which the pre-lock check had not covered; extraction stopped as planned, the reviewer classified them, and they were frozen as v1.2 before extraction resumed. No term frozen in v1.0 or v1.1 was changed. A completeness check over the whole ICU stay then found no unknown term, and it was run before every later extraction.

| Dictionary file (v1.2) | Terms | Classes |
| --- | --- | --- |
| Respiratory devices | 425 | Not counted 212; invasive ventilation 113; non-invasive ventilation 49; ventilator, interface unknown 27; high-flow nasal cannula 24 |
| Infusion drugs | 224 | Not counted 105; hypertonic saline 41; intravenous antihypertensive infusion 31; transfusion 20; thrombolysis (conditional) 13; insulin infusion 10; mannitol 4 |
| Intake and output | 28 | Not counted 12; transfusion 8; hypertonic saline 5; mannitol 3 |
| Treatment entries | 133 | Not counted 62; transfusion 38; hypertonic saline 11; mannitol 9; thrombolysis for other indications (used only to exclude infusion-table alteplase) 7; reperfusion 4; insulin infusion 2 |

Fixed rules frozen with the dictionaries:

- **R1.** Alteplase in the infusion table counts as reperfusion only in ischaemic stroke, when the first such record lies within 24 hours of ICU time zero, the name does not indicate catheter clearance or a low-dose flush, and the stay has no treatment entry for thrombolysis for another indication (sensitivity analysis S11 removes this source).
- **R2.** The treatment entry for mechanical thrombolysis counts as reperfusion only in ischaemic stroke, as candidate evidence; it is not interpreted as thrombectomy (S12 removes it).
- **R3.** Respiratory support of unknown type counts as respiratory support but is not used to decide whether ventilation was invasive.
- **R4.** The primary analysis counts only records clearly identifiable as 3% or 23.4% sodium chloride. S8 adds three groups of incomplete or out-of-definition names, each flagged separately in the dictionary.
- **R5.** Terms decide what treatment was given; whether it was ongoing in a given hour follows the fixed timing rules of the mapping table. Treatment entries are not used to infer continuing treatment.

Every change is listed with its reason and the reviewer’s decision in the dictionary’s change log (12 entries for v1.1, 62 for v1.2), and every file carries a SHA-256 hash.

---

### S8. Readiness criteria in the records (post hoc)

This descriptive analysis was added after the Part 1 results had been seen. It changed no model, rule or conclusion. Each criterion is shown as the share of ICU hours in which it was not met under the Part 1 rules. Respiratory support and the neurological criterion are the two criteria not met far more often in eICU than in the development data.

**Table S8a. Share of ICU hours in which each criterion was not met.**

| Criterion not met (% of ICU hours) | eICU (Part 1 rules) | eICU (S13 rule) | MIMIC-IV ≤2016 (development) | MIMIC-IV 2017–2019 |
| --- | --- | --- | --- | --- |
| Respiratory support | 55.6 | 33.6 | 45.7 | 27.7 |
| Neurological (any) | 33.8 | 33.8 | 27.1 | 22.1 |
| – GCS not recorded >6 h | 15.7 | 15.7 | 4.5 | 4.5 |
| – Confirmed GCS decline | 3.5 | 3.5 | 5.5 | 3.7 |
| – Continuous sedation | 19.9 | 19.9 | 18.3 | 14.9 |
| Metabolic | 18.3 | 18.3 | 13.4 | 11.8 |
| Vasopressor | 7.4 | 7.4 | 10.8 | 7.8 |
| IV antihypertensive | 9.0 | 9.0 | 7.3 | 5.0 |
| Within 24 h of reperfusion | 3.8 | 3.8 | 3.1 | 3.2 |
| All six met | 24.6 | 36.4 | 37.0 | 55.4 |
| ICU hours, n | 316,566 | 316,566 | 377,014 | 240,495 |

**Table S8b. Among hours with exactly one criterion not met, which criterion it was.**

| Sole unmet criterion (% of hours with exactly one unmet) | eICU (Part 1 rules) | eICU (S13 rule) | MIMIC-IV ≤2016 | MIMIC-IV 2017–2019 |
| --- | --- | --- | --- | --- |
| Respiratory support | 56.7 | 28.8 | 52.8 | 35.2 |

| Sole unmet criterion (% of hours with exactly one unmet) | eICU (Part 1 rules) | eICU (S13 rule) | MIMIC-IV ≤2016 | MIMIC-IV 2017–2019 |
| --- | --- | --- | --- | --- |
| Neurological (any) | 21.6 | 34.6 | 15.0 | 24.7 |
| Metabolic | 8.6 | 14.0 | 10.6 | 15.9 |
| Vasopressor | 4.0 | 5.9 | 7.0 | 6.7 |
| IV antihypertensive | 4.8 | 9.3 | 8.4 | 6.9 |
| Within 24 h of reperfusion | 4.3 | 7.3 | 6.3 | 10.7 |
| Hours with exactly one unmet (% of all) | 38.1 | 34.1 | 31.6 | 22.1 |

**Table S8c. Variation between hospitals.**

| Measure (% of ICU hours), 28 hospitals with ≥20 patients | Median | Interquartile range | Range |
| --- | --- | --- | --- |
| Respiratory support flagged | 51.1 | 36.8 to 84.0 | 21.1 to 99.9 |
| Respiratory support flagged (S13 rule) | 32.8 | 26.2 to 48.6 | 13.1 to 69.5 |
| GCS not recorded >6 h | 11.3 | 7.1 to 31.2 | 0.8 to 99.5 |
| All six met | 11.6 | 4.0 to 31.5 | 0.0 to 53.9 |

**Table S8d. Observed and predicted 24-hour live exit among patient-landmarks whose criteria had not yet been confirmed, by the criterion not met at the landmark.**

| Patient-landmarks not yet confirmed, by criterion at the landmark | n | Observed 24-h live exit | Simulator | GBM |
| --- | --- | --- | --- | --- |
| All six met now (not yet confirmed) | 1,071 | 0.266 | 0.247 | 0.301 |
| Respiratory support unmet | 3,317 | 0.167 | 0.094 | 0.050 |
| Neurological (any) unmet | 3,095 | 0.124 | 0.103 | 0.091 |
| Metabolic unmet | 1,005 | 0.093 | 0.087 | 0.076 |
| Vasopressor unmet | 372 | 0.073 | 0.075 | 0.044 |

| Patient-landmarks not yet confirmed, by criterion at the landmark | n | Observed 24-h live exit | Simulator | GBM |
| --- | --- | --- | --- | --- |
| IV antihypertensive unmet | 687 | 0.092 | 0.101 | 0.088 |
| Within 24 h of reperfusion unmet | 505 | 0.109 | 0.063 | 0.106 |

A patient-landmark can appear in more than one row of Table S8d.

---

#### S9. Censoring and inverse probability of censoring weights

Patient-landmarks whose stay was censored within the prediction horizon were excluded from the primary analysis. Censoring arose when a stay ended with transfer to a step-down unit or another ICU and no later record was linked. Q2 included these patient-landmarks with inverse probability of censoring weights, capped at the 99th percentile.

| Horizon | Patient-landmarks | Censored within horizon | Median weight | Maximum weight before capping | Cap (99th percentile) | Effective sample size | Uncensored patient-landmarks |
| --- | --- | --- | --- | --- | --- | --- | --- |
| 24 h | 8,340 | 95 (1.1%) | 1.003 | 1.082 | 1.065 | 8,243 | 8,245 |
| 48 h | 8,340 | 189 (2.3%) | 1.010 | 1.126 | 1.111 | 8,145 | 8,151 |
| 72 h | 8,340 | 260 (3.1%) | 1.014 | 1.166 | 1.150 | 8,069 | 8,080 |

Censoring was below 10% at every horizon, and the primary analysis, Q2 and S1 agreed in direction (Table S3a), so, as pre-specified, the results were not labelled as sensitive to censoring.

---

#### S10. Primary versus non-included hospitals

The 36 primary hospitals were selected, before any outcome was computed, for regular GCS charting and use of the infusion table. Their patients are compared here with those of the 140 other hospitals in the frozen stroke cohort. Figures are for all first ICU unit stays in the cohort, before stays with unspecified stroke subtype were excluded.

| Characteristic | 36 primary hospitals | 140 other hospitals |
| --- | --- | --- |
| Hospitals, n | 36 | 140 |
| Patients, n | 4,097 | 4,182 |
| Age, median (years) | 69.0 | 68.0 |
| Women, % | 48.1 | 48.9 |
| ICU length of stay, median (hours) | 52.5 | 48.6 |
| Died in ICU, % | 7.8 | 7.7 |
| Reperfusion therapy in ischaemic stroke, % | 30.1 | 28.3 |
| Stroke subtype: ischaemic stroke, % | 41.1 | 36.2 |
| Stroke subtype: unspecified, % | 28.9 | 36.0 |
| Stroke subtype: intracerebral haemorrhage, % | 21.7 | 20.3 |
| Stroke subtype: subarachnoid haemorrhage, % | 6.9 | 6.3 |
| Stroke subtype: ICH and SAH, % | 1.3 | 1.2 |
| Admission source: emergency department, % | 66.7 | 61.6 |
| Admission source: direct admission, % | 17.3 | 20.9 |
| Admission source: ward, % | 9.1 | 9.3 |
| Admission source: operating room, % | 5.8 | 6.2 |
| Admission source: another ICU, % | 1.1 | 1.9 |
| First ICU unit type: Neuro ICU, % | 41.4 | 28.4 |
| First ICU unit type: Med-Surg ICU, % | 36.5 | 48.8 |
| First ICU unit type: MICU, % | 8.8 | 3.8 |
| First ICU unit type: SICU, % | 6.2 | 6.4 |
| First ICU unit type: Cardiac ICU, % | 3.0 | 6.5 |
| First ICU unit type: CCU-CTICU, % | 2.4 | 3.8 |
| First ICU unit type: CTICU, % | 0.9 | 2.0 |
| First ICU unit type: CSICU, % | 0.7 | 0.3 |

| Characteristic | 36 primary hospitals | 140 other hospitals |
| --- | --- | --- |
| Hospital beds: ≥500, % | 65.7 | 35.4 |
| Hospital beds: 250–499, % | 23.7 | 21.6 |
| Hospital beds: missing, % | 5.9 | 14.4 |
| Hospital beds: 100–249, % | 4.7 | 24.2 |
| Teaching hospital: no, % | 55.3 | 76.1 |
| Teaching hospital: yes, % | 44.7 | 23.9 |
| US region: Midwest, % | 40.2 | 27.6 |
| US region: South, % | 28.9 | 34.6 |
| US region: West, % | 14.1 | 30.1 |
| US region: Northeast, % | 14.1 | 1.1 |
| US region: missing, % | 2.8 | 6.6 |
| Hospital beds: <100, % | — | 4.4 |

The primary hospitals were larger, more often teaching hospitals and more often had a neuro ICU as first unit; patient characteristics were similar.

---

#### S11. Recalibration parameters by fold (Part 1 model updating)

As a separately labelled update in Part 1, an intercept (a) and slope (b) were re-estimated for each module in five folds split by hospital, using training hospitals only, and applied to held-out hospitals. For multiclass modules, each non-reference class’s log-odds was adjusted and the probabilities were renormalised (softmax). A module whose rarest outcome had fewer than 50 events in a fold was not updated.

| Fold | Module | Events in rarest class | Intercept a and slope b |
| --- | --- | --- | --- |
| 1 | D1 ICU death | 204 | a = −1.50, b = 0.75 |
| 1 | D2-0 first condition state | 158 | state 0: a = −1.35, b = 0.74; state 1: a = −0.94, b = 0.85; state 2: a = −1.35, b = 0.47 |
| 1 | D2 from state 0 | 176 | state 1: a = 48.97, b = 26.51; state 2: a = 4.77, b = 2.15; state 3: a = 23.90, b = 11.11 |
| 1 | D2 from state 1 | 200 | state 0: a = 0.16, b = 0.93; state 2: a = −0.88, b = 0.62; state 3: a = −0.83, b = 0.48 |
| 1 | D2 from state 2 | 160 | state 0: a = −1.30, b = 0.49; state 1: a = −1.66, b = 0.42; state 3: a = −0.47, b = 0.72 |
| 1 | D2 from state 3 | 532 | state 0: a = 274.67, b = 80.79; state 1: a = 29.25, b = 9.25; state 2: a = 74.66, b = 22.16 |
| 1 | D3a readiness gained | 4,157 | a = −0.42, b = 1.01 |
| 1 | D3b readiness lost | 3,634 | a = 1.24, b = 1.21 |
| 1 | C1 destination | 439 | move to other unit type: a = −2.80, b = 0.42; leave ICU: a = −1.83, b = 0.52 |
| 1 | P1a direct discharge | 305 | a = −0.95, b = 0.30 |
| 1 | P1b post-exit outcomes | 52 | ICU readmission: a = −6.08, b = 0.19; in-hospital death: a = −1.55, b = 0.80; hospital discharge: a = −0.61, b = 0.74 |
| 2 | D1 ICU death | 186 | a = −1.21, b = 0.80 |
| 2 | D2-0 first condition state | 131 | state 0: a = −1.66, b = 0.63; state 1: a = −1.15, b = 0.59; state 2: a = −0.97, b = 0.61 |
| 2 | D2 from state 0 | 144 | state 1: a = 43.86, b = 23.85; state 2: a = 2.42, b = 1.52; state 3: a = 20.17, b = 9.46 |
| 2 | D2 from state 1 | 194 | state 0: a = 0.47, b = 1.16; state 2: a = 0.66, b = 1.05; state 3: a = −1.32, b = 0.34 |
| 2 | D2 from state 2 | 154 | state 0: a = −1.25, b = 0.56; state 1: a = −1.21, b = 0.64; state 3: a = −0.53, b = 0.74 |

| Fold | Module | Events in rarest class | Intercept a and slope b |
| --- | --- | --- | --- |
| 2 | D2 from state 3 | 448 | state 0: $a = 282.46$, $b = 83.08$; state 1: $a = -0.35$, $b = 0.99$; state 2: $a = 73.28$, $b = 21.78$ |
| 2 | D3a readiness gained | 4,394 | $a = -0.45$, $b = 0.98$ |
| 2 | D3b readiness lost | 3,971 | $a = 1.85$, $b = 1.38$ |
| 2 | C1 destination | 436 | move to other unit type: $a = -2.42$, $b = 0.46$; leave ICU: $a = -2.10$, $b = 0.47$ |
| 2 | P1a direct discharge | 286 | $a = -0.78$, $b = 0.36$ |
| 2 | P1b post-exit outcomes | 48 | not updated (too few events) |
| 3 | D1 ICU death | 199 | $a = -1.52$, $b = 0.76$ |
| 3 | D2-0 first condition state | 162 | state 0: $a = -1.47$, $b = 0.59$; state 1: $a = -0.98$, $b = 0.64$; state 2: $a = -1.07$, $b = 0.56$ |
| 3 | D2 from state 0 | 170 | state 1: $a = 46.65$, $b = 25.31$; state 2: $a = 5.67$, $b = 2.42$; state 3: $a = 33.03$, $b = 15.05$ |
| 3 | D2 from state 1 | 206 | state 0: $a = 0.12$, $b = 0.97$; state 2: $a = -0.52$, $b = 0.76$; state 3: $a = -1.14$, $b = 0.42$ |
| 3 | D2 from state 2 | 166 | state 0: $a = -1.44$, $b = 0.45$; state 1: $a = -1.30$, $b = 0.55$; state 3: $a = -0.49$, $b = 0.79$ |
| 3 | D2 from state 3 | 519 | state 0: $a = 314.37$, $b = 92.30$; state 1: $a = 25.57$, $b = 8.20$; state 2: $a = 88.86$, $b = 26.19$ |
| 3 | D3a readiness gained | 3,958 | $a = -0.61$, $b = 0.96$ |
| 3 | D3b readiness lost | 3,563 | $a = 1.86$, $b = 1.37$ |
| 3 | C1 destination | 450 | move to other unit type: $a = -1.50$, $b = 0.57$; leave ICU: $a = -1.74$, $b = 0.53$ |
| 3 | P1a direct discharge | 258 | $a = -0.85$, $b = 0.40$ |

| Fold | Module | Events in rarest class | Intercept a and slope b |
| --- | --- | --- | --- |
| 3 | P1b post-exit outcomes | 53 | ICU readmission: a = −6.52, b = 0.12; in-hospital death: a = −1.15, b = 0.84; hospital discharge: a = −0.88, b = 0.68 |
| 4 | D1 ICU death | 211 | a = −1.21, b = 0.79 |
| 4 | D2-0 first condition state | 163 | state 0: a = −1.40, b = 0.67; state 1: a = −0.94, b = 0.75; state 2: a = −0.90, b = 0.60 |
| 4 | D2 from state 0 | 179 | state 1: a = 43.77, b = 23.82; state 2: a = 6.28, b = 2.57; state 3: a = 34.11, b = 15.52 |
| 4 | D2 from state 1 | 188 | state 0: a = 0.11, b = 0.97; state 2: a = −0.57, b = 0.76; state 3: a = −0.97, b = 0.56 |
| 4 | D2 from state 2 | 161 | state 0: a = −1.37, b = 0.47; state 1: a = −1.68, b = 0.41; state 3: a = −0.43, b = 0.78 |
| 4 | D2 from state 3 | 435 | state 0: a = 293.14, b = 86.18; state 1: a = 5.51, b = 2.65; state 2: a = 81.93, b = 24.24 |
| 4 | D3a readiness gained | 4,492 | a = −0.29, b = 1.02 |
| 4 | D3b readiness lost | 3,943 | a = 1.19, b = 1.21 |
| 4 | C1 destination | 516 | move to other unit type: a = −2.72, b = 0.42; leave ICU: a = −1.84, b = 0.53 |
| 4 | P1a direct discharge | 332 | a = −0.50, b = 0.42 |
| 4 | P1b post-exit outcomes | 51 | ICU readmission: a = −5.39, b = 0.29; in-hospital death: a = −1.18, b = 0.82; hospital discharge: a = −0.61, b = 0.73 |
| 5 | D1 ICU death | 192 | a = −1.70, b = 0.73 |
| 5 | D2-0 first condition state | 155 | state 0: a = −1.43, b = 0.69; state 1: a = −0.83, b = 1.03; state 2: a = −1.08, b = 0.59 |
| 5 | D2 from state 0 | 163 | state 1: a = 42.11, b = 22.96; state 2: a = 6.24, b = 2.57; state 3: a = 31.33, b = 14.29 |
| 5 | D2 from state 1 | 196 | state 0: a = 0.06, b = 0.96; state 2: a = −0.22, b = 0.84; state 3: a = −1.27, b = 0.34 |

| Fold | Module | Events in rarest class | Intercept a and slope b |
| --- | --- | --- | --- |
| 5 | D2 from state 2 | 159 | state 0: $a = -1.29$, $b = 0.51$; state 1: $a = -1.89$, $b = 0.31$; state 3: $a = -0.47$, $b = 0.68$ |
| 5 | D2 from state 3 | 530 | state 0: $a = 296.07$, $b = 87.02$; state 1: $a = 17.68$, $b = 6.01$; state 2: $a = 74.02$, $b = 21.98$ |
| 5 | D3a readiness gained | 5,031 | $a = -0.41$, $b = 0.97$ |
| 5 | D3b readiness lost | 4,565 | $a = 1.44$, $b = 1.23$ |
| 5 | C1 destination | 367 | move to other unit type: $a = -2.18$, $b = 0.52$; leave ICU: $a = -1.84$, $b = 0.52$ |
| 5 | P1a direct discharge | 291 | $a = -0.76$, $b = 0.39$ |
| 5 | P1b post-exit outcomes | 52 | ICU readmission: $a = -5.94$, $b = 0.21$; in-hospital death: $a = -1.43$, $b = 0.78$; hospital discharge: $a = -0.51$, $b = 0.76$ |

For the condition-state transitions from states 0 and 3, the estimated slopes were 23–27 and 81–92 in every fold, against 0.3–1.4 for other modules. The frozen predictions of these two modules hardly separated patients in eICU, so the update amounted to re-estimating them from eICU data.

---

### S12. Implementation log summary

The full implementation log (Chinese) will be deposited with the code. Its main entries are summarised here in date order.

**11 November 2026: data check, mapping table, term review and locking.** The eICU data were checked item by item for readiness components, unit types, timing and post-exit outcomes. The mapping table was revised four times before locking as v1.0. The new term lists were reviewed by the same clinical reviewer as in our earlier eICU study (dictionary v1.0, then v1.1

with 10 hypertonic saline spellings). Extraction code passed 40 unit tests. Pre-lock checks covered stay chaining, clock offsets, the primary hospital list and fixed inputs; the clock-offset test was changed to use all stays in each hospital, because 113 hospitals had too few stroke stays (mapping table v0.4). The statistical analysis plan was revised after methodological review and locked as v1.0. At locking, no eICU outcome, condition state, readiness status or model prediction had been computed.

**11–12 November: rebuild of the frozen models (MIMIC-IV only).** See S6. One run stalled because two OpenMP libraries were loaded in a different order from the development study; the order was restored.

**12 November: eICU extraction.** Condition-state windows were extracted over the whole ICU stay; for stays without chained units, the first 12 windows matched our earlier study cell for cell in all 17 continuous variables. Extraction of hourly readiness stopped, as planned, at 62 unknown terms (S7); they were reviewed and frozen as v1.2 before extraction resumed. Data checks passed.

**12 November: S13 added before outcomes were seen.** Respiratory support was flagged in 55.6% of ICU hours, against 35.2% in MIMIC-IV. Ventilator-setting labels, mostly the patient’s respiratory rate, flagged 50.8% of hours on their own; in 935 stays (32%) they were the only ventilation evidence. Our earlier eICU study had used these labels only in stays with definite invasive ventilation and no non-invasive record. This was not one of the four grounds for revising a locked document (data leakage, outcome-definition error, selection bias, time leakage), so the primary analysis kept the locked rule, and S13 applied the earlier study’s restriction. S13 was defined before any outcome or prediction had been seen.

**12–13 November: primary, secondary and sensitivity analyses.** A null-variant check reproduced the primary analysis exactly before sensitivity runs. Three corrections were made during implementation, none of which changed the analysis plan:

1. *Simplified simulators (coding error).* The rebuild check compared all modules with the frozen files, including modules that simplified simulator C refits by design, and so stopped for C. The check was restricted to modules that are not refitted, as the plan specifies; results for simplified simulators A and B were unaffected and kept, and C was rerun.
2. *Q3 first unit type (coding error).* The first run used the mapped two-category unit type instead of the original eICU unit type and found no patients. It was corrected to the original field; the censoring model of Q2 was corrected likewise (24-hour difference +0.00032 before, +0.00030 after).
3. *S7 omitted.* S7 was missing from the sensitivity-analysis script and was run afterwards; it needed no new simulation because the extended population had already been simulated.

**13 November: post hoc analysis.** The breakdown of readiness criteria in S8 was added after the results had been seen, on a reviewer’s suggestion, and is labelled post hoc throughout.

**13–14 November: Part 2.** The plan was drafted after Part 1, reviewed clinically and methodologically, locked as v1.0, amended to v1.1 after an outcome-blind check (S14, S15), and run as planned. One implementation finding was recorded after the run: the eICU hourly tables carry a placeholder weekend column (always false), and the re-estimated destination module in U3 used it directly, so the weekend term of that module was not learnt from eICU data; in simulation, weekends followed the random starting weekday. This finding did not involve data leakage, outcome definition, selection bias or time leakage, so the locked Part 2 results were not changed. U2 was not affected; Part 3 assigned random starting weekdays to every training stay.

**14–15 November: Part 3.** An outcome-blind input check (Part 3a) found no new mapping error (S17). The plan went through five drafts with methodological review, was confirmed by the clinical reviewer and locked as v1.0. All 54 training points and folds ran without error; the 6 modules that kept earlier parameters were exactly those expected before training (S19).

---

#### S13. Reporting checklists

Locations refer to the manuscript by section, because page numbers change with layout. Item labels are short paraphrases; the full wording is in the source publications: TRIPOD+AI (Collins et al., BMJ 2024;385:e078378), STRESS-DES (Monks et al., Journal of Simulation 2019;13:55–67) and RECORD (Benchimol et al., PLoS Medicine 2015;12:e1001885). Where a journal requires its own forms, the locations below can be copied onto them. “Not reported” marks items the manuscript does not yet address.

**Applicability.** Part 1 is an external evaluation of frozen models (TRIPOD+AI items marked E). Parts 2 and 3 re-estimate parameters with model structures, variables and hyperparameters fixed in the development study, so development items (D) are answered for those parts. STRESS-DES is used because the simulator follows individual patients through discrete hourly events; it has no queues or shared resources.

**Table S13a. TRIPOD+AI.**

| Item | Topic (paraphrased) | Location in the manuscript |
| --- | --- | --- |
| 1 | Title identifies development or evaluation, target population and outcome | Title (question form); study type, population and outcome in the Abstract (Objective, Materials and Methods). Not stated in the title itself |
| 2 | Abstract (TRIPOD+AI for Abstracts) | Abstract |
| 3a | Healthcare context and rationale, existing models | Background and Significance, paragraphs 1–3 |

| Item | Topic (paraphrased) | Location in the manuscript |
| --- | --- | --- |
| 3b | Target population, intended purpose and users | Background and Significance, paragraph 2; Objective. Intended users are not named; Discussion and Limitations state that the readiness criteria are not clinical judgement and cannot be used to judge transfer timing |
| 3c | Known health inequalities | Not reported |
| 4 | Objectives, development or validation | Objective |
| 5a | Data sources, rationale, representativeness | Methods: Data and population; Supplementary S10 (primary versus non-included hospitals); Limitations, first paragraph |
| 5b | Dates of data | Methods: Data and population (eICU 2014–2015); development data in the development study |
| 6a | Setting, number and location of centres | Methods: Data and population (36 US hospitals); Table 1 |
| 6b | Eligibility criteria | Methods: Data and population; Figure 1a; Supplementary S2 (sections 1.1–1.4) |
| 6c | Treatments and how handled | Methods: The frozen simulator and comparators (readiness criteria include treatments such as respiratory support, vasopressors, antihypertensive infusions, reperfusion); Supplementary S2 (section 6) |
| 7 | Data pre-processing and quality checking | Methods: Locked documents; Data and population; Supplementary S2, S7, S12, S15, S17 (Part 3a). Not examined across sociodemographic groups |
| 8a | Outcome, horizon, how and when assessed | Methods: Outcomes and analysis (live ICU exit within 24 hours at four landmarks); Supplementary S2 (sections 5 and 7) |
| 8b | Qualifications of outcome assessors | Not applicable: outcome derived from recorded unit discharge times and status |
| 8c | Blinding of outcome assessment | Methods: Locked documents (mapping table and analysis plan locked before any eICU outcome was examined) |
| 9a | Choice of initial predictors | Fixed in the development study; Supplementary S1 |
| 9b | Definition and timing of | Methods: The frozen simulator and comparators; |

| Item | Topic (paraphrased) | Location in the manuscript |
| --- | --- | --- |
| | predictors | Supplementary S1, S2 (sections 2–6) |
| 9c | Qualifications of predictor assessors | Methods: Locked documents (clinical review of eICU term lists); Supplementary S7 |
| 10 | Study size | Methods: Data and population (all eligible patients in the frozen cohort). No sample size calculation; Limitations (number of hospitals) |
| 11 | Missing data | Methods: The frozen simulator and comparators (GCS missing > 6 hours counts as criterion not met; weekday unknown); Supplementary S2 (section 9) |
| 12a | How data were used, partitioning | Methods: Outcomes and analysis (frozen models applied unchanged); Part 2 and Part 3 (five folds split by hospital, evaluation in held-out hospitals) |
| 12b | Handling of predictors | As in the development study (Supplementary S1); unchanged in Parts 2 and 3 |
| 12c | Model type, building steps, tuning | Methods: The frozen simulator and comparators; Part 2; Part 3 (algorithms and hyperparameters fixed, no tuning); Supplementary S1 |
| 12d | Heterogeneity across clusters | Methods: Outcomes and analysis (random-effects meta-analysis with prediction intervals; hospital-cluster bootstrap; excluding one hospital at a time) |
| 12e | Performance measures and model comparisons | Methods: Outcomes and analysis |
| 12f | Model updating | Methods: Outcomes and analysis (recalibration by fold); Part 2 |
| 12g | How predictions were calculated | Methods: The frozen simulator and comparators (1,000 simulated paths per patient-landmark); Data availability (code and frozen model package) |
| 13 | Class imbalance methods | Not applicable: none used |
| 14 | Fairness approaches | Not reported |
| 15 | Model output and thresholds | Methods: Outcomes and analysis (predicted probabilities; no classification thresholds) |
| 16 | Differences between development and evaluation | Methods: Data and population; Results: Readiness criteria in the records (post hoc); Table 3; Discussion |

| Item | Topic (paraphrased) | Location in the manuscript |
| --- | --- | --- |
| | data | |
| 17 | Ethics approval and consent | Ethics |
| 18a | Funding | Funding |
| 18b | Conflicts of interest | Conflict of Interest |
| 18c | Protocol | Methods: Locked documents; Supplementary S2, S5, S14, S17 |
| 18d | Registration | Study Registration (not registered; locked plans in Supplementary S2, S5, S14, S17) |
| 18e | Data sharing | Data Availability |
| 18f | Code sharing | Data Availability |
| 19 | Patient and public involvement | Patient and Public Involvement (none) |
| 20a | Flow of participants, outcomes, follow-up | Results: Population; Figure 1a |
| 20b | Characteristics by data source | Table 1 |
| 20c | Comparison with development data | Table 3 (readiness inputs, eICU against MIMIC-IV); Supplementary S8, S19 (MIMIC-IV development case mix); development data described in the development study |
| 21 | Numbers of participants and events in each analysis | Results: Population; Results: Overall performance (8,245 patient-landmarks); Tables 2, 5 and 6; Supplementary S11, S16, S19 |
| 22 | Full model specification | Supplementary S1; Data Availability (frozen model package through PhysioNet) |
| 23a | Performance with confidence intervals, subgroups | Results; Tables 2, 4, 5 and 6; Figure 2; Supplementary S3 (Q3, neuro ICU subgroup). No sociodemographic subgroups |
| 23b | Heterogeneity across clusters | Results: Model structure and variation between hospitals; Figure 3 |
| 24 | Results of model updating | Results: Model structure and variation between hospitals (recalibration); Part 2; Part 3; Tables 4–6; |

| Item | Topic (paraphrased) | Location in the manuscript |
| --- | --- | --- |
| | | Supplementary S11, S16, S18 |
| 25 | Overall interpretation | Discussion |
| 26 | Limitations | Discussion: Limitations |
| 27a | Handling poor-quality or unavailable input data | Discussion (records and criteria must mean the same in a new setting); Limitations; Supplementary S2 (section 9) |
| 27b | User interaction and expertise | Not reported: the simulator is a research tool and is not deployed |
| 27c | Next steps for research | Discussion, final paragraph; Limitations, third paragraph (independent data); Conclusion |

**Table S13b. STRESS-DES.**

| Item | Topic | Location in the manuscript |
| --- | --- | --- |
| 1.1 | Purpose of the model | Background and Significance; Objective |
| 1.2 | Model outputs | Methods: Outcomes and analysis (probability of live ICU exit within 24, 48 and 72 hours from simulated paths; Brier score, calibration, C statistic; path measures) |
| 1.3 | Experimentation aims | Objective; Methods: Part 2 (input corrections U1a–U3), Part 3 (training points) |
| 2.1 | Base model overview diagram | Figure 1b; Supplementary S1; development study |
| 2.2 | Base model logic | Methods: The frozen simulator and comparators; Supplementary S1 |
| 2.3 | Scenario logic | Methods: Outcomes and analysis (simplified simulators A–C); Part 2; Part 3; Supplementary S3 (input-mapping scenarios S1–S13) |
| 2.4 | Algorithms | Methods: The frozen simulator and comparators (condition states from a frozen hidden Markov model; readiness criteria); Supplementary S1, S2 (section 6) |
| 2.5.1 | Entities | Patients (one ICU stay each); attributes in Supplementary S1 |

| Item | Topic | Location in the manuscript |
| --- | --- | --- |
| 2.5.2 | Activities | Methods: The frozen simulator and comparators (hourly condition, death, destination, readiness); Supplementary S1 |
| 2.5.3 | Resources | Not applicable: beds and staff are not modelled (Limitations, second paragraph) |
| 2.5.4 | Queues | Not applicable: no queues are modelled |
| 2.5.5 | Entry and exit points | Methods: Outcomes and analysis (simulation starts at ICU admission or at a landmark; ends at live exit, ICU death or 30 days); Supplementary S2 (sections 1.2, 5 and 7) |
| 3.1 | Data sources | Methods: Data and population; Supplementary S2 |
| 3.2 | Pre-processing | Methods: Data and population; Locked documents; Supplementary S2, S7, S15 |
| 3.3 | Input parameters | Supplementary S1 and S2; frozen model package (Data Availability); Supplementary S11, S16 (updated parameters) |
| 3.4 | Assumptions | Methods: The frozen simulator and comparators (clock offsets, random weekday, GCS missing counted as not met); Supplementary S2 (sections 2 and 9) |
| 4.1 | Initialisation | Methods: Outcomes and analysis (terminating simulation; each path starts from the patient’s recorded state at the landmark) |
| 4.2 | Run length | Methods: Data and population (follow-up up to 30 days); hourly time step |
| 4.3 | Estimation approach | Methods: Outcomes and analysis (1,000 paths per patient-landmark) |
| 5.1 | Software | Methods: Software |
| 5.2 | Random sampling | Supplementary S5 (sections 3 and 4.2; fixed seeds); Supplementary S18, S19 (seed 20261111). Not stated in the main text |
| 5.3 | Model execution | Methods: The frozen simulator and comparators (fixed hourly sequence of modules); Supplementary S1 |
| 5.4 | System specification | Supplementary S5 (section 10: local machine, 18 cores, 48 GB). Run times not reported |
| 6.1 | Model sharing | Data Availability (code in a public repository; frozen model package through PhysioNet under credentialed access) |

**Table S13c. RECORD (items additional to STROBE).** STROBE items 1–22 are covered by the corresponding sections of the manuscript (Title and Abstract; Background; Objective; Methods; Results; Discussion; Funding).

| Item | Topic (paraphrased) | Location in the manuscript |
| --- | --- | --- |
| 1.1 | Type of data and databases named in title or abstract | Abstract (eICU-CRD, MIMIC-IV) |
| 1.2 | Geographic region and time frame in title or abstract | Abstract (36 US hospitals). Time frame (2014–2015) given in Methods only |
| 1.3 | Linkage of databases stated | Not applicable: no databases were linked |
| 6.1 | Codes or algorithms used to select the population | Methods: Data and population; Supplementary S2 (sections 1.1–1.4); earlier eICU study for the frozen cohort |
| 6.2 | Validation of selection codes or algorithms | Methods: Data and population (frozen cohort of our earlier eICU study); Supplementary S7 (clinical review of term lists) |
| 6.3 | Flow diagram of linkage | Not applicable: no linkage; population flow in Figure 1a |
| 7.1 | Codes or algorithms for outcomes, exposures and covariates | Supplementary S2 (all inputs and outcomes) and S7 (frozen term dictionaries) |
| 12.1 | Extent of investigators’ access to the database | Data Availability (credentialed PhysioNet access to the full databases) |
| 12.2 | Data cleaning methods | Methods: Locked documents; Supplementary S2, S12, S15 |
| 12.3 | Linkage methods | Not applicable: no linkage |
| 13.1 | Selection of persons, including filtering for data quality | Methods: Data and population (hospital selection for GCS and infusion records before outcomes were examined); Figure 1a |
| 19.1 | Limitations of using data not collected for the research question | Discussion: Limitations (selection for charting completeness; model and mapping errors not separable; records capture decisions only in part; inferred timing) |

| Item | Topic (paraphrased) | Location in the manuscript |
| --- | --- | --- |
| 22.1 | Access to protocol, raw data and code | Data Availability; Supplementary S2, S5, S14, S17 |

### S15. Part 2 outcome-blind quality control

These checks were run on the revised inputs before any Part 2 model was evaluated; they use no outcome information.

| Check (no outcome information used) | Value | Note |
| --- | --- | --- |
| Primary population: stays / ICU hours | 2,911 / 316,655 | |
| Respiratory support flagged, % of hours: Part 1 rule | 55.6% | |
| Respiratory support flagged, % of hours: S13 | 33.6% | |
| Respiratory support flagged, % of hours: U1a (plan v1.1, 24-hour rule) | 29.8% | |
| Respiratory support flagged, % of hours: U1a-12h (plan v1.0, 12-hour rule) | 22.4% | |
| Hours flagged by U1a but not by S13 | 11 | S13’s definite invasive evidence excludes oxygen-therapy devices charted as invasive; U1a includes them |
| Hours flagged by U1a-12h but not by U1a (must be 0) | 0 | |
| Hours flagged by S13 but not by U1a | 12,067 | U1a counts labels within time periods; S13 counts them over the whole stay |
| Ventilator-setting records (excluding the two respiratory-rate labels): total | 37,764 | |
| Invasive ventilation periods (v1.1) | 5,772 | |
| Ventilator-setting records counted (v1.1) | 17,715 | |

| **Check (no outcome information used)** | **Value** | **Note** |
| --- | --- | --- |
| Not counted: no open period | 4,102 | |
| Not counted: >24 hours since last support record | 14 | |
| Not counted: interrupted by a non-invasive record | 51 | |
| Not counted: same minute as a conflict | 0 | |
| Not counted: stay has a non-invasive record (conservative exclusion) | 15,882 | |
| v1.0 (12-hour rule): counted / no definite invasive record within 12 h / interrupted by non-invasive record | 6,688 / 15,176 / 18 | |
| RR (patient) and Total RR labels: total / within a period (v1.1) / within a period (12-hour rule) | 99,124 / 34,417 / 16,916 | |
| Support hours added by respiratory-rate labels, v1.1 (must be 0) | 0 | |
| Support hours added by respiratory-rate labels, 12-hour rule (must be 0) | 0 | |
| Records used as period-ending boundaries | 47,947 | |
| Invasive and non-invasive records in the same minute: records / hours affected | 2,240 / 2,135 | |
| Stays in which ventilator-setting labels were not counted (non-invasive record present): stays / % | 361 / 12.4% | |
| ICU hours of these stays | 78,809 | |
| GCS not recorded, % of hours: 6-hour window, total-only entries not counted (Part 1 rule) | 15.7% | |
| GCS not recorded: 6-hour window, total-only entries counted | 14.1% | |
| GCS not recorded: 8-hour window, total-only entries not counted | 12.7% | |

| Check (no outcome information used) | Value | Note |
| --- | --- | --- |
| GCS not recorded: 8-hour window, total-only entries counted (U1) | 11.0% | |
| GCS not recorded: 12-hour window, total-only entries not counted | 8.5% | |
| GCS not recorded: 12-hour window, total-only entries counted (U1-GCS12) | 6.8% | |
| All six criteria met, % of hours: Part 1 rule | 24.6% | |
| All six criteria met: U1a | 38.3% | |
| All six criteria met: U1a-12h | 40.8% | |
| All six criteria met: U1 | 40.9% | |
| All six criteria met: U1-GCS12 | 43.4% | |
| Hourly rows (patient-hours) identical to Part 1 | Yes | Landmarks depend only on whether the patient is alive in the ICU, not on inputs |
| Columns used in Part 1 unchanged | Yes | |

### S16. Part 2 re-estimation, recalibration and results at 48 and 72 hours

Part 2 was a follow-up analysis designed after the Part 1 results had been seen. Candidates: U1a, respiratory correction only; U1, both input corrections with the frozen simulator unchanged; U2, U1 plus re-estimation of the two readiness-transition modules; U3, U2 plus re-estimation of the destination module and recalibration of the others. GBM-U1 is the frozen GBM with U1 inputs; GBM-local is GBM re-estimated in the same folds.

**Table S16a. Module actions by fold.**

| Fold | Candidate | Module | Events in rarest class | Action | Recalibration a and b |
| --- | --- | --- | --- | --- | --- |
| 1 | U2 | D3a readiness gained | 5,784 | re-estimated | — |
| 1 | U2 | D3b readiness lost | 4,860 | re-estimated | — |
| 1 | U3 | C1 destination | 439 | re-estimated | — |
| 1 | U3 | D1 ICU death | 204 | recalibrated | a = −1.50, b = 0.75 |
| 1 | U3 | D2-0 first condition state | 158 | recalibrated | state 0: a = −1.35, b = 0.74; state 1: a = −0.94, b = 0.85; state 2: a = −1.35, b = 0.47 |
| 1 | U3 | D2 from state 0 | 176 | recalibrated | state 1: a = 48.97, b = 26.51; state 2: a = 4.77, b = 2.15; state 3: a = 23.90, b = 11.11 |
| 1 | U3 | D2 from state 1 | 200 | recalibrated | state 0: a = 0.16, b = 0.93; state 2: a = −0.88, b = 0.62; state 3: a = −0.83, b = 0.48 |
| 1 | U3 | D2 from state 2 | 160 | recalibrated | state 0: a = −1.30, b = 0.49; state 1: a = −1.66, b = 0.42; state 3: a = −0.47, b = 0.72 |
| 1 | U3 | D2 from state 3 | 532 | recalibrated | state 0: a = 274.67, b = 80.79; state 1: a = 29.25, b = 9.25; state 2: a = 74.66, b = 22.16 |
| 1 | U3 | P1a direct discharge | 305 | recalibrated | a = −0.95, b = 0.30 |
| 1 | U3 | P1b post-exit outcomes | 52 | recalibrated | ICU readmission: a = −6.08, b = 0.19; in-hospital death: a = −1.55, b = 0.80; hospital discharge: a = −0.61, b = 0.74 |
| 2 | U2 | D3a readiness gained | 5,311 | re-estimated | — |
| 2 | U2 | D3b readiness lost | 4,460 | re-estimated | — |
| 2 | U3 | C1 destination | 436 | re-estimated | — |

| Fold | Candidate | Module | Events in rarest class | Action | Recalibration a and b |
| --- | --- | --- | --- | --- | --- |
| 2 | U3 | D1 ICU death | 186 | recalibrated | a = −1.21, b = 0.80 |
| 2 | U3 | D2-0 first condition state | 131 | recalibrated | state 0: a = −1.66, b = 0.63;<br>state 1: a = −1.15, b = 0.59;<br>state 2: a = −0.97, b = 0.61 |
| 2 | U3 | D2 from state 0 | 144 | recalibrated | state 1: a = 43.86, b = 23.85;<br>state 2: a = 2.42, b = 1.52;<br>state 3: a = 20.17, b = 9.46 |
| 2 | U3 | D2 from state 1 | 194 | recalibrated | state 0: a = 0.47, b = 1.16;<br>state 2: a = 0.66, b = 1.05;<br>state 3: a = −1.32, b = 0.34 |
| 2 | U3 | D2 from state 2 | 154 | recalibrated | state 0: a = −1.25, b = 0.56;<br>state 1: a = −1.21, b = 0.64;<br>state 3: a = −0.53, b = 0.74 |
| 2 | U3 | D2 from state 3 | 448 | recalibrated | state 0: a = 282.46, b = 83.08;<br>state 1: a = −0.35, b = 0.99;<br>state 2: a = 73.28, b = 21.78 |
| 2 | U3 | P1a direct discharge | 286 | recalibrated | a = −0.78, b = 0.36 |
| 2 | U3 | P1b post-exit outcomes | 48 | unchanged | — |
| 3 | U2 | D3a readiness gained | 5,042 | re-estimated | — |
| 3 | U2 | D3b readiness lost | 4,172 | re-estimated | — |
| 3 | U3 | C1 destination | 450 | re-estimated | — |
| 3 | U3 | D1 ICU death | 199 | recalibrated | a = −1.52, b = 0.76 |
| 3 | U3 | D2-0 first condition state | 162 | recalibrated | state 0: a = −1.47, b = 0.59;<br>state 1: a = −0.98, b = 0.64;<br>state 2: a = −1.07, b = 0.56 |
| 3 | U3 | D2 from state 0 | 170 | recalibrated | state 1: a = 46.65, b = 25.31;<br>state 2: a = 5.67, b = 2.42;<br>state 3: a = 33.03, b = 15.05 |

| Fold | Candidate | Module | Events in rarest class | Action | Recalibration a and b |
|---|---|---|---|---|---|
| 3 | U3 | D2 from state 1 | 206 | recalibrated | state 0: $a = 0.12$, $b = 0.97$; state 2: $a = -0.52$, $b = 0.76$; state 3: $a = -1.14$, $b = 0.42$ |
| 3 | U3 | D2 from state 2 | 166 | recalibrated | state 0: $a = -1.44$, $b = 0.45$; state 1: $a = -1.30$, $b = 0.55$; state 3: $a = -0.49$, $b = 0.79$ |
| 3 | U3 | D2 from state 3 | 519 | recalibrated | state 0: $a = 314.37$, $b = 92.30$; state 1: $a = 25.57$, $b = 8.20$; state 2: $a = 88.86$, $b = 26.19$ |
| 3 | U3 | P1a direct discharge | 258 | recalibrated | $a = -0.85$, $b = 0.40$ |
| 3 | U3 | P1b post-exit outcomes | 53 | recalibrated | ICU readmission: $a = -6.52$, $b = 0.12$; in-hospital death: $a = -1.15$, $b = 0.84$; hospital discharge: $a = -0.88$, $b = 0.68$ |
| 4 | U2 | D3a readiness gained | 5,244 | re-estimated | — |
| 4 | U2 | D3b readiness lost | 4,403 | re-estimated | — |
| 4 | U3 | C1 destination | 516 | re-estimated | — |
| 4 | U3 | D1 ICU death | 211 | recalibrated | $a = -1.21$, $b = 0.79$ |
| 4 | U3 | D2-0 first condition state | 163 | recalibrated | state 0: $a = -1.40$, $b = 0.67$; state 1: $a = -0.94$, $b = 0.75$; state 2: $a = -0.90$, $b = 0.60$ |
| 4 | U3 | D2 from state 0 | 179 | recalibrated | state 1: $a = 43.77$, $b = 23.82$; state 2: $a = 6.28$, $b = 2.57$; state 3: $a = 34.11$, $b = 15.52$ |
| 4 | U3 | D2 from state 1 | 188 | recalibrated | state 0: $a = 0.11$, $b = 0.97$; state 2: $a = -0.57$, $b = 0.76$; state 3: $a = -0.97$, $b = 0.56$ |
| 4 | U3 | D2 from state 2 | 161 | recalibrated | state 0: $a = -1.37$, $b = 0.47$; state 1: $a = -1.68$, $b = 0.41$; state 3: $a = -0.43$, $b = 0.78$ |

| Fold | Candidate | Module | Events in rarest class | Action | Recalibration a and b |
| --- | --- | --- | --- | --- | --- |
| 4 | U3 | D2 from state 3 | 435 | recalibrated | state 0: a = 293.14, b = 86.18; state 1: a = 5.51, b = 2.65; state 2: a = 81.93, b = 24.24 |
| 4 | U3 | P1a direct discharge | 332 | recalibrated | a = −0.50, b = 0.42 |
| 4 | U3 | P1b post-exit outcomes | 51 | recalibrated | ICU readmission: a = −5.39, b = 0.29; in-hospital death: a = −1.18, b = 0.82; hospital discharge: a = −0.61, b = 0.73 |
| 5 | U2 | D3a readiness gained | 6,043 | re-estimated | — |
| 5 | U2 | D3b readiness lost | 5,205 | re-estimated | — |
| 5 | U3 | C1 destination | 367 | re-estimated | — |
| 5 | U3 | D1 ICU death | 192 | recalibrated | a = −1.70, b = 0.73 |
| 5 | U3 | D2-0 first condition state | 155 | recalibrated | state 0: a = −1.43, b = 0.69; state 1: a = −0.83, b = 1.03; state 2: a = −1.08, b = 0.59 |
| 5 | U3 | D2 from state 0 | 163 | recalibrated | state 1: a = 42.11, b = 22.96; state 2: a = 6.24, b = 2.57; state 3: a = 31.33, b = 14.29 |
| 5 | U3 | D2 from state 1 | 196 | recalibrated | state 0: a = 0.06, b = 0.96; state 2: a = −0.22, b = 0.84; state 3: a = −1.27, b = 0.34 |
| 5 | U3 | D2 from state 2 | 159 | recalibrated | state 0: a = −1.29, b = 0.51; state 1: a = −1.89, b = 0.31; state 3: a = −0.47, b = 0.68 |
| 5 | U3 | D2 from state 3 | 530 | recalibrated | state 0: a = 296.07, b = 87.02; state 1: a = 17.68, b = 6.01; state 2: a = 74.02, b = 21.98 |
| 5 | U3 | P1a direct discharge | 291 | recalibrated | a = −0.76, b = 0.39 |
| 5 | U3 | P1b post-exit | 52 | recalibrated | ICU readmission: a = −5.94, |

| Fold | Candidate | Module | Events in rarest class | Action | Recalibration a and b |
| --- | --- | --- | --- | --- | --- |
| | | outcomes | | | b = 0.21; in-hospital death: a = −1.43, b = 0.78; hospital discharge: a = −0.51, b = 0.76 |

**Table S16b. Performance by horizon.**

| Model | 24 h: Brier / slope / C | 48 h: Brier / slope / C | 72 h: Brier / slope / C | 24-h exit bias |
| --- | --- | --- | --- | --- |
| Original simulator (Part 1 inputs) | 0.1591 / 0.72 / 0.671 | 0.2281 / 0.85 / 0.670 | 0.2254 / 1.05 / 0.694 | −0.048 |
| Original GBM | 0.1587 / 0.58 / 0.690 | 0.2304 / 0.61 / 0.687 | 0.2305 / 0.67 / 0.710 | −0.050 |
| U1a | 0.1505 / 0.91 / 0.718 | 0.2160 / 0.95 / 0.698 | 0.2151 / 1.11 / 0.716 | −0.017 |
| U1a-12h | 0.1508 / 0.91 / 0.716 | 0.2163 / 0.96 / 0.696 | 0.2154 / 1.12 / 0.713 | −0.015 |
| U1 | 0.1486 / 0.96 / 0.730 | 0.2135 / 0.98 / 0.705 | 0.2134 / 1.12 / 0.719 | −0.009 |
| GBM-U1 | 0.1424 / 0.87 / 0.763 | 0.2022 / 0.84 / 0.740 | 0.2011 / 0.86 / 0.753 | +0.008 |
| U1-GCS12 | 0.1481 / 0.97 / 0.732 | 0.2129 / 0.97 / 0.706 | 0.2130 / 1.11 / 0.720 | −0.006 |
| U2 | 0.1479 / 0.96 / 0.732 | 0.2142 / 0.96 / 0.706 | 0.2149 / 1.08 / 0.722 | −0.016 |
| U3 | 0.1467 / 1.08 / 0.743 | 0.2098 / 1.09 / 0.719 | 0.2101 / 1.23 / 0.732 | −0.006 |
| GBM-local | 0.1376 / 0.92 / 0.778 | 0.1975 / 0.87 / 0.753 | 0.1971 / 0.88 / 0.763 | +0.006 |

**Table S16c. All Part 2 comparisons (24-hour live ICU exit).**

| Type | Comparison | Brier, first | Brier, second | Difference (95% CI) | Conclusion |
| --- | --- | --- | --- | --- | --- |
| Primary | U3 − GBM-local | 0.1467 | 0.1376 | +0.0091 (+0.0062 to +0.0127) | First worse |
| Key secondary | U1 − original simulator | 0.1486 | 0.1591 | −0.0105 (−0.0182 to −0.0047) | First better |
| Stepwise (descriptive) | U1a − original simulator | 0.1505 | 0.1591 | −0.0086 (−0.0152 to −0.0035) | First better |
| Stepwise (descriptive) | U1 − U1a | 0.1486 | 0.1505 | −0.0019 (−0.0033 to −0.0009) | First better |
| Stepwise (descriptive) | U2 − U1 | 0.1479 | 0.1486 | −0.0007 (−0.0011 to −0.0002) | First better |
| Stepwise (descriptive) | U3 − U2 | 0.1467 | 0.1479 | −0.0013 (−0.0048 to +0.0018) | No clear difference |
| Stepwise (descriptive) | U3 − original simulator | 0.1467 | 0.1591 | −0.0124 (−0.0231 to −0.0048) | First better |
| Direct model | GBM-U1 − GBM | 0.1424 | 0.1587 | −0.0163 (−0.0273 to −0.0077) | First better |
| Direct model | GBM-local − GBM | 0.1376 | 0.1587 | −0.0211 (−0.0346 to −0.0111) | First better |
| Reference | U1 − GBM-U1 | 0.1486 | 0.1424 | +0.0062 (+0.0029 to +0.0100) | First worse |
| Sensitivity | U1a-12h − original simulator | 0.1508 | 0.1591 | −0.0082 (−0.0148 to −0.0032) | First better |
| Sensitivity | U1a-12h − U1a | 0.1508 | 0.1505 | +0.0003 (+0.00004 to | First worse |

| Type | Comparison | Brier, first | Brier, second | Difference (95% CI) | Conclusion |
|---|---|---|---|---|---|
| | | | | +0.0007) | |
| Sensitivity | U1-GCS12 − original simulator | 0.1481 | 0.1591 | −0.0109 (−0.0188 to −0.0051) | First better |
| Sensitivity | U1-GCS12 − U1 | 0.1481 | 0.1486 | −0.0004 (−0.0010 to +0.0001) | No clear difference |

Differences between consecutive candidates are descriptive and are not interpreted as the effect of each step.

**Table S16d. First meeting the readiness criteria from ICU admission: records and simulation.**

| Input rules / model | Records: first met by 24 / 48 / 72 h (%) | Simulated: first met by 24 / 48 / 72 h (%) |
|---|---|---|
| U1a | 39.5 / 58.6 / 64.2 | 50.2 / 71.8 / 77.9 |
| U1a-12h | 40.0 / 60.4 / 66.7 | 50.2 / 71.8 / 77.9 |
| U1 | 46.3 / 66.2 / 71.6 | 50.5 / 72.0 / 78.1 |
| U1-GCS12 | 46.9 / 67.1 / 72.2 | 50.6 / 72.1 / 78.1 |
| U2 | 46.3 / 66.2 / 71.6 | 47.0 / 68.9 / 75.3 |
| U3 | 46.3 / 66.2 / 71.6 | 49.4 / 72.9 / 79.4 |

The record values change with the input rules because the rules change how the criteria are derived from the records; the simulated values change only when the models change.

---

### S18. Part 3 results for every training point

Part 3 was a follow-up analysis designed after Parts 1 and 2. All points were evaluated in the same held-out eICU hospitals (8,245 patient-landmarks; 8,155 for S-a). R0 retrains the development data with the development procedure and is the reference for all Part 3 comparisons. In group 3, one module in one fold kept the R0 parameters (S19).

**Table S18a. 24-hour live ICU exit.**

| Training point | MIMIC-IV patients | eICU patients (mean per fold) | eICU hospitals (mean per fold) | Simulator Brier | Simulator slope | Simulator C | GBM Brier | GBM slope | GBM C |
|---|---|---|---|---|---|---|---|---|---|
| R0: development data, retrained | 3,131 | 0 | 0.0 | 0.1486 | 0.96 | 0.730 | 0.1424 | 0.87 | 0.763 |
| Group 1: 25% of development patients | 783 | 0 | 0.0 | 0.1479 | 0.98 | 0.733 | 0.1476 | 0.71 | 0.751 |
| Group 1: 50% | 1,566 | 0 | 0.0 | 0.1481 | 1.01 | 0.733 | 0.1444 | 0.83 | 0.759 |
| Group 2a: + 25% of eICU hospitals | 3,131 | 613 | 7.8 | 0.1473 | 1.06 | 0.736 | 0.1403 | 0.92 | 0.772 |
| Group 2a: + 50% | 3,131 | 1,071 | 14.8 | 0.1461 | 1.10 | 0.742 | 0.1391 | 0.94 | 0.775 |
| Group 2a: + 75% | 3,131 | 1,594 | 21.8 | 0.1455 | 1.12 | 0.745 | 0.1383 | 0.97 | 0.777 |
| Group 2a: + 100% (all data) | 3,131 | 2,329 | 28.8 | 0.1456 | 1.13 | 0.744 | 0.1373 | 1.00 | 0.780 |
| Group 2b: + 25% of patients in all hospitals | 3,131 | 591 | 28.8 | 0.1470 | 1.06 | 0.738 | 0.1403 | 0.92 | 0.770 |
| Group 2b: + 50% | 3,131 | 1,171 | 28.8 | 0.1464 | 1.10 | 0.741 | 0.1389 | 0.96 | 0.774 |
| Group 2b: + 75% | 3,131 | 1,758 | 28.8 | 0.1458 | 1.12 | 0.744 | 0.1379 | 0.98 | 0.777 |
| Group 3: mainly eICU | 0 | 2,329 | 28.8 | 0.1465 | 1.10 | 0.745 | 0.1376 | 0.92 | 0.778 |
| S-a: without the hospital lacking usable GCS values | 3,131 | 2,301 | 28.0 | 0.1453 | 1.14 | 0.747 | 0.1372 | 0.99 | 0.780 |
| R0 under S-b clock offsets | 3,131 | 0 | 0.0 | 0.1486 | 0.96 | 0.730 | 0.1423 | 0.87 | 0.763 |
| S-b: clock offset −8 in eight hospitals, all data | 3,131 | 2,329 | 28.8 | 0.1457 | 1.13 | 0.745 | 0.1374 | 0.99 | 0.780 |

#### Table S18b. 48-hour live ICU exit.

| Training point | MIMIC-IV patients | eICU patients (mean per fold) | eICU hospitals (mean per fold) | Simulator Brier | Simulator slope | Simulator C | GBM Brier | GBM slope | GBM C |
| --- | --- | --- | --- | --- | --- | --- | --- | --- | --- |
| R0: development data, retrained | 3,131 | 0 | 0.0 | 0.2135 | 0.98 | 0.705 | 0.2022 | 0.84 | 0.740 |
| Group 1: 25% of development patients | 783 | 0 | 0.0 | 0.2124 | 1.01 | 0.708 | 0.2123 | 0.64 | 0.721 |
| Group 1: 50% | 1,566 | 0 | 0.0 | 0.2130 | 1.03 | 0.706 | 0.2076 | 0.76 | 0.726 |
| Group 2a: + 25% of eICU hospitals | 3,131 | 613 | 7.8 | 0.2116 | 1.07 | 0.712 | 0.1999 | 0.89 | 0.746 |
| Group 2a: + 50% | 3,131 | 1,071 | 14.8 | 0.2108 | 1.10 | 0.714 | 0.1988 | 0.91 | 0.748 |
| Group 2a: + 75% | 3,131 | 1,594 | 21.8 | 0.2098 | 1.11 | 0.716 | 0.1982 | 0.93 | 0.750 |
| Group 2a: + 100% (all data) | 3,131 | 2,329 | 28.8 | 0.2098 | 1.12 | 0.718 | 0.1968 | 0.96 | 0.753 |
| Group 2b: + 25% of patients in all hospitals | 3,131 | 591 | 28.8 | 0.2114 | 1.07 | 0.711 | 0.2004 | 0.87 | 0.744 |
| Group 2b: + 50% | 3,131 | 1,171 | 28.8 | 0.2107 | 1.10 | 0.715 | 0.1988 | 0.91 | 0.748 |
| Group 2b: + 75% | 3,131 | 1,758 | 28.8 | 0.2101 | 1.13 | 0.718 | 0.1975 | 0.94 | 0.751 |
| Group 3: mainly eICU | 0 | 2,329 | 28.8 | 0.2092 | 1.12 | 0.724 | 0.1975 | 0.87 | 0.753 |
| S-a: without the hospital lacking usable GCS values | 3,131 | 2,301 | 28.0 | 0.2092 | 1.14 | 0.721 | 0.1968 | 0.95 | 0.754 |
| R0 under S-b clock offsets | 3,131 | 0 | 0.0 | 0.2136 | 0.97 | 0.704 | 0.2023 | 0.84 | 0.740 |
| S-b: clock offset −8 in eight hospitals, all data | 3,131 | 2,329 | 28.8 | 0.2097 | 1.13 | 0.719 | 0.1972 | 0.95 | 0.752 |

#### Table S18c. 72-hour live ICU exit.

| Training point | MIMIC-IV patients | eICU patients (mean per fold) | eICU hospitals (mean per fold) | Simulator Brier | Simulator slope | Simulator C | GBM Brier | GBM slope | GBM C |
| --- | --- | --- | --- | --- | --- | --- | --- | --- | --- |
| R0: development data, retrained | 3,131 | 0 | 0.0 | 0.2134 | 1.12 | 0.720 | 0.2011 | 0.86 | 0.753 |
| Group 1: 25% of development patients | 783 | 0 | 0.0 | 0.2125 | 1.16 | 0.724 | 0.2129 | 0.63 | 0.731 |
| Group 1: 50% | 1,566 | 0 | 0.0 | 0.2135 | 1.17 | 0.720 | 0.2073 | 0.77 | 0.736 |
| Group 2a: + 25% of eICU hospitals | 3,131 | 613 | 7.8 | 0.2114 | 1.22 | 0.729 | 0.1990 | 0.89 | 0.758 |
| Group 2a: + 50% | 3,131 | 1,071 | 14.8 | 0.2109 | 1.25 | 0.732 | 0.1979 | 0.92 | 0.760 |
| Group 2a: + 75% | 3,131 | 1,594 | 21.8 | 0.2099 | 1.26 | 0.734 | 0.1972 | 0.94 | 0.762 |
| Group 2a: + 100% (all data) | 3,131 | 2,329 | 28.8 | 0.2100 | 1.27 | 0.735 | 0.1957 | 0.97 | 0.766 |
| Group 2b: + 25% of patients in all hospitals | 3,131 | 591 | 28.8 | 0.2116 | 1.21 | 0.728 | 0.1993 | 0.88 | 0.757 |
| Group 2b: + 50% | 3,131 | 1,171 | 28.8 | 0.2108 | 1.24 | 0.732 | 0.1980 | 0.92 | 0.760 |
| Group 2b: + 75% | 3,131 | 1,758 | 28.8 | 0.2104 | 1.28 | 0.734 | 0.1967 | 0.94 | 0.763 |
| Group 3: mainly eICU | 0 | 2,329 | 28.8 | 0.2089 | 1.29 | 0.737 | 0.1971 | 0.88 | 0.763 |
| S-a: without the hospital lacking usable GCS values | 3,131 | 2,301 | 28.0 | 0.2094 | 1.29 | 0.737 | 0.1958 | 0.96 | 0.766 |
| R0 under S-b clock offsets | 3,131 | 0 | 0.0 | 0.2135 | 1.12 | 0.719 | 0.2011 | 0.86 | 0.753 |
| S-b: clock offset −8 in eight hospitals, all data | 3,131 | 2,329 | 28.8 | 0.2097 | 1.29 | 0.737 | 0.1958 | 0.96 | 0.765 |

**Table S18d. All Part 3 comparisons.**

| Comparison | Patient-landmarks | Difference in 24-h Brier (95% CI) | Conclusion |
| --- | --- | --- | --- |
| Primary 1: simulator, all data − simulator, R0 | 8,245 | −0.0029 (−0.0045 to −0.0017) | First better |

| Comparison | Patient-landmarks | Difference in 24-h Brier (95% CI) | Conclusion |
| --- | --- | --- | --- |
| Primary 2: simulator, all data − GBM, all data | 8,245 | +0.0084 (+0.0053 to +0.0121) | First worse |
| Key secondary: Δ = (simulator, all − R0) − (GBM, all − R0) | 8,245 | +0.0022 (+0.0012 to +0.0031) | GBM gained more |
| Simulator, group 2a − 2b at 25% | 8,245 | +0.0003 (−0.0001 to +0.0008) | No clear difference |
| GBM, group 2a − 2b at 25% | 8,245 | −0.0001 (−0.0009 to +0.0009) | No clear difference |
| Simulator, group 2a − 2b at 50% | 8,245 | −0.0003 (−0.0007 to +0.0002) | No clear difference |
| GBM, group 2a − 2b at 50% | 8,245 | +0.0003 (−0.0004 to +0.0011) | No clear difference |
| Simulator, group 2a − 2b at 75% | 8,245 | −0.0003 (−0.0006 to −0.00003) | First better |
| GBM, group 2a − 2b at 75% | 8,245 | +0.0004 (−0.0002 to +0.0012) | No clear difference |
| Simulator, group 3 − group 2a 100% | 8,245 | +0.0008 (−0.0015 to +0.0034) | No clear difference |
| Simulator, group 1 50% − 25% | 8,245 | +0.0002 (−0.0001 to +0.0005) | No clear difference |
| Simulator, R0 − group 1 50% | 8,245 | +0.0005 (+0.0001 to +0.0008) | First worse |
| GBM, group 3 − group 2a 100% | 8,245 | +0.0003 (−0.0021 to +0.0031) | No clear difference |
| GBM, group 1 50% − 25% | 8,245 | −0.0032 (−0.0048 to −0.0018) | First better |
| GBM, R0 − group 1 50% | 8,245 | −0.0020 (−0.0028 to −0.0010) | First better |
| Reference: simulator R0 − frozen simulator with U1 inputs | 8,245 | −0.00002 (−0.00004 to +0.00000) | No clear difference |
| Reference: GBM R0 − GBM-U1 | 8,245 | +0.0000 (+0.0000 to +0.0000) | No clear difference |

| Comparison | Patient-landmarks | Difference in 24-h Brier (95% CI) | Conclusion |
| --- | --- | --- | --- |
| S-a: simulator, all data − R0 | 8,155 | −0.0029 (−0.0046 to −0.0017) | First better |
| S-a: simulator − GBM, all data | 8,155 | +0.0082 (+0.0053 to +0.0119) | First worse |
| S-a: Δ | 8,155 | +0.0021 (+0.0012 to +0.0029) | GBM gained more |
| S-b: simulator, all data − R0 | 8,245 | −0.0030 (−0.0045 to −0.0017) | First better |
| S-b: simulator − GBM, all data | 8,245 | +0.0083 (+0.0051 to +0.0120) | First worse |
| S-b: Δ | 8,245 | +0.0019 (+0.0009 to +0.0028) | GBM gained more |

Δ = (simulator, all data − simulator, R0) − (GBM, all data − GBM, R0); Δ > 0 means GBM gained more. The two reference rows confirm that R0 reproduced the Part 2 starting point (U1).

**Table S18e. Simulated paths from ICU admission (2,911 stays).**

| Training point | ICU stays | First met criteria by 24 / 48 / 72 h (%) | Exits 19:00–07:00 (%) | ICU death (%) |
| --- | --- | --- | --- | --- |
| Records (U1 inputs) | — | 46.3 / 66.2 / 71.6 | 26.5 | — |
| R0: development data, retrained | 2,911 | 50.5 / 72.1 / 78.1 | 48.4 | 11.7 |
| Group 1: 25% of development patients | 2,911 | 49.5 / 71.4 / 77.9 | 48.5 | 13.0 |
| Group 1: 50% | 2,911 | 50.6 / 72.6 / 78.6 | 48.3 | 12.2 |
| Group 2a: + 25% of eICU hospitals | 2,911 | 50.0 / 72.0 / 78.2 | 45.9 | 11.4 |
| Group 2a: + 50% | 2,911 | 48.8 / 71.2 / 77.5 | 44.7 | 11.5 |
| Group 2a: + 75% | 2,911 | 48.6 / 71.3 / 77.6 | 43.4 | 10.9 |

| Training point | ICU stays | First met criteria by 24 / 48 / 72 h (%) | Exits 19:00–07:00 (%) | ICU death (%) |
|---|---|---|---|---|
| Group 2a: + 100% (all data) | 2,911 | 49.3 / 72.2 / 78.4 | 41.5 | 10.9 |
| Group 2b: + 25% of patients in all hospitals | 2,911 | 50.2 / 72.3 / 78.3 | 45.6 | 11.6 |
| Group 2b: + 50% | 2,911 | 49.5 / 72.3 / 78.4 | 44.2 | 11.2 |
| Group 2b: + 75% | 2,911 | 49.3 / 72.1 / 78.3 | 43.0 | 11.0 |
| Group 3: mainly eICU | 2,911 | 49.1 / 72.8 / 79.1 | 31.6 | 8.3 |
| S-a: without the hospital lacking usable GCS values | 2,876 | 49.9 / 72.8 / 79.0 | 42.0 | 10.8 |
| R0 under S-b clock offsets | 2,911 | 50.5 / 72.0 / 78.1 | 48.4 | 11.7 |
| S-b: clock offset −8 in eight hospitals, all data | 2,911 | 49.3 / 72.2 / 78.4 | 41.7 | 10.9 |

Night exits and ICU deaths are shares of simulated paths; the recorded share of exits at night was 26.5%.

---

### S19. Part 3 training sets and inherited modules

**Table S19a. Training sets by point and fold.**

| Training point | Fold | MIMIC-IV patients | eICU patients | eICU hospitals | Age, median (IQR) | Ischaemic / ICH / SAH (%) | Neuro ICU (%) | eICU patients per hospital, median (range) |
|---|---|---|---|---|---|---|---|---|
| R0: development data, retrained | all | 3,131 | 0 | 0 | 69 (56–80) | 49.6 / 34.0 / 16.4 | 7.9 | — |
| Group 1: 25% of development patients | all | 783 | 0 | 0 | 68 (56–80) | 49.3 / 34.1 / 16.6 | 8.4 | — |
| Group 1: 50% | all | 1,566 | 0 | 0 | 69 (56–81) | 50.4 / 33.1 / 16.5 | 8.0 | — |
| Group 2a: + 25% of eICU hospitals | 1 | 3,131 | 1,056 | 8 | 69 (57–80) | 51.6 / 33.6 / 14.8 | 22.6 | 104 (19–309) |
| Group 2a: + 25% of eICU hospitals | 2 | 3,131 | 467 | 7 | 68 (56–80) | 50.3 / 34.0 / 15.8 | 10.8 | 30 (13–146) |

| Training point | Fold | MIMIC-IV patients | eICU patients | eICU hospitals | Age, median (IQR) | Ischaemic / ICH / SAH (%) | Neuro ICU (%) | eICU patients per hospital, median (range) |
|---|---|---|---|---|---|---|---|---|
| Group 2a: + 25% of eICU hospitals | 3 | 3,131 | 610 | 8 | 69 (56–80) | 51.5 / 33.3 / 15.2 | 11.5 | 56 (10–191) |
| Group 2a: + 25% of eICU hospitals | 4 | 3,131 | 433 | 8 | 69 (56–80) | 50.2 / 34.5 / 15.3 | 10.9 | 44 (13–146) |
| Group 2a: + 25% of eICU hospitals | 5 | 3,131 | 500 | 8 | 69 (56–80) | 51.5 / 33.3 / 15.2 | 10.0 | 35 (10–191) |
| Group 2a: + 50% | 1 | 3,131 | 1,347 | 15 | 69 (56–80) | 51.8 / 33.9 / 14.3 | 24.3 | 52 (10–309) |
| Group 2a: + 50% | 2 | 3,131 | 933 | 14 | 68 (56–80) | 50.5 / 34.2 / 15.3 | 15.6 | 32 (13–182) |
| Group 2a: + 50% | 3 | 3,131 | 914 | 15 | 68 (56–80) | 51.9 / 33.4 / 14.8 | 14.1 | 24 (10–191) |
| Group 2a: + 50% | 4 | 3,131 | 1,107 | 15 | 69 (56–80) | 51.8 / 33.7 / 14.4 | 10.2 | 52 (10–299) |
| Group 2a: + 50% | 5 | 3,131 | 1,052 | 15 | 69 (56–80) | 52.5 / 33.0 / 14.4 | 13.7 | 47 (10–191) |
| Group 2a: + 75% | 1 | 3,131 | 1,826 | 22 | 69 (57–80) | 52.0 / 34.3 / 13.7 | 26.1 | 57 (10–309) |
| Group 2a: + 75% | 2 | 3,131 | 1,457 | 21 | 69 (56–80) | 51.3 / 34.2 / 14.5 | 17.8 | 52 (12–191) |
| Group 2a: + 75% | 3 | 3,131 | 1,625 | 22 | 69 (57–80) | 53.1 / 33.5 / 13.4 | 14.7 | 44 (10–299) |
| Group 2a: + 75% | 4 | 3,131 | 1,649 | 22 | 69 (56–79) | 52.4 / 33.7 / 13.9 | 17.0 | 52 (10–299) |
| Group 2a: + 75% | 5 | 3,131 | 1,415 | 22 | 69 (57–80) | 52.8 / 33.2 / 14.1 | 15.0 | 50 (10–191) |
| Group 2a: + 100% (all data) | 1 | 3,131 | 2,393 | 29 | 69 (57–80) | 52.9 / 34.0 / 13.1 | 24.3 | 52 (10–309) |
| Group 2a: + 100% (all data) | 2 | 3,131 | 2,228 | 28 | 69 (56–80) | 52.0 / 33.8 / 14.1 | 25.7 | 52 (10–309) |
| Group 2a: + 100% (all data) | 3 | 3,131 | 2,310 | 29 | 69 (56–80) | 53.9 / 33.0 / 13.1 | 20.0 | 52 (10–299) |
| Group 2a: + 100% (all data) | 4 | 3,131 | 2,377 | 29 | 69 (56–80) | 53.2 / 33.3 / 13.5 | 24.1 | 52 (10–309) |
| Group 2a: + 100% (all data) | 5 | 3,131 | 2,336 | 29 | 69 (57–80) | 53.8 / 32.5 / 13.7 | 21.0 | 52 (10–309) |
| Group 2b: + 25% of patients in all hospitals | 1 | 3,131 | 608 | 29 | 69 (56–80) | 50.8 / 34.2 / 15.0 | 14.1 | 13 (3–78) |
| Group 2b: + 25% of patients in all hospitals | 2 | 3,131 | 566 | 28 | 69 (56–80) | 50.2 / 34.2 / 15.6 | 14.4 | 13 (3–78) |

| Training point | Fold | MIMIC-IV patients | eICU patients | eICU hospitals | Age, median (IQR) | Ischaemic / ICH / SAH (%) | Neuro ICU (%) | eICU patients per hospital, median (range) |
| --- | --- | --- | --- | --- | --- | --- | --- | --- |
| Group 2b: + 25% of patients in all hospitals | 3 | 3,131 | 586 | 29 | 69 (56–80) | 51.5 / 33.1 / 15.4 | 12.3 | 13 (3–75) |
| Group 2b: + 25% of patients in all hospitals | 4 | 3,131 | 602 | 29 | 69 (56–80) | 51.0 / 33.6 / 15.4 | 14.1 | 13 (3–78) |
| Group 2b: + 25% of patients in all hospitals | 5 | 3,131 | 594 | 29 | 69 (56–80) | 51.0 / 33.4 / 15.6 | 12.7 | 13 (3–78) |
| Group 2b: + 50% | 1 | 3,131 | 1,204 | 29 | 69 (56–80) | 52.0 / 33.8 / 14.2 | 18.4 | 26 (5–155) |
| Group 2b: + 50% | 2 | 3,131 | 1,120 | 28 | 69 (56–80) | 51.1 / 33.9 / 15.0 | 18.8 | 26 (5–155) |
| Group 2b: + 50% | 3 | 3,131 | 1,161 | 29 | 69 (56–80) | 52.6 / 33.0 / 14.4 | 15.4 | 26 (5–150) |
| Group 2b: + 50% | 4 | 3,131 | 1,195 | 29 | 69 (56–80) | 51.5 / 34.0 / 14.5 | 18.5 | 26 (5–155) |
| Group 2b: + 50% | 5 | 3,131 | 1,176 | 29 | 69 (56–80) | 52.5 / 32.9 / 14.6 | 16.2 | 26 (5–155) |
| Group 2b: + 75% | 1 | 3,131 | 1,807 | 29 | 69 (57–80) | 52.6 / 34.1 / 13.3 | 21.9 | 39 (8–232) |
| Group 2b: + 75% | 2 | 3,131 | 1,681 | 28 | 69 (56–80) | 51.5 / 33.9 / 14.5 | 22.7 | 39 (8–232) |
| Group 2b: + 75% | 3 | 3,131 | 1,744 | 29 | 69 (56–80) | 53.3 / 33.1 / 13.6 | 17.9 | 39 (8–225) |
| Group 2b: + 75% | 4 | 3,131 | 1,795 | 29 | 69 (56–80) | 52.6 / 33.6 / 13.8 | 21.8 | 39 (8–232) |
| Group 2b: + 75% | 5 | 3,131 | 1,765 | 29 | 69 (56–80) | 53.1 / 32.7 / 14.2 | 19.0 | 39 (8–232) |
| Group 3: mainly eICU | 1 | 0 | 2,393 | 29 | 69 (58–79) | 57.2 / 33.9 / 8.9 | 45.7 | 52 (10–309) |
| Group 3: mainly eICU | 2 | 0 | 2,228 | 28 | 68 (56–79) | 55.4 / 33.5 / 11.0 | 50.8 | 52 (10–309) |
| Group 3: mainly eICU | 3 | 0 | 2,310 | 29 | 68 (57–79) | 59.6 / 31.6 / 8.8 | 36.5 | 52 (10–299) |
| Group 3: mainly eICU | 4 | 0 | 2,377 | 29 | 68 (56–79) | 57.8 / 32.4 / 9.7 | 45.5 | 52 (10–309) |
| Group 3: mainly eICU | 5 | 0 | 2,336 | 29 | 68 (57–79) | 59.3 / 30.5 / 10.2 | 38.7 | 52 (10–309) |
| S-a: without the hospital lacking usable GCS values | 1 | 3,131 | 2,358 | 28 | 69 (57–80) | 53.0 / 33.8 / 13.2 | 24.4 | 57 (10–309) |
| S-a: without the | 2 | 3,131 | 2,193 | 27 | 69 (56–80) | 52.1 / 33.7 / | 25.9 | 52 (10–309) |

| Training point | Fold | MIMIC-IV patients | eICU patients | eICU hospitals | Age, median (IQR) | Ischaemic / ICH / SAH (%) | Neuro ICU (%) | eICU patients per hospital, median (range) |
|---|---|---|---|---|---|---|---|---|
| hospital lacking usable GCS values | | | | | | 14.2 | | |
| S-a: without the hospital lacking usable GCS values | 3 | 3,131 | 2,310 | 29 | 69 (56–80) | 53.9 / 33.0 / 13.1 | 20.0 | 52 (10–299) |
| S-a: without the hospital lacking usable GCS values | 4 | 3,131 | 2,342 | 28 | 69 (56–80) | 53.2 / 33.2 / 13.6 | 24.3 | 52 (10–309) |
| S-a: without the hospital lacking usable GCS values | 5 | 3,131 | 2,301 | 28 | 69 (57–80) | 53.8 / 32.4 / 13.8 | 21.2 | 57 (10–309) |
| S-b: clock offset −8 in eight hospitals, all data | 1 | 3,131 | 2,393 | 29 | 69 (57–80) | 52.9 / 34.0 / 13.1 | 24.3 | 52 (10–309) |
| S-b: clock offset −8 in eight hospitals, all data | 2 | 3,131 | 2,228 | 28 | 69 (56–80) | 52.0 / 33.8 / 14.1 | 25.7 | 52 (10–309) |
| S-b: clock offset −8 in eight hospitals, all data | 3 | 3,131 | 2,310 | 29 | 69 (56–80) | 53.9 / 33.0 / 13.1 | 20.0 | 52 (10–299) |
| S-b: clock offset −8 in eight hospitals, all data | 4 | 3,131 | 2,377 | 29 | 69 (56–80) | 53.2 / 33.3 / 13.5 | 24.1 | 52 (10–309) |
| S-b: clock offset −8 in eight hospitals, all data | 5 | 3,131 | 2,336 | 29 | 69 (57–80) | 53.8 / 32.5 / 13.7 | 21.0 | 52 (10–309) |

**Table S19b. Modules that kept earlier parameters because the rarest outcome had fewer than 50 events.** Of 583 module fits, 6 kept earlier parameters, exactly as expected before training.

| Training point | Fold | Module | Events in rarest class | Parameters taken from |
|---|---|---|---|---|
| Group 1: 25% of development patients | all | D2 from state 0 | 46 | R0 |
| Group 1: 25% of development patients | all | D2 from state 2 | 47 | R0 |
| Group 1: 25% of development patients | all | C1 destination | 26 | R0 |
| Group 1: 25% of | all | P1a direct | 37 | R0 |

| Training point | Fold | Module | Events in rarest class | Parameters taken from |
| --- | --- | --- | --- | --- |
| development patients | | discharge | | |
| Group 1: 25% of development patients | all | P1b post-exit outcomes | 24 | R0 |
| Group 3: mainly eICU | 2 | P1b post-exit outcomes | 48 | R0 |

**Table S19c. Reproduction of the frozen modules by the R0 retraining (MIMIC-IV temporal validation set).**

| Module | Algorithm | Largest parameter difference | Test rows | Largest prediction difference | Pass |
| --- | --- | --- | --- | --- | --- |
| D1 ICU death | L1 | 0.00e+00 | 240,471 | 0.0e+00 | Yes |
| D2-0 first condition state | L1 | 0.00e+00 | 1,713 | 0.0e+00 | Yes |
| D2 from state 0 | L2 | 3.21e-04 | 6,130 | 8.2e-06 | Yes |
| D2 from state 1 | L3 | byte-identical | 4,990 | 0.0e+00 | Yes |
| D2 from state 2 | L1 | 0.00e+00 | 3,389 | 0.0e+00 | Yes |
| D2 from state 3 | L2 | 9.03e-04 | 22,846 | 2.5e-05 | Yes |
| D3a readiness gained | L3 | byte-identical | 106,834 | 0.0e+00 | Yes |
| D3b readiness lost | L3 | byte-identical | 131,923 | 0.0e+00 | Yes |
| C1 destination | L1 | 0.00e+00 | 240,289 | 0.0e+00 | Yes |
| P1a direct discharge | L1 | 0.00e+00 | 1,509 | 0.0e+00 | Yes |
| P1b post-exit outcomes | L3 | byte-identical | 58,108 | 0.0e+00 | Yes |
| GBM (direct model) | L3 | byte-identical | — | — | Yes |

The two elastic-net modules differ slightly because the solver is not seeded (S6); the largest prediction difference was below the pre-specified tolerance of $10^{-4}$.
