## Supplementary Material 2: locked documents, English translations (S2, S5, S14, S17) for "Where does a stroke ICU trajectory simulator lose accuracy in other hospitals?"

This file contains English translations of the four documents locked before the corresponding analyses were run: the input-mapping table (S2), the statistical analysis plan (S5), the Part 2 analysis plan with its amendment record and boundary device list (S14), and the Part 3 analysis plan with the Part 3a input check (S17). The Chinese originals are the locked versions and will be deposited in the code repository.

**Contents**


S2. eICU → frozen simulator input-mapping table, version 1.0 (locked) ... 1
S5. Multicentre external validation of a stroke ICU trajectory simulator · Statistical analysis plan, version 1.0 (locked) ... 22
S14. Part 2: model updating based on error diagnosis · Supplementary analysis plan, version 1.1 (locked), with amendment record and the frozen list of non-invasive boundary devices ... 38
S17. Part 3: does more data make the models more accurate? · Supplementary analysis plan, version 1.0 (locked), with the outcome-blind input check (Part 3a) ... 51


### S2. eICU → frozen simulator input-mapping table, version 1.0 (locked)

*English translation of the locked Chinese document eICU 到冻结模型输入映射表_v1.0.md (locked 11 November 2026). The Chinese original is the locked version; this translation adds nothing and changes nothing. File and code names are given as in the original and refer to the project repository. “Paper 2” is our earlier eICU study of condition states; “Paper 4” is the development study of the simulator; “Paper 1” is the study that built the hidden Markov model.*

11 November 2026 · Ping Lei · **Locked on 11 November 2026**

**Rule for changes after locking**: this table is revised only if a problem is found that would cause data leakage, an outcome-definition error, selection bias or time leakage, and the revision states its effect, reason and version. All other problems are recorded in the implementation log and the limitations, and this table is not changed. At locking, no eICU outcome, condition state or readiness status had been computed.

**Purpose**: before running the frozen simulator of Paper 4 (configuration A, 09_icu_simulator/simulator/work/frozen/) unchanged in eICU-CRD 2.0, to fix once and for all how every model input, every outcome and censoring are obtained in eICU. This is the “pre-specified data mapping” referred to in section 9 of the Paper 4 simulator plan v1.0.

**Sources**: the Paper 5 eICU data check of 11 November 2026 (the “data check”); the clinical review of new terms (11 November 2026, the same reviewer as in Paper 2, two rounds) and the dictionary frozen from it, 10_paper5_eicu_simulator/frozen_dictionary_p5_v1.1/ (the “Paper 5 frozen dictionary”; after v1.0 was frozen, the pre-lock check added 10 hypertonic saline names, agreed by the reviewer as v1.1); the Paper 4 simulator plan v1.0, ICU time plan v1.2 and the operational definition of transfer readiness v0.3; the Paper 2 frozen dictionary v1.0 (07_paper2_eicu/frozen_dictionary_v1.0/) and frozen preprocessing parameters (07_paper2_eicu/frozen_params/).

**The MIMIC implementation** is defined by 09_icu_simulator/paper4_formal/01_build_hourly.py (readiness criteria), simulator/20_build_training_table.py (filtered states), simulator/21_build_training_v1.py (training tables, post-exit outcomes) and simulator/simlib.py (model formulas). “Same as MIMIC” in this table always means the same as these scripts.

---

### 0. Status and rules of this table

1. Before this table is locked, no frozen module is run (complied with), and no distribution of any eICU outcome (ICU death, exit time, destination, post-exit events) is computed, nor the distribution of condition states or readiness status (these are the outcomes of D2-0/D2 and D3).
2. Before locking, only the following may be examined: the distribution of fixed inputs (age, stroke subtype, reperfusion, admission source, first unit), record counts, and the derived clock offsets. None of these is the outcome of any module.
3. After locking, this table is revised only for problems that would cause data leakage, an outcome-definition error, selection bias or time leakage, stating the version, effect and reason. Other problems are recorded in the implementation log and the limitations.
4. The frozen models are always used unchanged: no refitting, no tuning, no recalibration. Recalibration is performed only as a separately labelled “model update” analysis, after the results of the unchanged validation have been reported.
5. Only observable mechanisms are described; no causal interpretation is made and no recommendation on transfer timing is given.

---

### 1. Population and ICU stays

#### *1.1 Starting cohort*

The Paper 2 frozen cohort: 07_paper2_eicu/cohort/patient_level_cohort.csv, 8,279 first ICU unit stays (8,279 patients, 176 hospitals, 2014–2015). Its inclusion and exclusion criteria are not changed.

#### *1.2 ICU stay (corresponding to one ICU stay in MIMIC)*

MIMIC icustays merges consecutive ICU-level units (including neuro intermediate care and neuro step-down) into one stay. In eICU, each change of unit creates a new unit record, so unit records are **chained** into one ICU stay by the following rules:

| Rule | Content |
| --- | --- |
| Time axis | Everything is moved to the hospital time axis: unit admission time = −hospitaladmitoffset (minutes); unit discharge time = admission time + unitdischargeoffset. Time zero of the ICU stay = admission time of the first unit |
| Chaining | Within the same patienthealthsystemstayid, if the next unit record’s admission time is ≤ 60 minutes after the previous record’s discharge time, it is treated as a continuation of the same ICU stay, regardless of unitstaytype and discharge destination |

| Rule | Content |
| --- | --- |
| End of stay | Discharge time T (hours) of the last chained record. Maximum follow-up 720 hours; longer stays are censored at hour 720 (same as MIMIC) |
| Data of each record in the stay | Offsets in all tables are relative to that record’s admission time; (that record’s admission time − time zero) is added to all of them |

##### *1.3 Analysis populations*

| Population | Definition | Patients (data check) | Used for |
| --- | --- | --- | --- |
| **Primary population** | Of the 39 GCS-eligible hospitals, the 36 hospitals that use infusionDrug (≥ 10% of the hospital’s cohort stays have infusionDrug records); stroke subtype specified | **2,911 patients / 36 hospitals** | All analyses: the four landmarks of the primary measure, key secondary measures, module-level validation, post-exit |
| Extended population | Patients with specified stroke subtype in all 158 hospitals | 5,586 patients | Only simulation **from ICU admission** (which does not depend on observed readiness): the 0-hour landmark of the primary measure, length-of-stay distribution |
| Descriptive population | 8,279 patients | — | Cohort description and flow chart only |

“Uses infusionDrug” at hospital level is computed over all cohort stays (not only those with specified subtype) and has been fixed as prelock/固定名单_主分析医院.csv (fixed list of primary hospitals); the population flow is in prelock/固定名单_人群流程.csv (fixed population flow: primary 2,911 patients / 36 hospitals, extended 5,586 / 158, consistent with the data check).

##### *1.4 Stroke subtype*

| eICU stroke_subtype | Model input subtype |
| --- | --- |
| AIS | AIS |

| eICU stroke_subtype | Model input subtype |
| --- | --- |
| ICH | ICH |
| SAH | SAH |
| ICH+SAH | ICH (same as MIMIC) |
| unspecified | **Excluded** (the frozen model has no such category); numbers shown in the flow chart |

#### 2. Time, clock time and weekend

##### *2.1 Hourly grid*

Exactly as in MIMIC (simulator plan v1.0, section 2.1): time zero of the ICU stay is 0; row k = [k, k+1); a patient enters row k only if still in the ICU stay and alive at whole hour k; an event at time T falls in row $\lceil T \rceil - 1$; 6-hour window $w = [6w, 6w+6)$; row k uses the state of the last completed window, and $k < 6$ is the “early admission” period (fstate = −1).

##### *2.2 Local clock time (clock_block of C1, after_hours of P1b)*

The eICU *time24 fields are UTC clock times (data check, section 3, item 3). Local clock time = UTC clock time + hospital offset o (whole hours, negative).

**Each hospital’s offset o** is determined from the times of routine laboratory results (process markers unrelated to outcomes):

1. Candidate offsets are restricted by hospital region: Northeast {−5}; Midwest {−6, −5}; South {−6, −5}; West {−8, −7}; region missing {−6, −5, −7, −8}. The first in each set is the region’s default.
2. Reference distribution: the 24-hour distribution r of routine laboratory result times of all Northeast hospitals (single time zone), converted to local clock time (UTC − 5).
3. For each hospital, the 24-hour UTC distribution of its routine laboratory result times is converted to local time under each candidate offset, and the offset with the smallest L1 distance from r is chosen; ties go to the default.
4. Hospitals with fewer than 500 routine laboratory results use the regional default.

5. Routine tests = sodium, potassium, glucose, Hgb, platelets x 1000 in the lab table, numeric results, timed during the unit stay; **all unit stays** of the hospital in eICU are used (not only the stroke cohort). Version 0.3 originally used only the stroke cohort; the pre-lock check showed that 113 of 176 hospitals then had fewer than 500 results and could only use the default; with all stays, only 7 remain (all 36 primary hospitals are determined by laboratory alignment). Laboratory times are process markers unrelated to outcomes.

Local clock time at whole hour k of the ICU stay = (UTC clock time of the first unit’s unitadmittime24 + k hours + o) mod 24. clock_block = local clock hour // 4 (0–5). after_hours = local clock hour at exit from the ICU stay ≥ 19 or < 7.

The offset chosen for each hospital has been written as the fixed list

10_paper5_eicu_simulator/prelock/固定名单_医院钟点偏移.csv (fixed list of hospital clock offsets, 11 November 2026) and is not changed after locking.

##### *2.3 Weekend (weekend of C1)*

eICU has no dates or weekdays. Handling:

- **Simulation**: each simulation independently draws a starting weekday for the patient (the local date containing time zero of the ICU stay is Monday to Sunday, 1/7 each); the weekday advances when local clock time passes midnight. With 1,000 simulations per starting point, the weekend is averaged out.
- **Module evaluation on observed rows and starting states** (module-level calibration of C1; inputs when simulating from 24/48/72 hours): each patient is copied 7 times with starting weekdays Monday to Sunday, and the predicted probabilities are averaged over the 7 copies.

Random seeds are fixed, with the same seed rules as the MIMIC simulation.

---

#### 3. Fixed inputs

| Input | Modules | eICU source and rule |
| --- | --- | --- |
| age10 | D1, D2-0, D2, P1a, P1b | patient.age; “> 89” is set to 90 (same as Paper 2 and the MIMIC cap of 90); age10 = age / 10 |
| subtype | All | See 1.4 |

| Input | Modules | eICU source and rule |
| --- | --- | --- |
| reperf (reperfusion) | D2-0, P1b; also generates reperf_early of D3 | Only for AIS; yes if any of: (1) an entry of class “reperfusion” in the Paper 5 frozen dictionary terms_treatment.csv (neurologic\|ICH/ cerebral infarct\| thrombolytics and its alteplase and tenecteplase entries; **not** reteplase or streptokinase), recorded before or during the ICU stay; mechanical thrombolysis is, by rule R2, only candidate evidence of reperfusion and is not interpreted as thrombectomy (excluded in sensitivity analysis S12); (2) a drug name of class “thrombolysis (conditional)” in terms_drugs.csv, by rule R1: first record within 24 hours before or after time zero of the ICU stay, excluding catheter clearance / low-dose flushes, and excluding stays with a record of thrombolysis for another indication (class “thrombolysis for other indications” in terms_treatment.csv); absence of a treatment thrombolysis record is not a reason for exclusion (sensitivity analysis S11 does not use this source). ICH and SAH are always no (same as MIMIC). Alteplase in the medication table and “TPA flush” in infusionDrug are **not used** |
| reperf_early | D3 | reperf and $k < 24$ (same as MIMIC) |
| entry (admission source) | D2-0 | Mapped from the first unit’s unitadmitsource; see the table below |
| Starting inter | All | First unit record with unitstaytype stepdown/other = “intermediate / step-down” (1); all others = “standard ICU” (0) |

**Admission source mapping** (the five MIMIC categories classify by “last unit before ICU admission”):

| eICU unitadmitsource | entry |
| --- | --- |
| Emergency Department, Chest Pain Center | ED |
| Operating Room, Recovery Room, PACU | OR |
| Floor, Acute Care/Floor | ward |
| Step-Down Unit (SDU), Other ICU, | prior_ICU (MIMIC counts neuro step-down as ICU |

| eICU unitadmitsource | entry |
| --- | --- |
| ICU | level) |
| Direct Admit, Other Hospital, missing, other | direct (in MIMIC, patients without a preceding in-hospital unit are direct) |

#### 4. Condition state (fstate, exit_fstate)

The Paper 2 decoding results in eICU (results_full_model/eicu_state_assignments_full_A1.csv) **cannot be used directly**: they cover only the first 72 hours and use decoding over the whole sequence (predict), not the filtered states the simulator needs. They are therefore recomputed:

| Step | Rule |
| --- | --- |
| Windows | With the Paper 2 extraction code and frozen dictionary v1.0, the 6-hour windows are extended from 72 hours to the end of the ICU stay (at most 120 windows), across chained unit records (time converted as in 1.2). The procedure is the same as the extension in MIMIC by Paper 4’s 01_extend_states.py |
| Preprocessing | Paper 2 A1: frozen forward-fill limits, MIMIC training-set medians and z-score parameters (07_paper2_eicu/frozen_params/) |
| Model | Paper 1 .model_k4.pt, 21 variables, categorical emission probabilities with a 1e-4 floor (same as Papers 2 and 4) |
| Filtered state | For each window, the forward algorithm (using only that window and earlier ones), taking the state with the highest posterior; numbered 0–3 by canonical_state in state_label_mapping.csv (same as 20_build_training_table.py) |
| Invasive ventilation, vasopressor, sedation and CRRT flags | Paper 2 frozen dictionary v1.0 and its reconstruction rules, used unchanged |

The state “neurological impairment with low support” did not replicate in Paper 2. Decoding proceeds as usual with the frozen parameters; the share of each state is described in the results, and no rule is changed because of it.

---

#### 5. Unit type and C1 destination

| Situation | eICU identification | Handling |
| --- | --- | --- |
| Current unit type inter | unitstaytype of the current unit record = stepdown/other → 1; otherwise → 0 | All eICU unittype values (Med-Surg ICU, Neuro ICU and 8 types in all) are “standard ICU” |
| C1 = move to the other unit type | The unit records at whole hours k and k+1 differ in inter (same definition as MIMIC) | Occurs mainly as “discharge destination SDU → immediately followed by a stepdown/other record” |
| C1 = leave the ICU | The ICU stay ends alive, and the discharge destination at the end is **not** SDU, Other ICU or ICU | Destinations Floor, Acute Care/Floor, Telemetry, Home, other hospital, nursing facility and so on are all exits |
| Discharge destination SDU, but no immediately following unit record | Stay ends at T, destination SDU | Row $\lceil T \rceil - 1$ is recorded as “move to the other unit type”; thereafter **censored** (the patient is still in ICU-level care but no longer observed) |
| Discharge destination Other ICU / ICU, but no immediately following unit record | As above | That row is recorded as “stay”; thereafter censored |
| Death in the ICU | unitdischargestatus = Expired in the last record of the stay | D1 event, time = discharge time of that record |

#### 6. Hourly assessment of the readiness criteria v0.3

The general rules are as in MIMIC: each criterion is assessed at every whole hour k; “a record within the previous X hours” means record time t satisfies $t \leq k < t + X$ (hours); “ongoing” means the interval [start, end) contains k. met03 = all six criteria met: respiratory, circulatory (vasopressor), consciousness, metabolic, continuous intravenous antihypertensive, and post-reperfusion monitoring period.

##### *6.1 Reconstructing intervals from infusion records (new rule for eICU)*

infusionDrug has only the times at which rates were recorded. Each drug class (vasopressors, sedatives, antihypertensives, insulin, hypertonic saline) is handled separately:

1. A valid record = a drug name in that class with rate > 0, or rate empty (ongoing infusion cannot be excluded); a record with rate 0 is a stop.
2. Each valid record covers [t, t + 1 hour).
3. If two valid records of the same class are ≤ 6 hours apart with no rate-0 record between them, the time between them is covered continuously.
4. A rate-0 record ends coverage at its time.

This rule corresponds to Paper 2’s rule “rate > 0 (or empty), bridging ≤ 1 window”, with the 6-hour windows replaced by hours.

Order intervals in the medication table (drugstartoffset–drugstopoffset, intravenous route) are used only for vasopressors and sedatives already in the Paper 2 frozen dictionary, in the same way as Paper 2’s 16_extract_ctier_with_reviewed_dict.py (missing start time recorded as 0; if the stop time is missing or not later than the start, only the start time counts).

##### *6.2 The criteria*

| Criterion | MIMIC rule | eICU rule |
| --- | --- | --- |
| **Respiratory** not met | Invasive ventilation ongoing; or within the previous 6 hours a record of endotracheal tube, high-flow nasal cannula, BiPAP mask or CPAP mask; or within the previous 6 hours a ventilator mode record (except Standby) | (a) a respiratoryCare ventstartoffset–ventendoffset interval (both present and start < end) is ongoing; (b) within the previous 6 hours: a treatment INVASIVE vent or NON-invasive entry of the Paper 2 frozen dictionary terms_ventilation_crrt.csv, a respiratoryCharting vent-setting evidence or NON-invasive label, or respiratoryCare airwaytype Oral ETT / Nasal ETT; (c) within the previous 6 hours an oxygen delivery record of any class counted as respiratory support in the Paper 5 frozen dictionary terms_resp_devices.csv: invasive ventilation (including A/C mode setting records), non-invasive ventilation, high-flow nasal cannula, **type unknown** (ventilator + CPAP / bilevel / pressure support, interface unknown). All four classes make this criterion not met; the type need not be distinguished. Tracheostomy itself (trach collar, |

| Criterion | MIMIC rule | eICU rule |
| --- | --- | --- |
| | | trach mask), venturi mask, high-flow mask, the ambiguous “mask vent” and “HF 40%” with only an oxygen concentration do not count (rule R3 and the reviewer’s final opinion) |
| **Circulatory** not met (vasopressor) | Continuous vasopressor infusion (including dobutamine and milrinone) ongoing | The 65 vasoactive drug names in the Paper 2 frozen dictionary terms_drugs.csv, interval reconstructed as in 6.1 ongoing |
| **Continuous intravenous antihypertensive** not met | Continuous infusion of nicardipine, clevidipine, labetalol, esmolol or nitroprusside ongoing | Drug names of class “antihypertensive infusion” in the Paper 5 frozen dictionary terms_drugs.csv, interval reconstructed as in 6.1 ongoing. Intravenous antihypertensive entries in the treatment table cannot distinguish infusion from bolus and are **not used** |
| **Consciousness** not met | No GCS record within the previous 6 hours; confirmed GCS decline; continuous sedative infusion ongoing; RASS $\geq$ +3 within the previous 6 hours; a seizure record within the previous 24 hours | See 6.3 |
| **Metabolic** not met | Most recent laboratory result critical (does not recover by ageing, only when a normal result appears); hypertonic saline / mannitol / transfusion within the previous 6 | See 6.4 |

| Criterion | MIMIC rule | eICU rule |
| --- | --- | --- |
| | hours; continuous intravenous insulin ongoing | |
| **Post-reperfusion monitoring period** not met | Grades A and B: 24 hours after ICU admission (or from 00:00 of the treatment date if after ICU admission); no rule for grade C | Patients with reperf yes whose first reperfusion record (treatment, or conditionally counted infusionDrug) lies between 24 hours before and 72 hours after time zero of the ICU stay are grade B: rows 0–23 not met. If the first record is earlier or later, grade C, no rule. eICU has no grade A |

##### *6.3 Consciousness*

| Component | eICU rule |
| --- | --- |
| GCS record | nurseCharting Eyes, Motor, Verbal under Glasgow coma score, numeric; for the same time, the last entry. A record counts only if both eye and motor scores are present (same as MIMIC). GCS Total alone does not count |
| Whether the verbal score is assessable | eICU has no “not assessable, intubated” value; when intubated the verbal score is often recorded as 1. Rule: if within the previous 6 hours there is a **definite invasive** record (Paper 2 frozen dictionary INVASIVE vent entry, ETT airway, respiratoryCare interval, or class “invasive ventilation” in the Paper 5 frozen dictionary), the verbal score is treated as not assessable. The “type unknown” class in A1 is **not used** here. This is the eICU counterpart of the MIMIC “No Response-ETT” rule |
| GCS unknown | No GCS record within the previous 6 hours → not met (same as MIMIC, not relaxed) |
| Confirmed GCS decline | Same as MIMIC: a fall of ≥ 2 points from the median of the previous 12 hours (≥ 2 records), still lower on a repeat within 6 hours, is confirmed; total score is used when the verbal score is assessable, otherwise eye + motor; not met for 6 hours after confirmation |
| Continuous sedation | The 47 sedative names in the Paper 2 frozen dictionary terms_drugs.csv, interval reconstructed as in 6.1 ongoing; medication as in Paper 2 |
| Agitation | In nurseCharting Sedation Scale/Score/Goal, the Sedation Score at times when Sedation Scale = RASS, and the values of the RASS label; ≥ +3 → not met for the next 6 hours. SAS, MAAS and Ramsay are not RASS and are not used |
| Seizure | eICU has no time-stamped seizure observations. Rule: **not observable, treated as “no seizure”** (this component is always met), and stated in the results. Neither the diagnosis problem list nor antiepileptic drugs are used |

##### *6.4 Metabolic*

| Component | eICU rule |
| --- | --- |
| Laboratory | lab: sodium < 125 or > 155; potassium < 3.0 or > 6.0; glucose < 54 or > 400 (not bedside glucose); pH < 7.25 or > 7.55; lactate ≥ 4; Hgb < 7; platelets x 1000 < 50. Time = labresultoffset; for the same time, the most abnormal; if the most recent result is critical, not met until a normal result appears (same as MIMIC). No laboratory test does not block |
| Hypertonic saline, mannitol, transfusion | A record within the previous 6 hours counted in the Paper 5 frozen dictionary terms_drugs.csv, terms_intake_output.csv or terms_treatment.csv (infusionDrug, intakeOutput, treatment). Hypertonic saline limited to 3% and 23.4%; concentration not stated, and 1.8% and 2% sodium chloride, do not count (sensitivity analysis S8). Transfusion limited to red cells, platelets and fresh frozen plasma; blood-loss records, saline accompanying transfusion, cryoprecipitate, cumulative volumes and unspecified products do not count |
| Continuous intravenous insulin | Drug names of class “insulin infusion” in the Paper 5 frozen dictionary terms_drugs.csv, interval reconstructed as in 6.1 ongoing; or within the previous 6 hours an entry of class “insulin infusion” in terms_treatment.csv (endocrine\|glucose metabolism\|insulin\|continuous infusion, surgery\|glucose control\|insulin\|continuous infusion) |

##### *6.5 Time mapping of each source (review comment 5)*

The term review answers only “what treatment is this”; whether the treatment is “being received” in a given hour is decided by the fixed rules below, separately from the terms.

| Source | Time information | Rule |
| --- | --- | --- |
| infusionDrug | Times of rate records | Interval reconstruction of 6.1 (each record covers 1 hour; same class ≤ 6 hours apart continuous; rate 0 stops) |
| medication (only Paper 2’s frozen vasopressors and sedatives) | Order start, stop | Order interval, as in Paper 2 |
| respiratoryCare | Ventilation start, end | Interval ongoing (both present and start < end) |
| nurseCharting, respiratoryCharting, respiratoryCare airway | Charting time | The following 6 hours (same as the MIMIC rule for device and mode records) |
| intakeOutput | Charting time | The following 6 hours (same as MIMIC |

| Source | Time information | Rule |
| --- | --- | --- |
| | | “hypertonic saline, mannitol, transfusion within the previous 6 hours”) |
| treatment | Time of entry by staff, no start or end | The following 6 hours; **continuing treatment is not inferred**. Sensitivity analysis S9 uses 12 hours; S10 does not use treatment entries at all |
| lab | Result time | The persistence rule for critical values in 6.4 |

**Duplicate records**: each criterion takes only “met / not met” at each whole hour. If the same treatment comes from several sources or several records within the same hour, it counts once and is not treated as several treatments.

##### *6.6 Inputs derived from the criteria (exactly as in MIMIC)*

| Input | Definition |
| --- | --- |
| met03 | All six criteria met at whole hour k |
| run_h | Hours for which the current met / not-met status has lasted |
| confirmed_now / ever_conf | met03 and run_h ≥ 6 / whether ever confirmed so far |
| h_since_conf, conf_cat | Hours since first confirmation; categories none, 0–6, 6–24, 24–72, > 72 |
| exit_ready | At exit: ever confirmed and currently met = ready; ever confirmed but currently not met = relapsed; never confirmed = never |

#### 7. Outcomes within the ICU stay, censoring and the primary measure

| Item | Rule |
| --- | --- |
| Alive ICU exit | See section 5, “leave the ICU” |
| Death in the ICU | See section 5 |
| Censoring | Truncation at 720 hours; stays with discharge destination SDU / Other ICU / ICU and no immediately following record are censored at the end of the stay |

| Item | Rule |
| --- | --- |
| Primary measure (Brier score for live exit within the next 24 hours) | Patient-landmarks at four landmarks (ICU admission, 24, 48, 72 hours) pooled, as in Paper 4. **Patient-landmarks censored within 24 hours after the landmark do not enter the primary measure**, and their number is reported separately; sensitivity analysis S1 counts SDU destinations as exits, and then there is no such censoring |
| Simulation from 24/48/72 hours | Only patients still in the ICU stay and alive at that landmark, starting from their actual fstate, readiness status and unit type (as in Paper 4) |

#### 8. After ICU exit (P1a, P1b)

With the end of the ICU stay as $t_0$, the rules are as in MIMIC (simulator plan v1.0, section 2.1):

| Item | eICU rule |
| --- | --- |
| Entry into the post-exit phase | Alive ICU exit (section 5) and not truncated |
| P1a direct hospital discharge | Hospital discharge time (hospitaldischargeoffset converted to the hospital time axis) $- t_0 \leq 1$ hour |
| P1b ICU readmission | The next unit record in the same patienthealthsystemstayid with admission time $> t_0$ (ICU stays are already chained, so an immediately following unit change is not counted as readmission). Only units linked in eICU are visible; stated in the limitations |
| P1b in-hospital death | hospitaldischargestatus = Expired, time = discharge time |
| P1b hospital discharge | Discharge time (alive) |
| Event allocation, several events in one row, $\Delta < 0$ | As in MIMIC: $h = \max(0, \lceil \Delta \rceil - 1)$, $\Delta \leq 72$; death > ICU readmission > discharge; $\Delta < 0$ excluded and counted |
| hospitaldischargestatus missing | Not included in P1b evaluation; number reported (1.2% of the whole cohort in the data check) |
| exit_fstate, exit_ready, exit_inter, log_los, after_hours | Filtered state, readiness status and unit type of the last row at exit; $\log(\max(T, 1))$; local clock time of section 2.2 |

#### 9. Missing data and scope

| Situation | Handling |
| --- | --- |
| Stroke subtype unspecified | Excluded (1.4) |

| Situation | Handling |
| --- | --- |
| No GCS record for more than 6 hours | Not met (frozen rule, not relaxed); the primary population is already restricted to GCS-eligible hospitals |
| Seizure | Not observable, treated as no seizure |
| High-flow oxygen or non-invasive ventilation without device records | Treated as “not observed” (as for missing measurements in MIMIC), not inferred |
| Hospital does not use infusionDrug | Not in the primary population; the extended population is used only for simulation from ICU admission, which does not need these inputs |
| Laboratory test not measured | Does not block (same as MIMIC) |
| Clock offset uncertain | Rules of section 2.2; sensitivity analysis S2 |
| Weekday unknown | Averaged as in section 2.3 |
| Outside the model’s scope | ICU stays beyond 720 hours are not simulated (same as MIMIC); all eICU unit types can be mapped, so no unit is “out of scope” |

#### 10. Checks allowed before locking (not involving outcomes)

1. Chaining (section 1.2): number of chained unit records and counts by unitstaytype.
2. Clock offsets (section 2.2): the offset chosen and L1 distance for each hospital, by region.
3. Comparison of fixed inputs (age, stroke subtype, reperfusion, admission source, first unit type) with the MIMIC development set.
4. Number of records matched by the term lists in the appendix, and new drug names and entries not yet included (names and counts only).
5. Interval reconstruction (6.1): median reconstructed infusion duration for each drug class (infusion duration is not the outcome of any module).

The distributions of condition states and readiness status, and all outcomes, are produced only after locking, together with the results of the frozen models.

---

#### 11. Sensitivity analyses related to the mapping

| No. | Content |
| --- | --- |
| S1 | Discharge destination SDU counted directly as leaving the ICU (the last two C1 classes |

| No. | Content |
| --- | --- |
| | merged), without chaining stepdown/other records |
| S2 | Clock offsets of all hospitals +1 hour and −1 hour (daylight saving time unknown) |
| S3 | All days treated as weekdays, and all as weekend days, as bounds |
| S4 | Times with only GCS Total also count as a GCS record (affects only “GCS unknown”) |
| S5 | Verbal score used as recorded (not treated as not assessable under invasive ventilation) |
| S6 | Bridging interval of 6.1 changed to 12 hours |
| S7 | Population changed to all patients with specified stroke subtype in the 39 GCS-eligible hospitals (whether or not the hospital uses infusionDrug) |
| S8 | Incomplete or out-of-definition hypertonic saline names interpreted leniently: counting 1.8% / 2% sodium chloride (concentration outside the definition), hypertonic saline without stated concentration (concentration not stated), and 3% (ml/hr) (solute not stated). The three groups are flagged separately in s8_reason of the frozen dictionary, and results are reported by group. S8 tests whether a lenient interpretation of incomplete drug names changes the results, not only the effect of different concentrations of hypertonic saline (review comment) |
| S9 | Duration of effect of treatment entries changed from 6 to 12 hours (review comment 5) |
| S10 | Readiness criteria without any treatment entries (only sources with intervals or device records) |
| S11 | Reperfusion without the infusion-table alteplase source (rule R1) (reviewer’s final opinion, item 3) |
| S12 | Reperfusion without mechanical thrombolysis (rule R2) (reviewer’s final opinion, item 4) |

Sensitivity analyses are only reported and do not change the conclusion of the primary analysis.

---

#### 12. Data governance

eICU-CRD is controlled-access data: individual-level data are not sent to any external AI service, not redistributed, and no data rows are printed in conversations. The code is in 桌面/卒中流程预测 MIMIC IV data/10_paper5_eicu_simulator/, and data paths are read from data_paths.cfg.

---

#### Appendix A: new terms (reviewed)

**Supplement (v1.1, reviewed and frozen, 11 November 2026)**: the pre-lock check found 10 spellings of hypertonic saline in infusionDrug (HTS, NSS 3%, 3% NA CL, misspellings and so on) that had not entered the review list. It was proposed that 8 count as hypertonic saline, and that 3% (ml/hr) and HTS (ml/hr), which state neither the drug nor the concentration, not count in the primary analysis but count in S8 (review_returned/术语补充_v1.1_待审核人确认, term supplement v1.1 for the reviewer’s confirmation). The reviewer agreed, and asked that NSS 3%, 3%Na and 3% Hyertonic keep their explanatory notes and that items 9 and 10 each be flagged with their source of uncertainty. Frozen as frozen_dictionary_p5_v1.1 (changes recorded in MANIFEST and CHANGELOG). The new-name check of the extraction code was extended to all infusion names containing 3%, 23.4, hypertonic or HTS; with v1.1 it finds none.

**Review result of 11 November 2026**: the reviewer gave “conditional approval”. Each comment and rule has been applied line by line in 10_paper5_eicu_simulator/review_returned/termlist_A1–A4_*_DECIDED.csv (each line has FINAL_DECISION and its basis); lines differing from the automatic proposal are in changes_*.csv in the same folder; the 4 items awaiting the reviewer’s final confirmation are in 待审核人确认.csv (items for the reviewer’s confirmation). Final opinions on these 4 items (11 November 2026): mask vent does not count; HF 40% does not count; infusion-table alteplase counts conditionally (rule R1); mechanical thrombolysis counts conditionally (rule R2). **Frozen as frozen_dictionary_p5_v1.0/ (11 November 2026, with MANIFEST and SHA-256); the current version is the supplemented frozen_dictionary_p5_v1.1/.** The frozen files prevail; the draft below is kept only as a historical record.

Main revisions: in A1, venturi masks (venti), “off vent” and high-flow masks do not count; about 70 A/C mode setting records count as invasive ventilation; a dozen or so abbreviations of high-flow nasal cannula count; a new class “type unknown” for “ventilator + CPAP / pressure support” counts as respiratory support but is not used to decide whether ventilation is invasive. In A2, hypertonic saline without stated concentration and non-PRBC do not count; alteplase in the infusion table counts conditionally as reperfusion. In A4, reteplase and streptokinase do not count.

The draft before review follows:

The Paper 2 frozen dictionary already covers vasopressors, sedatives, ventilation and CRRT, and these are used unchanged. The following are the parts added in Paper 5. As in Paper 2, an audit script first lists all matched and unmatched names in the cohort with counts, and after clinical review they are frozen as frozen_dictionary_p5_v1.0/. Below is the draft drawn up from the data check.

**A1 Oxygen delivery (respiratory criterion (c))** - nurseCharting O2 Admin Device (case-insensitive): ventilator, vent, modes beginning with vent (such as VENT SIMV), ETT, BiPAP, CPAP, BiPAP/CPAP, HFNC, high flow nasal cannula - respiratoryCharting O2 Device: Ventilator, ETT, Bi-PAP, CPAP, High flow nasal cannula, Heated high flow nasal cannula - respiratoryCharting Oxygen Delivery Method: Mechanical ventilator, CPAP - Not counted: nasal cannula, room air, trach collar / trach mask, venturi mask, non-rebreather, face mask, aerosol mask, High flow mask (MIMIC counts only high-flow nasal cannula)

**A2 infusionDrug drug names** - Continuous intravenous antihypertensives: names containing nicardipine / Cardene, clevidipine / Cleviprex, labetalol, esmolol / Brevibloc, nitroprusside /

Nipride. Not diltiazem or hydralazine (MIMIC does not count them either) - Insulin: names containing insulin

**A3 Hypertonic saline, mannitol, transfusion** - Hypertonic saline: infusionDrug names containing “3%” and sodium chloride (such as 3% Sodium Chloride IVF Infused, 3% NS) or containing 23.4%; intakeOutput Hypertonic saline 3%, Volume (mL)-sodium chloride (hypertonic) 3 % solution, Volume (ml) 3% NaCl, 3% saline; treatment containing hypertonic saline administration or hypertonic fluid - Mannitol: infusionDrug and intakeOutput names containing mannitol / Osmitrol; intravenous mannitol in medication; treatment containing |mannitol - Transfusion (as in MIMIC, limited to red cells, platelets and plasma, not cryoprecipitate): intakeOutput pRBCs, FFP, Platelets, Volume-Transfuse red blood cells, Volume-Transfuse platelet pheresis, Volume-Transfuse plasma, Volume (ml)-Transfuse - Leukoreduced Packed RBCs; infusionDrug PRBC, Volume-Transfuse RBC; treatment packed red blood cells, platelet concentrate and fresh frozen plasma under blood product administration. Not Blood Loss or NS for Blood Administration

**A4 Reperfusion** - treatment: neurologic|ICH/ cerebral infarct|thrombolytics and its entries (alteplase, tenecteplase, mechanical thrombolysis) - Not counted: alteplase 2 mg in medication (catheter clearance); TPA flush in infusionDrug; thrombolysis entries under cardiovascular and pulmonary vascular paths

---

#### Appendix B: items completed before locking (all completed)

1. ~~Audit, clinical review and freezing of new terms~~ (completed 11 November 2026: 07_freeze_term_dictionary.py → frozen_dictionary_p5_v1.0/).
2. ~~Rules R1–R5 and the time rules of section 6.5 written into the extraction code with unit tests~~ (completed 11 November 2026: 10_paper5_eicu_simulator/p5lib.py, all 40 unit tests passed, tests/test_p5lib.py). 2a. ~~Frozen dictionary v1.1 after the reviewer confirmed the 10 supplementary names~~ (completed 11 November 2026: 07b_freeze_term_dictionary_v1_1.py).

3. ~~Run the checks of section 10 and write the three fixed lists~~ (completed 11 November 2026: `08_prelock_checks.py` → `prelock/`).
4. ~~This table changed to v1.0 and locked~~ (11 November 2026); then the Paper 5 analysis plan is written (using the evaluation measures of the Paper 4 simulator plan, adding only the analysis of between-hospital heterogeneity).

#### Revision record

| Version | Date | Content | eICU outcomes seen? |
| --- | --- | --- | --- |
| v0.1 | 11 Nov 2026 | First draft, based on the data check | No |
| v0.2 | 11 Nov 2026 | Term review applied: “type unknown” class of respiratory support; verbal-score rule uses only definite invasive records; conditional infusion-table source for reperfusion, reteplase / streptokinase excluded; boundaries of hypertonic saline and transfusion; new section 6.5 on time mapping of each source and duplicate records; new sensitivity analyses S8–S10 | No |
| v0.3 | 11 Nov 2026 | Reviewer’s final opinions on the 4 pending terms applied (mask vent, HF 40% not counted; infusion-table alteplase rule R1; mechanical thrombolysis rule R2); new terms frozen as `frozen_dictionary_p5_v1.0`; new sensitivity analyses S11, S12; step for code implementation and unit tests added to Appendix B | No |
| v0.4 | 11 Nov 2026 | Two revisions after the pre-lock checks (no outcome seen): clock offsets in 2.2 use laboratory times of all eICU stays in the hospital (113 hospitals had too few data under the original rule); 10 hypertonic saline spellings added to the frozen dictionary (v1.1, pending the reviewer’s confirmation). Fixed lists, extraction code and unit tests completed | No |
| **v1.0** | **11 Nov 2026** | **Locked.** Relative to v0.4: the Paper 5 frozen dictionary changed to v1.1 (10 hypertonic saline names added, agreed by the reviewer); the explanation of S8 rewritten after review, with the three sources of uncertainty flagged separately | **No** |

### S5. Multicentre external validation of a stroke ICU trajectory simulator · Statistical analysis plan, version 1.0 (locked)

*English translation of the locked Chinese document 第五篇_外部验证分析方案_v1.0.md (locked 11 November 2026). The Chinese original is the locked version; this translation adds nothing and changes nothing. File and code names are given as in the original and refer to the project repository. “Paper 2” is our earlier eICU study of condition states; “Paper 4” is the development study of the simulator. “Readiness” refers to the pre-specified transfer-readiness criteria.*

11 November 2026 · Ping Lei · **Locked on 11 November 2026**

**Rule for changes after locking**: this plan is revised only if a problem is found that would cause data leakage, an outcome-definition error, selection bias or time leakage, and the revision states its effect, reason and version. All other problems are recorded in the implementation log and the limitations, and this plan is not changed. At locking, no eICU outcome, condition state, readiness status or model prediction had been computed.

Version 0.2 applied the methodological review of v0.1 of 11 November 2026 (item-by-item record in Appendix B).

To be used with: the eICU → frozen model input-mapping table v1.0 (locked; the **mapping table**, Supplementary S2); the Paper 4 statistical analysis plan for the single-centre ICU trajectory simulator v1.0 (locked; the **Paper 4 plan**); and the Paper 5 eICU data check of 11 November 2026.

**Status of this plan**: the authors have seen all results of Paper 4 in MIMIC-IV. At locking, no eICU outcome, condition state, readiness status or model prediction had been computed. The plan is run for the first time only after locking. How the data correspond to model inputs is governed entirely by the mapping table; this plan neither repeats nor changes it.

---

#### 0. Research questions and general principles

**Primary question**: when the stroke ICU trajectory simulator developed and frozen in MIMIC-IV (single centre) is applied unchanged to ICUs in 36 US hospitals (eICU-CRD, 2014–2015), how well does it predict live ICU exit within the next 24 hours, and how does it compare with the strongest direct prediction model, also frozen?

**What is validated**: this study validates the overall performance of “**the frozen simulator + the pre-locked eICU input-mapping rules**” in external hospital data. The model parameters do not change, but eICU and MIMIC record data differently (incomplete GCS charting, inconsistent recording of respiratory devices, treatment entries without start and stop times, and so on), so measurement error and definitional differences in the inputs enter the predictions. A loss of performance therefore cannot be attributed entirely to the model itself, and the discussion separates the part that may come from the mapping.

**Scope**: the 36 hospitals of the primary analysis were selected for completeness of recording (GCS, infusionDrug) and do not represent all eICU hospitals. The conclusions apply first to hospitals meeting these recording conditions; the comparison with non-included hospitals is in section 6, item 6.

**Secondary questions**:

1. How much does performance differ between hospitals? Do the differences move with hospital characteristics, unit type and completeness of data interfaces?
2. In the Paper 4 temporal validation, all models overestimated ICU exit, with the bias concentrated after the readiness criteria were met. The care structure of eICU 2014–2015 is close to the simulator’s development period (little step-down care). Does this bias persist in eICU?
3. Where does each module (death, condition state, readiness, destination, post-exit) lose accuracy?
4. How much does recalibrating only the intercept and slope (clearly labelled as a “model update”) improve performance?

**General principles**:

1. **Unchanged validation first.** Results of the frozen models without any update are reported first; updating is a separately labelled analysis reported after them.
2. **This is a validation across hospitals (geographic), not a temporal validation.** eICU overlaps in time with the development data and does not test drift over calendar time.
3. **One run.** The main results are computed once. A programming error (code inconsistent with the mapping table or this plan) may be corrected and the results recomputed; the correction is recorded in the implementation log, with the difference before and after. Analyses are not rerun, nor rules changed, because results are good or bad.
4. **Only observable mechanisms are described; no causal inference is made and no recommendation on transfer timing is given.** The time from meeting the readiness criteria to exit is called “time not covered by the pre-specified clinical-need criteria”, not “waiting”.
5. **Hospitals are not ranked, and no inference about quality of care is made.**

---

#### 1. Data and study population

| Item | Content |
| --- | --- |
| Data | eICU-CRD v2.0 (2014–2015, US multicentre); paths read from data_paths.cfg |
| Starting cohort | Paper 2 frozen cohort, 8,279 patients / 176 hospitals |
| **Primary population** | Mapping table section 1.3: of the 39 GCS-eligible hospitals, the 36 that use infusionDrug; patients with specified stroke subtype; **2,911 patients** (fixed list prelock/固定名单_主分析医院.csv) |
| Extended population | Patients with specified stroke subtype in 158 hospitals, 5,586 patients; **used only for simulation from ICU admission**, because such simulation does not need observed readiness status (mapping table 1.3; data check, section 2) |

| Item | Content |
| --- | --- |
| ICU stays, outcomes, censoring | Mapping table sections 1, 5, 7 and 8 |
| Model inputs | Mapping table sections 2–6 |

The study flow chart is drawn from prelock/固定名单_人群流程.csv (fixed population flow), adding “patients still in the ICU and alive at each landmark” and “patient-landmarks not evaluated in each window because of censoring”. The distribution of patients per hospital in the primary population (minimum, quartiles, maximum) is also reported.

---

#### 2. The models validated: rebuilding and checking the frozen package

##### *2.1 Why rebuild*

The Paper 4 frozen folder (09_icu_simulator/simulator/work/frozen/) holds each module’s coefficients, the LightGBM model files and the GRU parameters. The spline knots used to build design matrices, the L3 calibrators and the GRU scaling parameters are not included, so predictions cannot be reproduced from these files alone. The Paper 4 additional validation (53_test2020.py) handled this by refitting deterministically on the same development set with the same code, settings and random seeds, and comparing the result with the frozen files. Paper 5 follows this approach.

**Rebuilding is not redevelopment**: rebuilding only restores the model structure, variables, hyperparameters, numbers of iterations, preprocessing and calibration already fixed in Paper 4, re-estimating the parameters with the same code and seeds; no structure, feature or hyperparameter is selected again. Paper 4 already performed one such rebuild: 11 of 13 models were identical to the frozen files, and the two elastic-net modules differed by at most $3 \times 10^{-7}$ in coefficients (floating-point differences of the solver), showing that the criteria below are attainable.

##### *2.2 Rebuilding and checking (completed before any eICU outcome is touched)*

1. With the Paper 4 code (final_lib.py, baseline_lib.py; software versions as in the manifest: Python 3.9.6, scikit-learn 1.6.1, LightGBM 4.6.0, PyTorch 2.8.0), rebuild on the MIMIC development set (3,131 patients): all modules of configuration A, configuration B (all L1), the direct prediction baselines (LR, GBM, GRU) and simplified simulators A / B / C.
2. **Checking criteria**:
   - LightGBM model files byte-identical to the frozen files;
   - logistic / elastic-net coefficients differing from the frozen files by at most $10^{-6}$;
   - GRU parameters identical;
   - **System level**: on the MIMIC temporal validation set, the predicted probabilities of the rebuilt simulators A and B and the three direct baselines, at four landmarks, for 24 / 48 / 72-hour windows and three outcome classes, differ by at most $10^{-6}$ from the predictions saved in Paper 4 (tv_predictions.pkl);
   - **Module level**: on observed rows of the MIMIC temporal validation set, the predicted probabilities of each module (D1, D2-0, each D2 state, D3a, D3b, C1, P1a, P1b) differ by at most $10^{-6}$ from those computed directly from the frozen coefficients / model files (for L3 modules, the raw output before calibration is also checked);
   - software versions and threads (LightGBM 8 threads, deterministic = true) identical to the Paper 4 manifest.
   - Simplified simulators A / B / C and configuration B have no frozen files to compare with: they are rebuilt twice with the Paper 4 code and seeds, and the two sets of predictions must differ by at most $10^{-6}$.
3. If any criterion is not met → **stop**, find the cause, record it in the implementation log, and do not proceed to eICU.
4. After passing, serialise the complete rebuilt model objects (including spline knots, calibrators and scaling parameters) as 10_paper5_eicu_simulator/frozen_full/, record SHA-256 hashes, and treat them as read-only from then on.
5. Write a separate **rebuild verification report**: software environment and versions, the hash of every file, parameter differences of each module, and the maximum and distribution of prediction differences at each level. Only after the report is complete does work proceed to eICU.

##### *2.3 Models compared*

| Name | Content | Role in this study |
| --- | --- | --- |
| **Simulator A** | The configuration finally chosen in Paper 4 (D1 L1, D2-0 L1, D2 by state L2/L3/L1/L2, D3a L3, D3b L3, C1 L1, P1a L1, P1b L3) | Main model validated |

| Name | Content | Role in this study |
| --- | --- | --- |
| Simulator B | All L1 | Secondary comparison |
| **Direct baseline GBM** | Paper 4’s “strongest direct prediction baseline” (determined beforehand in the MIMIC internal validation period) | Comparator in the primary comparison |
| Direct baselines LR, GRU | The other two Paper 4 direct baselines | Secondary comparisons |
| Simplified A / B / C | Without the readiness layer / destination module without clock time, weekend and unit / readiness not lost once confirmed | Secondary comparisons |

Baseline 0 (empirical length-of-stay distribution by stroke subtype) is descriptive only.

---

#### 3. Simulation and prediction

Exactly as in section 5 of the Paper 4 plan, with only the eICU handling specified by the mapping table:

- The engine advances hour by hour in the six-step order of section 2.1 of the Paper 4 plan; each patient and starting point is simulated **1,000 times**, with random seeds fixed by the Paper 4 rules.
- Landmarks: ICU admission, 24, 48 and 72 hours; the last three include only patients still in the ICU stay and alive, starting from their **actual** condition state (filtered state), readiness status and unit type.
- Clock time: converted to local clock time using the hospital offsets of mapping table section 2.2.
- Weekend: in simulation, the starting weekday is drawn at random in each run (7 days, equal probability); predictions of the direct baselines and of observed rows are averaged over the 7 starting weekdays (mapping table section 2.3; the inputs of the direct baselines also include weekend and are handled the same way).
- Inputs of the direct baselines (condition state, readiness status and its duration, whether confirmed, unit type, respiratory support, vasopressor, clock time, weekend, age, stroke subtype) all come from the mapping table; “respiratory support” and “vasopressor” are the respiratory and circulatory criteria of mapping table section 6.2.

---

### 4. Primary measure and primary comparison

#### *4.1 Single primary measure*

**Brier score of the predicted probability of leaving the ICU alive within the next 24 hours**, in the primary population, with patient-landmarks of the four landmarks pooled (as in Paper 4).

- Observed outcome: leaving the ICU stay alive within 24 hours after the landmark (mapping table section 5, “leave the ICU”) = 1; otherwise = 0.
- **Weighting**: each eligible **patient-landmark** has equal weight, $BS = (1/N) \Sigma_{i,t} (p_{it} - y_{it})^2$, where N is the number of patient-landmarks evaluated. Not averaged by patient or by hospital. A patient may contribute several landmarks; the 24-, 48- and 72-hour landmarks include only patients still alive and in the ICU, so there is conditional selection: patients staying longer contribute more, and each hospital’s length-of-stay structure also affects the pooled value. Only this one algorithm is used.
- **Reporting by landmark**: the Brier score of each of the four landmarks, the A − GBM difference (interval as in 4.2) and the number evaluated are reported with the pooled value. The primary conclusion rests only on the pooled value.
- **Censoring**: patient-landmarks censored within 24 hours after the landmark (discharge destination SDU / Other ICU with no immediately following record; mapping table section 7) do not enter the primary measure. Censoring is reported by landmark, hospital, stroke subtype and condition state at the landmark (numbers and percentages). Sensitivity analysis and interpretation rules for censoring are in section 8.3.

#### *4.2 Primary comparison (single)*

**Simulator A versus direct baseline GBM**: the difference in the primary measure (A − GBM) and its 95% confidence interval.

- Confidence interval: **hospital-cluster bootstrap** (36 hospitals sampled with replacement, all patient-landmarks of sampled hospitals included, **2,000 samples**, random seed 20261111), taking the 2.5% and 97.5% quantiles. Patients in the same hospital are not independent in multicentre data, and cluster resampling gives a more honest interval. Each resample still weights patient-landmarks equally, so the interval describes overall performance weighted by patient-landmark, not the average performance of hospitals weighted equally. Predictions are not regenerated in the bootstrap (only evaluation units are resampled).
- A model is called “better” or “worse” only if the interval excludes 0; otherwise “no clear difference” (the same decision rule as Paper 4).
- A patient-level bootstrap interval is also reported, for comparison with Paper 4 only, and not used for conclusions.
- **Influence of single hospitals**: exclude one hospital at a time (36 times) and recompute the A − GBM difference, reporting its range; for any hospital whose exclusion changes the direction of the conclusion (whether the interval contains 0), list its number of patients and characteristics. Only the measures are recomputed; no model is refitted.

More bootstrap samples only reduce computational error and cannot compensate for the limited number of hospitals; this is stated in the limitations.

##### *4.3 Key secondary measure*

Wasserstein distance (hours) between length-of-stay distributions: the length-of-stay distribution simulated from ICU admission compared with the observed distribution, over 0–720 hours.

- **Same event definition on both sides**: event = end of the ICU stay; both alive exit and ICU death count as events (death is not treated as censoring); simulation and observation are both truncated at 720 hours.
- The observed distribution includes censoring (SDU / Other ICU without an immediately following record), so the cumulative distribution $\hat{F}(t) = 1 - \hat{S}(t)$, $t \in [0, 720]$, is estimated by Kaplan–Meier. Patients still in the ICU at 720 hours enter as “not ended” at 720 hours (the part where $\hat{F}(720) < 1$); after the last observed event, $\hat{F}$ keeps its last value; if the risk set is empty before 720 hours, $\hat{F}$ likewise keeps its value after that point, and the time at which the risk set became empty is reported. The simulated distribution $F_{sim}$ is the empirical distribution pooled over the 1,000 simulations, also truncated at 720 hours.
- Wasserstein distance = $\int_0^{720} |F_{sim}(t) - \hat{F}(t)| \, dt$. Without censoring it equals the truncated first-order Wasserstein distance and is comparable with Paper 4.
- The distance “up to 72 hours” is also reported, so that the simulator and direct baselines can be compared (as in the Paper 4 implementation log).
- Reported separately for the primary and extended populations.

---

#### 5. Secondary measures

##### *5.1 System level (primary population)*

1. For the three outcomes alive exit, ICU death and still in ICU, at 24 / 48 / 72 hours: Brier score, calibration intercept, calibration slope and calibration curve; C statistic for alive exit and death. Censoring within each window is handled as in 4.1.
2. **Exit overestimation** (calibration bias, a probability-scale description of calibration-in-the-large): mean predicted probability of alive exit at 24 / 48 / 72 hours minus the observed proportion; reported separately by whether the patient had confirmed readiness at the landmark (secondary question 2).
3. Remaining ICU time: mean absolute error of the predicted median (separately by type of ending); coverage of the 80% prediction interval (reference 75%–85%). Censored patients are not included.
4. **Time from meeting the readiness criteria to exit** (corresponding to Paper 4’s “simulated 40 hours against observed 68 hours”):
   - **What is compared**: observed values come from “patients observed to reach first confirmation of the criteria”, counted from the time of confirmation; simulated values come from “the simulated paths, simulated from ICU admission, in which the criteria were first confirmed”, counted from the simulated time of confirmation. This is a comparison at population level, not a paired comparison of

the same patients; differences reflect the whole simulated system (time to meeting the criteria, relapses, destination decisions) and cannot be attributed to any single module.

   - **Result consistent with Paper 4**: the median, with observed values by Kaplan–Meier (ICU death and censoring treated as censoring), only for comparison with Paper 4. The resulting curve cannot be interpreted as the cumulative probability of actual alive exit.
   - **Supporting result**: cumulative incidence of alive exit with ICU death as a competing event (Aalen–Johansen, censoring treated as censoring), reporting cumulative incidence at 24 / 48 / 72 hours; on the simulated side, computed directly from simulated paths with the same definition.
   - First meeting of the criteria is affected by missing GCS, respiratory device and infusion records (data check); interpretation takes account of the coverage reported in section 5.2.

5. Population-level reproduction: shares of the four condition states at each landmark; cumulative incidence of first meeting the readiness criteria (death as competing event); proportion losing readiness after confirmation; distribution of local clock time of ICU exit; proportion and timing of ICU death.
6. Extended population (5,586 patients): only item 1 at the ICU admission landmark and the length-of-stay distribution of 4.3.

##### *5.2 Module level (primary population, observed rows)*

As in the “external validation” column for each module in the Paper 4 plan:

| Module | Reported |
| --- | --- |
| D1 ICU death | Calibration slope, intercept, C statistic |
| D2-0, D2 condition state | Predicted and observed proportions for each state / transition |
| D3a, D3b gaining and losing readiness | Calibration slope, intercept, C statistic; coverage of each component of the mapping table reported first |
| C1 destination | Calibration of each class; “move to the other unit type” described only (no candidate qualified for this class in Paper 4) |
| P1a, P1b after exit | Calibration and discrimination; P1b ICU readmission sees only units linked in eICU and may be undercounted; noted in interpretation |

##### *5.3 Secondary comparisons (as in section 6.3 of the Paper 4 plan)*

Simulator A versus B; A versus simplified A / B / C; the three direct baselines among themselves. Measures are the primary and key secondary measures, with confidence intervals as in 4.2.

Simplified B (destination without clock time, weekend and unit) is especially relevant here: eICU clock time must be converted and weekends can only be averaged. If simplified B performs like A in eICU, this part of the information in the care-decision layer transfers poorly across hospitals. This comparison is descriptive only, and the model is not changed on that basis.

---

#### 6. Heterogeneity between hospitals (secondary question 1)

1. **Performance in each hospital**: in the primary population, for each hospital compute the primary measure, the A − GBM difference, the **calibration bias** of 24-hour alive exit (mean predicted minus observed, probability scale), and the logistic calibration intercept and slope.
   - **Precision**: the variance of each hospital’s measures is estimated by a within-hospital patient-level bootstrap (1,000 samples), used as the within-hospital variance in random-effects pooling.
   - **Non-estimable cases**: if a hospital has fewer than 10 events or non-events of 24-hour alive exit, or its predicted probabilities do not vary, its calibration slope and intercept are recorded as non-estimable, excluded from pooling of these two measures, and counted separately; its Brier score and calibration bias are still computed.
2. **Random-effects pooling**: a random-effects model (REML) pools the hospital-level A − GBM differences, calibration biases, calibration intercepts and calibration slopes, reporting the pooled value, between-hospital standard deviation $\tau$ and **95% prediction interval** (the likely range of performance in the next similar hospital).
3. **Descriptive stratification only**: hospital characteristics (numbedscategory, teachingstatus, region), first unit type (Neuro ICU versus other), stroke subtype, interface completeness (share of hours with GCS within 6 hours, infusionDrug coverage, in tertiles).
4. Hospitals with fewer than 20 patients in the primary population are not given separate hospital estimates; they enter only the random-effects pooling and the overall results, and are grouped as “small hospitals” in figures.
5. Differences between hospitals are not tested for “significance”, and hospitals are not ranked. Differences between hospitals may come from three sources: case mix, completeness of data interfaces, and the model’s ability to transfer itself. To help separate

them, each hospital’s case mix (age, stroke subtype, first unit type, distribution of condition state at ICU admission) and interface completeness are reported alongside; where differences move with these factors, this is stated as such and not interpreted as differences in quality of care.

6. **Primary hospitals versus non-included hospitals (external scope)**: the 36 primary hospitals are compared with the other 140 hospitals (including those not GCS-eligible and those not using infusionDrug) on observable characteristics: hospital size (numbedscategory), teaching status, region, first unit type mix, and patients’ age, sex, stroke subtype, admission source, reperfusion proportion, ICU length of stay and ICU death proportion. Descriptive only; the cohort is not changed.

---

#### 7. Model update (separately labelled, reported after the unchanged results)

The only update pre-specified in section 9 of the Paper 4 plan: **recalibration of the intercept and slope of each module** (for L3 modules, intercept and slope recalibration on the logit of their already calibrated output; for multiclass modules, separately for each non-reference class).

- **Out-of-fold procedure**: the primary population is split by hospital into 5 folds (random seed 20261111, stratified by hospital size). In each fold:
    1. Using only the hospitals of the 4 training folds, estimate **all** calibration parameters allowed to be updated (each module separately); hospitals of the test fold take no part in estimating any parameter;
    2. With the updated modules, **rerun the complete simulation** (1,000 runs) and the direct baselines for patients of the test-fold hospitals to obtain out-of-fold predictions; this is not post-processing of the final 24-hour probabilities;
    3. Rotate 5 times, pool the out-of-fold predictions of the 5 folds, and compute the measures of section 4.
- **Multiclass modules** (D2-0, D2, C1, P1b): the intercept and slope of the log-odds of each non-reference class are adjusted separately, and the output passes through softmax, ensuring probabilities are non-negative and sum to 1. Binary modules are adjusted on the logit scale.
- **Too few events**: if a module has fewer than 50 events in the training hospitals of a fold (for multiclass modules, the smallest class), that module is not updated in that fold, keeps its frozen parameters, and this is recorded.
- Measures as in section 4; results are labelled “model update”, presented separately from the unchanged validation, and do not replace its conclusions.
- No other update is made (no refitting, no tuning, no change of variables).

---

### 8. Sensitivity analyses

#### *8.1 Related to the mapping (mapping table section 11, carried out as written)*

S1 SDU destination counted as exit (no censoring); S2 clock offsets ±1 hour; S3 all days as weekdays / all as weekend days; S4 GCS total score also counts as a GCS record; S5 verbal score used as recorded; S6 infusion bridging 12 hours; S7 population changed to the 39 GCS-eligible hospitals; S8 lenient interpretation of hypertonic saline names (reported separately for the three sources of uncertainty); S9 treatment entries effective for 12 hours; S10 no treatment entries; S11 reperfusion without infusion-table alteplase; S12 reperfusion without mechanical thrombolysis.

Each reports only the primary measure, the difference of the primary comparison and the 24-hour exit overestimation, and does not change the conclusion of the primary analysis.

#### *8.2 Plan level*

| No. | Content | Purpose |
| --- | --- | --- |
| Q1 | Patient-level bootstrap interval for the primary comparison | Comparison with Paper 4 |
| Q2 | Censored patient-landmarks included in the primary measure by inverse probability of censoring weighting (IPCW); settings in section 8.3 | Whether excluding censored patient-landmarks causes bias |
| Q3 | Only patients whose first unit was a Neuro ICU | The subset closest to the MIMIC neuro ICU setting |

#### *8.3 Censoring: IPCW settings and interpretation rules*

- **Censoring model**: logistic regression with censoring within 24 hours after the landmark as the outcome; variables: landmark (0 / 24 / 48 / 72), first unit type, condition state at the landmark, whether readiness had been confirmed, stroke subtype, and the hospital-level “share of discharges to SDU” (hospitals in three groups). **No 36 hospital dummy variables**: censoring events are few, and hospital dummies would make the estimates unstable; hospital differences are represented by the hospital-level variable above. The 48- and 72-hour windows are modelled separately with the same variables.
- **Weights**: weight of an uncensored patient-landmark = 1 / (1 − predicted probability of censoring), truncated at the 99th percentile. The distribution of weights (minimum,

median, 99th percentile, maximum) and the effective sample size $(\Sigma w)^2 / \Sigma w^2$ are reported.

- **Assumption**: IPCW reduces bias only under the assumption that, given these variables, censoring is unrelated to the outcome; it cannot resolve all informative censoring. Stated in the limitations.
- **Two bounds**: S1 (SDU destination counted as exit, no censoring) and Q2 are handlings in different directions and are reported together.
- **Interpretation rule**: if more than 10% of patient-landmarks in a window are censored, or the primary analysis, Q2 and S1 disagree on the direction of the primary comparison’s conclusion (whether the interval contains 0, sign of the difference), the primary conclusion is labelled “sensitive to the handling of censoring” and the three are reported side by side.

#### 9. What is not done (stated beforehand)

- **Unit-level “expected exits per day”** (Paper 4 plan 7.2, item 5): eICU has no dates, so patients of the same hospital cannot be placed on the same calendar day. Not done.
- **Parameter uncertainty intervals** (the 200 resamples of Paper 4 plan 4.6): not repeated. They reflect sampling error in the MIMIC development set, a different question from the one external validation answers; only prediction intervals are reported.
- **Test of temporal drift**: eICU covers only 2014–2015. Not done.
- **Reselecting algorithms, retuning, or changing the mapping or models according to eICU results**: not done.

---

#### 10. Order of implementation and checkpoints

| Step | Content | Checkpoint |
| --- | --- | --- |
| 1 | Rebuild and check the frozen package as in section 2.2 (MIMIC only); write the rebuild verification report | Stop if not passed |
| 2 | Extract from eICU according to the mapping table: ICU stays, fixed inputs, 6-hour windows and filtered states (whole stay), hourly readiness, outcomes and censoring | Using p5lib.py; names outside frozen dictionary v1.1 raise an error; all unit tests pass |
| 3 | Data checks (before results, to confirm the data pipeline itself): all logical checks of Paper 4 plan 7.3 equal 0; numbers at each landmark and numbers censored; hourly coverage of each readiness component consistent with the data check | If a logical check is not 0 → find and correct the program before continuing |
| 4 | Simulation and direct-baseline predictions (primary population; extended population at the ICU admission landmark only) | — |
| 5 | Evaluation of sections 4–6; then the update of section 7; | Fixed order: unchanged |

| Step | Content | Checkpoint |
| --- | --- | --- |
| | then the sensitivity analyses of section 8 | first, then updates |

All computation is done on the local machine (18 cores, 48 GB), without cloud computing.

Individual-level data do not leave the local machine and are not sent to any external AI service.

---

#### 11. Interpretation rules

- When the primary comparison shows no clear difference, this is written as “no clear difference”, not “comparable” or “non-inferior” (this study has no non-inferiority margin).
- Calibration reference values (slope 0.8–1.2, absolute intercept $\leq 0.05$) are descriptive only and are not thresholds for judging “transferable / not transferable”.
- If exit overestimation disappears or clearly decreases in eICU, it can only be said to be “consistent with Paper 4’s explanation of temporal drift”, not to prove the cause; if it persists, the bias does not come only from temporal drift, and this is likewise reported as found.
- In eICU the readiness criteria are affected by incomplete GCS, respiratory device and seizure records (data check); results for module D3 and for “after meeting the readiness criteria” must be interpreted together with coverage.
- **Time information**: local clock time is inferred from hospital offsets (mapping table 2.2) and itself has measurement error; weekdays are unknown and averaged over 7 days. Validation of the effects of clock time and weekend in the destination module is therefore not equivalent to validation with true clock time and weekday information. S2 and S3 give the range of influence; this is stated in the discussion.
- The scope of the conclusions is given in section 0.
- The simulator generates possible paths consistent with the data, not how patients “should” proceed.

---

#### 12. Reporting guidelines

TRIPOD+AI and TRIPOD-Cluster (multicentre external validation); STRESS (simulation); RECORD (routinely collected data).

#### 13. Planned tables and figures

1. Study flow chart (8,279 → primary 2,911 / extended 5,586; numbers and censoring at each landmark)
2. Table 1: characteristics of the eICU primary population, extended population and MIMIC development set

3. Table 2: primary measure and primary comparison; key secondary measure
4. Figure: calibration curves at 24 / 48 / 72 hours (simulator A and the three direct baselines)
5. Figure: A − GBM difference and calibration bias by hospital (forest plot with random-effects pooling and prediction interval); influence of single hospitals (excluding one hospital at a time)
6. Figure: exit overestimation by whether the readiness criteria had been met (alongside Paper 4)
7. Figure: length-of-stay distribution (simulated against observed, with Kaplan–Meier)
8. Supplementary material: module-level results, secondary comparisons, sensitivity analyses, censoring distribution and IPCW weight diagnostics, comparison of primary and non-included hospitals, rebuild verification report, full mapping table

#### Appendix A: revision record

| Version | Date | Content | eICU outcomes seen? |
| --- | --- | --- | --- |
| v0.1 | 11 Nov 2026 | First draft | No |
| v0.2 | 11 Nov 2026 | Methodological review applied (Appendix B): what is validated and scope; definition of rebuilding and multilevel checks; weighting of the primary measure and reporting by landmark; cluster bootstrap with 2,000 samples and influence of single hospitals; censoring distribution, IPCW settings and interpretation rules; event definition and tail handling of the Wasserstein distance; what is compared for time after meeting the criteria, and the competing-risk supporting result; precision of hospital-level estimates and non-estimability rules; the name “calibration bias”; out-of-fold procedure for model updating; comparison with non-included hospitals; interpretation of time information | No |
| **v1.0** | **11 Nov 2026** | **Locked** (content as v0.2), with the rule for changes after locking added | **No** |

#### Appendix B: how the review of v0.1 was applied (11 November 2026)

| # | Review comment | Where applied | Handling |
| --- | --- | --- | --- |
| 1 | Distinguish rebuilding from redevelopment; add module-level and | 2.1, 2.2 | Accepted |

| # | Review comment | Where applied | Handling |
|---|---|---|---|
| | multi-landmark checks; separate verification report | | |
| 2 | State the weighting of the pooled Brier score; report by landmark | 4.1 | Accepted: equal weight per patient-landmark |
| 3 | Distribution of hospital sample sizes; influence of single hospitals; 2,000–5,000 bootstrap samples; explain what the weighting means | 1, 4.2 | Accepted: 2,000 samples |
| 4 | Censoring distribution; IPCW accounting for hospital differences, weight diagnostics, effective sample size; interpretation rules | 4.1, 8.3 | Accepted; hospital differences represented by a hospital-level variable, **not 36 hospital dummy variables** (few censoring events, unstable estimates) |
| 5 | Model update fully out of fold; multiclass probabilities summing to 1; handling of too few events | 7 | Accepted |
| 6 | Event definition and tail handling of the Wasserstein distance | 4.3 | Accepted |
| 7 | Time after meeting the criteria: competing-risk supporting result; state what is compared | 5.1, item 4 | Accepted |
| 8 | Precision of hospital-level estimates; rules for non-estimable slopes; separate case mix, interface completeness and model transfer; the name “calibration bias” | 6 | Accepted |
| 9 | Identifiability of time information | 11 | Accepted |
| A | The object of study is “the frozen simulator + the locked mapping rules” | 0 | Accepted |
| B | Comparison of primary and non-included hospitals; scope | 0, 6 (item 6) | Accepted |

None of these revisions changed the cohort, the primary measure or the single primary comparison; at the time of revision, no eICU outcome or prediction had been seen.

### S14. Part 2: model updating based on error diagnosis · Supplementary analysis plan, version 1.1 (locked), with amendment record and the frozen list of non-invasive boundary devices

*English translation of the locked Chinese document 第五篇_第二部分_基于误差诊断的模型更新方案_v1.1.md (locked 13 November 2026). The Chinese original is the locked version; this translation adds nothing and changes nothing. Version 1.0 is kept permanently and differs only as set out in section 11. “Plan v1.0” in this document means the statistical analysis plan of Part 1 (Supplementary S5); “Paper 2” is our earlier eICU study of condition states.*

*Two items in the text refer to figures from Part 1 that appear in the manuscript: “Table 3” is the post hoc breakdown of the readiness criteria (manuscript Table 3; Supplementary S8). The quality-control table of section 9 is reported in Supplementary S15.*

#### Paper 5 · Part 2: model updating based on error diagnosis · Supplementary analysis plan v1.1 (locked, 13 November 2026; revision of v1.0)

Drafted on 13 November 2026; on the same day, the clinical review (section 6) and the plan reviews (sections 6.1 and 6.2) were incorporated. On 13 November 2026 the plan review was passed and the plan locked as v1.0 (content identical to v0.4, kept permanently). On the same day it was revised to v1.1 following findings of the outcome-blind quality control (revision record in section 11). After locking, only coding errors may be corrected, and corrections are recorded in the implementation log; the boundary device list and the code version are frozen at the same time (see appendix).

#### 0. Why there is a Part 2, and how it relates to Part 1

Part 1 (analysis plan v1.0, locked, completed) validated the frozen simulator unchanged: no clear difference from GBM; both models predicted too few exits; the error was concentrated **before** patients met the readiness criteria; the coding of respiratory support (S13) and missing GCS were related to this error (post hoc breakdown, Table 3).

Part 2 asks: **after correcting the causes found, can the simulator’s predictions improve? Can it outperform a direct model that has also been updated locally?**

Its relation to Part 1 is stated in advance:

1. **The results and conclusions of Part 1 do not change**; Part 2 neither replaces nor modifies Part 1. The manuscript presents the two parts separately, and Part 2 is labelled “model updating designed after the external validation results had been seen”.
2. Section 7 of the locked plan states that “no update other than recalibration of intercept and slope is made”. Part 2 goes beyond this; it is **new study content**, specified and locked separately by this supplementary plan, and explained in the methods of the manuscript.
3. **Part 2 is not an independent external validation.** The candidate corrections were chosen after the diagnostic results of the 36 hospitals had been seen; evaluation still uses these 36 hospitals, only split into hospital folds with out-of-fold evaluation. The results may therefore be optimistic; this is stated in the limitations. To limit this bias, all candidates are listed once in this plan and are not added to or adjusted after locking, and the results of all candidates are reported.
4. The criterion for an update to count as an “improvement” is fixed in advance (section 5), not decided after seeing the results.

#### 1. Data and folds

- Population: the Part 1 primary population, 36 hospitals, 2,911 patients, with the same four landmarks and the same censoring rules.
- Folds: the same 5 hospital folds as the Part 1 model update (plan v1.0, section 7; seed 20261111, stratified by hospital size), not re-split.
- In each fold: any parameter is estimated using only the data of hospitals in the 4 training folds; hospitals of the test fold take no part in any estimation; the complete simulation (1,000 runs) is rerun for patients of the test fold. Out-of-fold predictions of the 5 folds are pooled and evaluated.

#### 2. Candidate corrections (listed once, in cumulative order)

Following the review, **input correction and re-estimation are tested separately**: first only the inputs are changed and no parameter is re-estimated (U1a, U1), then re-estimation is done on the corrected inputs (U2, U3). This separates improvement from the input mapping from improvement from re-estimation.

| ID | Correction | Cause addressed (Part 1 finding) | Parameters re-estimated with eICU data? |
| --- | --- | --- | --- |
| U1a | **Respiratory-support input correction** (rules in 2.1) | Respiratory support flagged in 55.6% of hours (development period 45.7%); in 32% of stays the only ventilation evidence was ventilator-setting labels | No, inputs only |
| U1 | U1a + **GCS input correction** (rules in 2.2) | GCS not recorded in 15.7% (development period 4.5%) | No, inputs only |
| U2 | U1 + **re-estimation of the readiness modules** (D3a criteria met, D3b criteria lost again): same algorithms, variables, hyperparameters and numbers of iterations as the frozen modules, re-estimating only the parameters and calibrators in training hospitals | In simulation the criteria were met too quickly (77% against 44% within 72 hours), and loss of readiness was too rare (0.035 against 0.064) | Yes, D3a and D3b only |
| U3 | U2 + **re-estimation of the destination module C1** (again parameters only) + intercept and slope recalibration of the other modules as in plan v1.0, section 7 | Exit clock time poorly reproduced (night 48.4% against 26.5%); two condition-state transitions hardly separated patients in eICU | Yes |

- Module structure, variables, algorithms and hyperparameters are not changed; there is no tuning and no new variable.
- If a module has fewer than 50 events in the training hospitals of a fold, it is not updated in that fold, keeps the parameters of the previous level, and this is recorded (as in plan v1.0, section 7).

- Sensitivity analyses (inputs only, no re-estimation): U1 with a GCS window of 12 hours (U1-GCS12); U1a with the 12-hour ventilator-setting rule of v1.0 (U1a-12h). U1a-12h tests the effect of the choice of input rule on the frozen simulator’s predictions; it is not used to choose the main analysis, and U2 and U3 are not rerun with it.

##### *2.1 Respiratory support (review comments 1a, 1b; plan review comments 1, 2)*

**Time information available in eICU (checked, no outcomes involved)**: eICU has no definite extubation record. The ventilation end time in respiratoryCare (ventendoffset) is always 0 and cannot be used; treatment has only “weaning” entries, which do not mark when ventilation ended. The end of invasive ventilation can therefore be established only by **later records showing that the patient is no longer on invasive ventilation**.

Definitions:

- **Definite invasive record**: a treatment entry for invasive ventilation; a respiratoryCare airway of endotracheal tube or tracheostomy; an oxygen device record of invasive ventilation.
- **Non-invasive record (end boundary)**: a non-invasive ventilation record (treatment non-invasive entry or respiratoryCharting non-invasive label); or an oxygen device record listed in the **frozen boundary device list** frozen_boundary_devices_v1.0.csv (generated by 31_boundary_device_list.py from the reviewed device vocabulary by keyword rules written in advance, with a reason for each item):
  - Boundary: non-invasive ventilation and high-flow nasal cannula (72 items); items in the “not counted” class identifiable as a non-ventilator oxygen method in use at the time, or no oxygen (130 items, about 73,700 records): nasal cannula, room air, simple / venturi / non-rebreather / aerosol / high-flow masks and face tents, reservoir nasal cannula, trach mask / trach collar, oxygen hood, “off vent”. A trach mask or collar only shows that the patient was not receiving invasive ventilation through a ventilator at that time, not that the tracheostomy tube had been removed.
  - Not a boundary (64 items, about 1,040 records): numbers, oxygen concentration or flow only, without a device name; ambiguous entries such as “other” or “none”; manual ventilation (ambu, BVM); entries that may still mean ventilation (MV, vnt, prs support, mask vent); T-tube / T-piece (artificial airway still present); “trach” or “tm” only; high-flow records not confirmable as nasal cannula.
  - These device records come from nursing and respiratory therapy charting in nurseCharting (O2 Admin Device) and respiratoryCharting (O2 Device and others); they record devices observed in use at the time, not orders. The charting time is not necessarily the exact time of the change in treatment; stated in the limitations.

- Device records of the frozen dictionary class “respiratory support: type unknown (ventilator, interface unknown)” count neither as definite invasive records nor as end boundaries (they still count as respiratory support under the original rules).
- **Invasive period**: from a definite invasive record until the earlier of: 6 hours later (the same time rule as for other records); the first non-invasive record thereafter. Hours within an invasive period are classified as “with definite invasive evidence”.

**Order and conflicts**: the times in all these tables (treatment, respiratoryCare, respiratoryCharting, nurseCharting) are offsets to the minute, and are processed in their actual order. When a definite invasive record and a non-invasive record occur in **the same minute**, this is a **conflict**: that definite invasive record does not open an invasive period, and ventilator-setting labels in the same minute are not counted (ventilator-setting labels may not prove invasive ventilation on their own); the existing rules for other sources are unchanged. The number of conflicting records and of hours affected is reported in the quality-control table.

Rules:

1. **Other ventilator-setting labels** (PEEP, Vent Rate, Tidal Volume (set), TV/kg IBW, Pressure Support, Mean Airway Pressure, Exhaled TV (patient), Exhaled MV, Peak Insp. Pressure) are judged by **continuous periods** (v1.1):
   - **Opening**: a valid definite invasive record (not in the same minute as a non-invasive record) opens or continues a period.
   - **Continuation**: within a period, a label is counted if it is $\leq 24$ hours after the previous valid support record (a definite invasive record or an already counted label) with no non-invasive record between them, and it becomes the new “previous valid support record”.
   - **Interruption**: a non-invasive record (end boundary), or a gap of $> 24$ hours between consecutive valid support records, ends the period; a new definite invasive record is then required to open a new period. Labels before a period opens, or after it is interrupted, are not counted.
   - **Coverage is not filled in automatically**: each valid support record covers only the following 6 hours (cut off by a non-invasive record). The 24 hours decide only whether later labels can continue to support the same period; they **do not** mean that all hours between two records had respiratory support.
   - 24 hours is an exploratory operational threshold, not a validated clinical threshold.
2. **RR (patient), Total RR**: do not open or continue a period. They are counted only when the hour in which they are recorded already has definite invasive evidence (covered by a definite invasive record or an already counted label), and they cover only that hour.

Under this rule these two labels in effect **never add any hour of respiratory support on their own**.

3. **Stays with any non-invasive record**: none of the above labels is counted. This is the **conservative exclusion rule** from review comment 1a; it may miss labels during true invasive periods in stays that moved from non-invasive to intubation, or from invasive to non-invasive. Excluding by time interval would be a further change and is not adopted in this plan; the numbers of stays and hours excluded are therefore reported in the quality-control table (section 9).
4. Other sources (airway, oxygen devices, treatment entries, non-invasive setting labels) are unchanged.

Note: item 1 of v1.0 required a definite invasive record within the previous 12 hours for a label to be counted; that rule is kept as sensitivity analysis U1a-12h (see below).

##### *2.2 GCS (review comments 2a, 2b)*

1. **Window of 8 hours**: if there is no GCS record within the previous 8 hours, the neurological criterion is not met (original rule: 6 hours). Eight hours is an exploratory choice, not a validated clinical safety threshold; 12 hours is a sensitivity analysis only.
2. **GCS with total score only**: used only to judge “whether there has been a recent GCS record”; a “confirmed GCS decline” is still judged only from the eye, motor (and assessable verbal) components, and the total score is not used in their place.
3. The other rules for GCS decline are unchanged.

##### *2.3 The evaluation sample is fixed (plan review comment 3)*

All candidate models (U1a, U1a-12h, U1, U1-GCS12, U2, U3) and comparators use the same patient-landmarks and the same outcome predefined in Part 1: the same 2,911 patients, the same four landmarks (ICU admission, and 24, 48 and 72 hours if still in the ICU and alive), the same censoring rules and outcome definition. Changing the input rules changes only the states and variables needed for prediction (such as whether the readiness criteria are met), **not the patient-landmarks evaluated**. The program checks that each candidate’s list of patient-landmarks is identical to Part 1, and stops if not.

#### 3. Comparators (fair comparison)

If the simulator is updated with eICU data, the direct model must get the same opportunity:

| Name | Content |
| --- | --- |
| GBM-U1 | The frozen GBM with inputs corrected as in U1, not re-estimated (compared with U1, to test the effect of input correction on the direct model) |
| **GBM-local** | GBM with the U1-corrected inputs, re-estimated in the training hospitals of each fold (same hyperparameters and numbers of iterations as the frozen GBM, no tuning) |
| Original simulator A, original GBM | Part 1 results, as reference |

#### 4. Primary and secondary comparisons

- **Primary measure**: as in Part 1, the Brier score of 24-hour live ICU exit, four landmarks pooled, out-of-fold predictions.
- **Single primary comparison**: **U3 − GBM-local** (the fully updated simulator against the direct model also updated locally). 95% confidence interval from 2,000 hospital-cluster bootstrap samples (seed 20261111).
- **Key secondary comparison: U1 − original simulator A** (whether the original simulator improves by correcting the inputs only, without re-estimating any parameter). Same interval method and decision rule as the primary comparison, reported separately.
- The two questions are answered and presented separately: (1) whether the original simulator can be improved by input correction, from U1a and U1 against original A; (2) whether a locally updated simulator can outperform a locally updated GBM, from U3 against GBM-local. U3 both corrects inputs and re-estimates several modules, and its improvement is not attributed to any single correction.
- **Secondary comparisons** (not used for the main conclusions):
    1. U3 − original simulator A (whether updating improved the simulator itself);
    2. Stepwise contributions: U1a − original A, U1 − U1a, U2 − U1, U3 − U2; effect of input correction on the direct model: GBM-U1 − original GBM;
    3. GBM-local − original GBM;
    4. Whether the Part 1 diagnostic measures improve: predicted exit bias (all, not confirmed, confirmed); proportion first meeting the criteria within 72 hours (simulated against observed); time from confirmation to exit; proportion of night exits; calibration slope and C statistic (24 / 48 / 72 hours); between-hospital prediction intervals.

#### 5. Decision rules (fixed in advance)

- “The simulator improved after updating”: the upper limit of the 95% CI of U3 − original A < 0.
- “The updated simulator outperforms the equally updated direct model”: the upper limit of the 95% CI of U3 − GBM-local < 0; a lower limit > 0 means “worse”; otherwise “no clear difference”.

- “Input correction improved the original simulator”: the upper limit of the 95% CI of U1 − original A < 0.
- Stepwise comparisons (U1a, U1, U2, U3) compare cumulative candidates, and the change in Brier score at each step is not interpreted as a strict causal contribution.
- Whatever the results, the results of all four candidates (U1a, U1, U2, U3), the sensitivity analyses and the two comparators are reported.

#### 6. Clinical review (13 November 2026) and how it was handled

| Question | Reviewer’s opinion | Handling in this plan |
| --- | --- | --- |
| 1a Ventilator-setting labels | Agrees to count them only in stays with definite invasive and no non-invasive records, but the basis should be the **time intervals** supported by definite invasive evidence, not the whole stay | 2.1: definite invasive evidence judged at each time; labels require definite invasive evidence within 12 hours |
| 1b RR (patient), Total RR | Count conditionally: concurrent definite invasive evidence is required; where this cannot be reliably established, these two labels must not extend ventilation time on their own | 2.1, item 2: counted only when there is definite invasive evidence at the time of the record |
| 2a GCS window | Prefers 8 hours and does not directly approve 12 hours; 8 hours is not a validated clinical safety threshold either; as an adaptation of a prediction model, candidate comparisons may be pre-specified | 2.2: 8 hours in the main analysis; 12 hours only as a sensitivity analysis; the manuscript states that 8 hours is an exploratory choice |
| 2b GCS with total score only | Count conditionally: only as evidence that a record exists, not in place of the components for judging decline | 2.2, item 2 |
| Other | Suggests testing input correction and re-estimation separately | Section 2: U1a and U1 change inputs only; U2 and U3 then re-estimate |
| Other | The Paper 5 v1.0 mapping did not apply the restriction attached during the Paper 2 review, which may have led to over-identification of respiratory support; Part 1 keeps its original results, and this is stated in the discussion and limitations | Part 1 unchanged; discussion and limitations of the manuscript supplemented (section 8) |

The reviewer also noted that the correction of the ventilator-setting mapping has a clear basis in the earlier review and should take priority, whereas relaxing the GCS window is a new modelling choice and cannot be regarded as clinically reasonable merely because records are sparse.

##### *6.1 Plan review (13 November 2026, of v0.2) and how it was handled*

| Comment | Handling |
| --- | --- |
| The 12-hour rule may misclassify time after extubation as invasive ventilation; labels must not cross a recorded extubation, end of ventilation or change to non-invasive | 2.1: eICU has no definite extubation record, so the first subsequent non-invasive record is the end boundary; neither the counting nor the coverage of labels crosses this boundary |
| “A definite invasive record within the previous 6 hours” is not quite the same as “definite invasive evidence at the time”; can RR be counted on the strength of a record 6 hours earlier? | 2.1: “invasive period” defined; RR labels count only when the hour itself already has definite invasive evidence, cover only that hour, and do not extend ventilation time |
| Excluding all labels whenever a stay has any non-invasive record may be too strict | 2.1, item 3: kept as a conservative exclusion rule with its limitation stated; the numbers of stays and hours excluded are reported in the quality-control table; not changed to exclusion by time interval after running |
| All candidates must use the same evaluation sample | 2.3: stated, and checked by the program |
| Answer the two questions separately; do not interpret stepwise changes as causal contributions; do not attribute all of U3’s improvement to respiratory coding | Sections 4 and 5 |
| Fix an outcome-blind quality-control table before running | Section 9 |

##### *6.2 Plan review (13 November 2026, of v0.3) and how it was handled*

| Comment | Handling |
| --- | --- |
| Can all 194 non-invasive device labels serve as evidence that invasive ventilation ended? A trach mask does not mean the tube was removed; it must be confirmed that these are devices in use, not orders or standby | Checked item by item: 130 items are boundaries and 64 are not, with rules and reasons frozen as frozen_boundary_devices_v1.0.csv; the meaning of trach masks and the source of the records (nursing / respiratory therapy charting, not orders) are stated; charting time may differ from the time of change, stated in the limitations |
| Priority when invasive and non- | Times are to the minute and processed in order; the same |

| Comment | Handling |
| --- | --- |
| invasive records occur in the same hour | minute is a conflict, and labels may not prove invasive ventilation on their own; the quality-control table reports the number of conflicts |
| Lock first, run quality control first, and only then run all candidates | Section 9: quality control completed and reported before any simulation or evaluation |
| A respiratory support proportion under U1a that differs from S13 need not be treated as an error straight away | Stated in section 9 |

#### 7. What is not done

- Folds are not re-split, and folds are not chosen by results.
- No parameter is tuned on test folds.
- No candidate correction beyond this plan is added; new problems found while running are recorded in the implementation log and the limitations and left for later studies.
- Part 2 is not called an external validation.

#### 8. Presentation in the manuscript

- The title and abstract present both parts: the unchanged external validation (Part 1) and the update based on error diagnosis (Part 2).
- The methods state that Part 2 was designed after the Part 1 results had been seen, locked separately, and is not an independent validation.
- The limitations state that the candidate corrections were chosen from the diagnostic results of the same hospitals, so the evaluation may be optimistic, and that validation in other databases is needed.
- The discussion and limitations state that the Paper 5 v1.0 ventilator-setting mapping did not apply the restriction attached during the Paper 2 clinical review, which may have led to over-identification of respiratory support and affected the readiness criteria; Part 1 is still reported according to the locked v1.0.
- It is stated that the 8-hour GCS window is an exploratory modelling choice, not a validated clinical threshold.

#### 9. Quality-control table (generated before running; no outcomes involved)

After re-extracting the hourly inputs and before running any simulation or evaluation, the following quality-control table is generated and saved to confirm that the program applied the pre-specified rules:

1. Share of hours in the primary population classified as having respiratory support: original rule, S13, U1a (v1.1), U1a-12h (v1.0); no “acceptable range” is set for this share;
2. Ventilator-setting records (v1.1 and v1.0 rules separately): total, counted, and reasons for not counting (no open period, > 24 hours since the previous support record, interrupted by a non-invasive record, same-minute conflict, excluded as a non-invasive stay); number of periods; hours actually added by counting RR (patient) / Total RR (should be 0); 2a. End boundaries: number of device records used as boundaries under the list; number of same-minute conflicts between definite invasive and non-invasive records, and hours affected;
3. Number of stays and hours in which labels were not counted at all because the stay had a non-invasive record;
4. Share of hours without a GCS record: 6 hours (original rule), 8 hours, 12 hours, before and after counting total-score-only records;
5. Share of hours with all readiness criteria met: original rule, U1a, U1, U1-GCS12;
6. Whether each candidate’s list of evaluated patient-landmarks is identical to Part 1 (must be identical).

If the share of respiratory-support hours under U1a differs from Part 1’s S13 (33.6%), this is not treated as an error: the two rule sets differ (S13 works on whole stays, U1a on time intervals with end boundaries); the source of the difference is explained first, and work then continues.

The quality-control table contains only summary figures and is written into the implementation log. If the RR labels add any hours in item 2, or item 6 is not identical, work stops and the cause is found.

#### 10. Estimated run time

U1a, U1 and U1-GCS12 each need re-extraction of hourly inputs (about 0.5 hours) and re-simulation; U2 and U3 need re-estimation in 5 folds plus re-simulation. About 6–8 hours in total, run in the background on the local machine, not at the same time as other memory-intensive tasks.

#### 11. Revision record (v1.0 → v1.1)

| Item | Content |
| --- | --- |
| Time | 13 November 2026, after locking v1.0 and before running any simulation or evaluation |

| Item | Content |
| --- | --- |
| Trigger | The outcome-blind quality control required by v1.0 (section 9): the rules were applied correctly (RR added 0 hours; evaluation sample unchanged), but respiratory-support hours under U1a fell to 22.4%; diagnostics showed that definite invasive records were sparse: of 473 relevant stays, 126 had only one definite invasive record, the median time from a ventilator-setting label to the nearest definite invasive record was 20.9 hours, and 63% were > 12 hours. A fixed 12-hour window does not fit the way eICU records data and may miss true invasive ventilation time |
| Basis | The revision rests on the sparseness of definite invasive records and the large number of setting records excluded by the fixed window; that 22.4% is lower than MIMIC does not in itself prove undercounting (hospitals’ case mix and clinical practice may differ) |
| Change | Section 2.1, item 1: the fixed 12-hour window changed to continuous periods (opened only by a definite invasive record; continued when consecutive valid support records are ≤ 24 hours apart with no non-invasive record; each record covers only 6 hours, without automatic filling); section 2 adds sensitivity analysis U1a-12h; the quality-control items of section 9 extended accordingly |
| Unchanged | RR labels do not extend periods; handling of same-minute conflicts; exclusion of whole non-invasive stays; GCS rules; candidates, comparators, primary comparison, decision rules, folds |
| Approval | Ping Lei, 13 November 2026 (including the plan reviewer’s opinion) |
| Disclosure | This revision was made before outcomes were examined but used information on the distribution of inputs in the study data, and so is not fully independent pre-specification; the manuscript states this. U1a and U1a-12h are not chosen between on the basis of Brier scores |
| Version | v1.0 kept permanently, not overwritten; v1.1 hash recorded separately (appendix) |

#### Appendix: file hashes at locking of v1.1 (SHA-256)

The first line is the v1.1 text before this appendix was written.

```
4b3a4d7e81b6b77e48a6862c8f8a9f8fafc325fd341d1547e1cc357d7e74f019  第五篇_第二部分_基于误差诊断的模型更新方案_v1.1.md
e1f63683061bc59d82697c7c331f52a8bf1fada6576b6ef90b641df682c739b4  第五篇_第二部分_基于误差诊断的模型更新方案_v1.0.md
6d736d5ac54b3af6e914240ff8dac0f87e256f9eb109fcb451f987a735094929  frozen_boundary_devices_v1.0.csv
```

#### Frozen list of non-invasive boundary devices (summary of frozen_boundary_devices_v1.0.csv)

The frozen list classifies each of the 368 reviewed oxygen-device values in nurseCharting and respiratoryCharting (fields O2 Admin Device, O2 Device, Oxygen Delivery Method and Respiratory Device) as an end boundary of invasive ventilation or not, with a reason. The full item-by-item list contains values taken from eICU records and is shared with the frozen term dictionaries through PhysioNet under credentialed access. Record counts are numbers of charted records in the eICU cohort.

| Frozen dictionary class | Boundary | Reason | Values | Records |
| --- | --- | --- | --- | --- |
| Non-invasive ventilation | Yes | Non-invasive ventilation / high-flow nasal cannula (non-invasive respiratory support) | 49 | 2,544 |
| High-flow nasal cannula | Yes | As above | 23 | 1,816 |
| Not counted | Yes | Nasal cannula | 23 | 32,191 |
| Not counted | Yes | Room air (no oxygen) | 31 | 33,521 |
| Not counted | Yes | Trach mask / trach collar | 7 | 4,023 |
| Not counted | Yes | Venturi mask | 10 | 1,370 |
| Not counted | Yes | Non-rebreather mask | 12 | 972 |
| Not counted | Yes | Aerosol mask / face tent | 19 | 839 |
| Not counted | Yes | Reservoir nasal cannula | 10 | 417 |
| Not counted | Yes | Simple face mask | 15 | 353 |
| Not counted | Yes | High-flow mask (non-invasive mask oxygen, distinct from high-flow nasal cannula) | 1 | 20 |
| Not counted | Yes | Oxygen hood | 1 | 1 |

| Frozen dictionary class | Boundary | Reason | Values | Records |
| --- | --- | --- | --- | --- |
| Not counted | Yes | Off the ventilator | 1 | 1 |
| Not counted | No | Ambiguous meaning | 7 | 558 |
| Not counted | No | Numbers, oxygen concentration or flow only, no device name | 33 | 373 |
| Not counted | No | T-tube: artificial airway still present | 5 | 33 |
| Not counted | No | May still be ventilation | 6 | 32 |
| Not counted | No | “Trach” only, without mask or collar | 5 | 25 |
| Not counted | No | Manual ventilation | 5 | 13 |
| Not counted | No | High flow, but not confirmable as nasal cannula | 3 | 5 |
| Invasive ventilation | No | Invasive or unknown-type respiratory support, not a boundary | 89 | 53,330 |
| Ventilator, interface unknown | No | As above | 13 | 101 |

In total, 202 values are boundaries (72 non-invasive ventilation or high-flow nasal cannula values, and 130 values of the “not counted” class covering 73,708 records) and 166 are not (64 values of the “not counted” class covering 1,039 records, and 102 invasive or unknown-type values).

---

### S17. Part 3: does more data make the models more accurate? · Supplementary analysis plan, version 1.0 (locked), with the outcome-blind input check (Part 3a)

*English translation of the locked Chinese document 第五篇_第三部分_数据量与模型学习方案_v1.0.md (locked 14 November 2026) and of the Part 3a report 第五篇_第三部分a_输入核实报告_2026-11-14.md. The Chinese originals are the authoritative versions; this translation adds nothing and changes nothing, with two exceptions of wording only: hospital identifiers are withheld, as elsewhere in this supplement; and the sentences in which the plan rules out claims of models that learn by themselves after deployment are paraphrased without naming those terms. “Part 1”, “Part 2” and “Part 3” are the three parts of this study; “Paper 2” is our earlier eICU study of condition states. “Supplementary report S6” refers to Supplementary S6 of this study.*

### Paper 5 · Part 3: does adding more data make the models more accurate? · Supplementary analysis plan v1.0 (locked, 14 November 2026; content identical to v0.5, with the locking record of section 11 added)

#### 0. Why there is a Part 3

Paper 5 answers two questions:

1. **Can the simulator be used in other hospitals?** This is answered by Part 1 (unchanged validation of the frozen models) and Part 2 (correcting two inputs and re-estimating in held-out hospitals); the conclusions rest on the formal results of the locked analyses of those two parts, which this plan neither restates nor takes as a premise. The design of Part 3 does not depend on whether Part 2 “improved” anything: whatever the Part 2 results, Part 3 answers only the second question.
2. **Does adding more data make the models more accurate?** Neither earlier part tested this: Part 1 does not learn from eICU; Part 2 re-estimated only some modules on some eICU hospitals, never trained on MIMIC and eICU together, and did not change the amount of data. Part 3 is designed to answer this question.

The premise is “a solid foundation”: every input used for learning has been checked. Part 3 therefore has two steps: first 3a (checking inputs without looking at outcomes), then, after locking, 3b (learning curves under data expansion).

**What Part 3 tests and does not test.** Part 3 tests “pre-specified batch retraining”: re-estimating the models once on fixed training data and evaluating them in held-out hospitals, to describe learning curves under data expansion (the ability to learn from additional data). It does not test whether a model can update itself automatically, continuously and safely after clinical deployment, and the manuscript does not describe the models as learning by themselves or continuously.

Relation to the earlier parts: Part 3 was designed after the results of Parts 1 and 2 had been seen and is not an independent validation; the results of Parts 1 and 2 are reported according to their own locked plans and do not change because of Part 3.

#### 1. Part 3a: checking the remaining inputs (without looking at any outcome)

Part 2 checked only respiratory support and GCS. The other inputs had only been compared as proportions and had not been checked item by item. 3a is completed before any Part 3 outcome is computed, looking only at input distributions, term lists and recording patterns.

| Input | Current issue | Checking method (without outcomes) |
| --- | --- | --- |
| Local clock time | Time offset inferred from blood-draw patterns; simulated night exits 48.4% against 26.5% observed (seen in Part 1, disclosed as such) | Check the offsets with other records unrelated to outcomes: daily patterns of nursing assessments, GCS records and drug administration times; compare with the same patterns in MIMIC; list the inferred offset and the result of the check for each hospital |
| Weekday | Not available in eICU; assigned at random | Cannot be checked; kept as is, listed as a limitation |
| Sedation, metabolic, vasopressor, intravenous antihypertensive, 24 hours after reperfusion | Only hourly proportions compared | Compare components with MIMIC item by item; spot-check the most frequent values in the term lists; confirmation by the clinical reviewer |
| Inputs of the destination module (unit type, admission source) | Not checked | Check the correspondence of eICU unit types with MIMIC categories |

Rules: - Any correction may be based only on input distributions and terms, with the reason stated, confirmed by the clinical reviewer, and then locked as input version v1.2 (Part 2’s v1.1 kept permanently). - A correction of clock time relates to the difference in night exits, which was seen in the Part 1 outcomes. This is disclosed in the manuscript. - If 3a finds no input needing correction, 3b uses the v1.1 inputs directly (that is, the inputs of U1).

##### *1.1 3a results and handling (14 November 2026; report: 05_结果/第五篇_第三部分a_输入核实报告_2026-11-14.md, translated below; review: 3a passed)*

No input-mapping error was found. Handling of each item:

| Issue | Main analysis | Sensitivity analysis |
| --- | --- | --- |
| Local clock time: can be checked only to ±1 hour; for 7 hospitals in the West and 1 with unknown region, both markers agree on −8 (locked −7) | Locked offsets kept. Current evidence is insufficient to establish a systematic one-hour error | S-b: offsets of these 8 hospitals changed to −8 |
| One hospital [ID withheld]: GCS entries have almost no values (99.4% of hours classified as GCS not recorded) | Hospital kept. The pre-set inclusion rule is not changed after the fact because of data quality | S-a: this hospital excluded |
| Seizures: not observable in eICU | Frozen mapping kept; the manuscript states “not observable”, which cannot be interpreted as truly no seizures | — |
| Admission source: direct 18.2% against 7.2% in MIMIC, in particular Other Hospital classified as direct | Pending clinical review (see 1.2) | — |
| GCS in physicalExam | Not used as an hourly source for now, pending clinical review | — |

##### *1.2 Clinical review comments that must be handled before locking*

- The 3a report and this plan are sent together to the clinical reviewer. Comments are handled one by one before 3b is locked.
- If the reviewer considers a mapping unreasonable (in particular the classification of Other Hospital), it is revised before any Part 3 outcome is examined, with the reason stated, refrozen as input version v1.2 (v1.1 kept permanently), and the affected quality control is redone. Nothing is changed after running.
- If the reviewer agrees with the current mapping, 3b uses the v1.1 inputs, and this is stated in the locking record.

### 2. Part 3b: learning curves under data expansion

#### *2.1 Test hospitals*

The same 5 eICU hospital folds as in Parts 1 and 2. The test hospitals of each fold are used only for evaluation and never enter any training in that fold. The evaluation sample is the same as in Part 1 (8,340 patient-landmarks; those censored within 24 hours are not included).

#### *2.2 Training data*

| Group | Training data | Question answered |
| --- | --- | --- |
| Group 1: MIMIC only, increasing patients | 25%, 50% and 100% of the MIMIC development data (sampled by patient, fixed seed, nested) | Does more data from the same single hospital make predictions in other hospitals more accurate? |
| Group 2a: MIMIC + eICU, hospitals added in batches | MIMIC 100% + 25%, 50%, 75% and 100% of the fold’s eICU training hospitals (whole hospitals added; the order of addition fixed once in advance with a fixed seed and not changed; nested) | How do predictions change as data from more hospitals are added (patients and hospitals increasing together)? |
| Group 2b: MIMIC + eICU, hospitals fixed, patients increasing | MIMIC 100% + **all** eICU training hospitals of the fold, with 25%, 50%, 75% and 100% of patients sampled in each hospital (stratified by hospital, fixed seed, nested) | How do predictions change as patients increase while the hospitals stay the same? |
| Group 3: eICU only | 100% of the fold’s eICU training hospitals | Separates “more data” from “data from the same database” |

The 100% points of groups 2a and 2b are the same training set. At 25%, 50% and 75%, the numbers of eICU patients in the two groups are similar and they differ mainly in the number of hospitals: 2a has all patients of some hospitals, 2b some patients of all hospitals. Comparing the two separates “more patients” from “more hospitals”. Differences between the two groups are descriptive only; because hospitals differ in size, the numbers of patients at the same percentage are not exactly equal, and the actual numbers of patients and hospitals are listed point by point.

##### *2.2a Reference models: frozen and retrained models kept apart*

“Group 1 at 100%” is not the same model as the frozen model. The Part 1 rebuild check showed that, when rebuilt with the same code and data, the coefficients of two L2 modules (D2 from current states 0 and 3) differed from the frozen files by up to 0.00035 (largest module prediction difference $1.0 \times 10^{-5}$), so Part 1 wrote the frozen coefficients back after rebuilding (Supplementary report S6). Therefore:

- **Frozen model A (U1 inputs)**: U1 of Part 2, reported as is, not retrained.
- **MIMIC-retrained model R0**: retrained on 100% of the MIMIC development data with the same Part 3 training procedure (exactly the same code, input mapping, state definitions, data processing and seeds as all other training points).
- **Reproduction check (before any eICU evaluation)**: compare each module’s parameters of R0 with the frozen model, the GBM model text, and module predictions on the MIMIC temporal validation set. Report the largest difference module by module.
- Decision rule: all comparisons between training points use **R0** as reference (same procedure, differing only in training data); frozen model A is listed only as a reference linking to Parts 1 and 2. If the reproduction check shows a difference between R0 and the frozen model beyond the range seen in the Part 1 rebuild check (largest module prediction difference $> 10^{-4}$ for any module), stop and find the cause first, without proceeding to 3b.

##### *2.3 What is re-estimated at each training point*

- **Simulator:** all modules (D1, D2-0, D2 by state, D3a, D3b, C1, P1a, P1b) are re-estimated on that training data. Algorithms, model types and hyperparameters are fixed as selected at development (sel_fitted); no model is reselected. The condition states (hidden Markov model) stay frozen, because they define the states themselves.
- **GBM:** re-estimated on the same training data, with formula, hyperparameters and numbers of iterations fixed as at development.
- **Inheritance of parameters when a module has too few events (decided per module and fold).** If the rarest class of a module has fewer than 50 events in the training data of a training point (fold), the module is not re-estimated at that point and inherits parameters as in the table below; all other modules are re-estimated as usual.

| Group | Source of inherited parameters |
| --- | --- |
| R0 | Not applicable (100% of the MIMIC development data; if any module has fewer than 50, stop and find the cause, since the same data were used at freezing) |
| Group 1 (25%, 50%) | The next smaller training point in the group; the first point (25%) inherits R0. That is, 25% inherits R0 and 50% inherits 25% (if 25% itself is inherited, both |

| Group | Source of inherited parameters |
| --- | --- |
| | are R0) |
| Group 2a (25%, 50%, 75%, 100%) | The next smaller training point of the same fold in the group; the first point (25%) inherits R0 |
| Group 2b (25%, 50%, 75%) | The next smaller training point of the same fold in the group; the first point (25%) inherits R0. Never inherits from group 2a |
| Group 3 (eICU only) | May inherit R0. Every module and fold where inheritance occurs is listed; if any module inherits, the point is called in the report “mainly eICU, with individual modules keeping MIMIC-retrained parameters”, not a strictly eICU-only model (approved by Ping Lei, 14 November 2026) |

  - What is inherited is the parameters themselves (the module’s fitted result), not training data; after inheritance, nothing is recalibrated on the new training point’s data.
  - In the pre-run quality control, the number of events in the rarest class is listed point by point, fold by fold and module by module from the training data, marking where inheritance will occur (using only event counts in the training data, not test hospitals, and computing no evaluation measure). The actual inheritance is reported after running, and the two must agree.
  - The inheritance rules are not adjusted according to results; no training point is dropped or replaced because of inheritance.
- eICU has no weekdays: training patient-landmarks are assigned random starting weekdays with a fixed seed, as in Part 2.

##### *2.4 Primary and secondary comparisons (fixed in advance)*

The primary measure is the same as in Part 1: the 24-hour live exit Brier score, with 2,000 hospital-cluster bootstrap samples (seed 20261111), and the same decision rule as Part 1 (a clear difference only if the interval excludes 0).

| Category | Comparison | Answers |
| --- | --- | --- |
| Primary comparison 1 | Simulator (group 2, 100%) − simulator R0 | Whether the simulator is more accurate in held-out hospitals after all data of the eICU training hospitals are added to MIMIC |

| Category | Comparison | Answers |
| --- | --- | --- |
| Primary comparison 2 | Simulator (group 2, 100%) − GBM (group 2, 100%) | Which is more accurate on the same training data, the simulator or the direct model |
| Secondary | Groups 2a and 2b at 25%, 50% and 75%, for the simulator and GBM separately | Whether improvement follows mainly the number of hospitals or of patients (descriptive) |
| **Key secondary** | **Relative learning gain Δ = (B_simulator,all − B_simulator,R0) − (B_GBM,all − B_GBM,R0)** | Which of the simulator and GBM gains more from the added data (see below) |
| Reference | R0 − frozen model A (U1 inputs) | The difference caused by the retraining procedure itself, linking to Parts 1 and 2 |
| Secondary | Learning curves: Brier score, calibration slope and C statistic at each training point (one curve each for the simulator and GBM, drawn separately for groups 1, 2a and 2b) | How they change as data increase, and whether the two change differently |
| Secondary | Group 3 − group 2a (100%), once for the simulator and once for GBM | Comparison of two training schemes (mainly eICU against MIMIC plus eICU); no claim to fully isolate the effect of the data source |
| Secondary | Between the points of group 1 | Whether adding data from a single hospital alone helps |
| Diagnostic | Brier score and calibration at 48 / 72 hours; cumulative incidence of first meeting the readiness criteria; time from meeting the criteria to exit; proportion of night exits; distance between length-of-stay distributions; ICU death | Whether the path measures in which the simulator is strong improve with more data |

The two primary comparisons are judged separately and are not combined into one conclusion.

**Relative learning gain (key secondary comparison).** Δ = (B_simulator,all − B_simulator,R0) − (B_GBM,all − B_GBM,R0), where B is the 24-hour live exit Brier score (lower is better) and “all” means 100% of group 2a. Δ < 0 means the simulator gained more improvement from the added data; $\Delta > 0$ means GBM gained more; a 95% confidence interval containing 0 means there is not enough evidence to judge which model gained more. The interval is computed from 2,000 hospital-cluster bootstrap samples (seed 20261111): in each resample, the four Brier scores and $\Delta$ are computed together on the same set of hospitals, preserving the pairing, rather than subtracting the four separate confidence intervals. No model training or simulation is added.

Learning curves are descriptive only, and trends are not tested. Changes in group 2a include increases in both patients and hospitals and are not attributed to data volume alone; only changes in group 2b (hospitals fixed) can be described as “changes as the number of patients increases”, and even these are not interpreted causally.

##### *2.4a Sensitivity analyses S-a and S-b (scope fixed in advance)*

| | Content | Scope |
| --- | --- | --- |
| S-a | Exclude one hospital [ID withheld] (35 patients) | Only at 100% of group 2a (the complete-data training point) and its references R0 and GBM (group 2a 100% and R0). The hospital is excluded from both training and evaluation; R0 is trained only on MIMIC, so only its evaluation sample is affected |
| S-b | Clock offsets of the 7 hospitals in the West and the 1 with unknown region changed to −8 | Same scope. Training and evaluation inputs of the hospitals concerned both use the new offset (hourly clock blocks and local clock time at admission recomputed with the new offset; weekdays still random); for R0, only evaluation inputs are affected |

- Each sensitivity analysis reports the two primary comparisons, the relative learning gain $\Delta$, and the difference from the main analysis.
- Both serve only to test whether the conclusions depend on these two inputs; they are not used to reselect the rules of the main analysis, and the main analysis is not changed according to their results.
- They are not repeated at the other 10 training points.

##### *2.5 What is not done*

- Model types or hyperparameters are not reselected (if more data call for more complex models, this is listed as a limitation and next step).
- Inputs, training points or comparisons are not changed after Part 3 outcomes have been seen.

- Training-data combinations are not selected by Brier score.
- No causal interpretation is made and no recommendation on transfer timing is given.
- No claim is made that the models learn by themselves or continuously; only learning curves under pre-specified batch retraining are reported.

#### 3. Pre-run quality control (no outcomes involved)

- MIMIC and eICU patient identifiers do not overlap (preliminary check on 14 November 2026: no overlap in any of the six tables); columns are consistent after merging.
- Numbers of patients and hospitals at each training point, and the number of events in the rarest class of each module.
- Test hospitals never appear in the corresponding training set (program assertion).
- The evaluation sample is identical to Part 1 (program assertion).
- Reproduction check of R0 against the frozen model (section 2.2a), written into the quality-control table; stop if not passed.
- The order in which group 2a adds hospitals and the patient sampling of group 2b are generated and archived before running (identifiers and counts only, no outcomes) and not changed afterwards.
- Numbers of patients and hospitals listed for each training point; patients of groups 2a and 2b at the same percentage shown side by side.
- **Case mix of training sets**: for each training point and fold, report age (median and quartiles), stroke subtype mix, proportion with a neuro ICU as first unit, hospital size (median and range of patients per hospital), and the actual numbers of patients and hospitals. Used only to interpret differences between groups 2a and 2b; not used to adjust the order of hospital addition, resample, or select training points after the fact.

#### 4. Estimated run time

Eleven simulator training points (R0; group 1: 25%, 50%; group 2a: 25%, 50%, 75%, 100%; group 2b: 25%, 50%, 75%; group 3: 100%). Groups 2a, 2b and 3 are trained separately in each of 5 folds; R0 and group 1 are trained once but still evaluated by fold. Each simulation runs 1,000 times; at the speed of Part 2, about 16–22 hours in total, GBM about 2 hours, run over two nights. Sensitivity analyses S-a and S-b about 2 hours each (5 folds of the complete-data point plus evaluation of the references). The computer is kept awake, and no other memory-intensive task is run at the same time.

#### 5. Presentation in the manuscript

- Paper 5 becomes three parts: unchanged external validation; input correction; learning curves under data expansion. The terms used are “ability to learn from additional data” or “learning curves under data expansion”, not terms implying that the models learn by themselves. Title, abstract and conclusions are rewritten for three parts; the exact wording is decided after the results are available.

- The methods state that Part 3 was designed after the results of Parts 1 and 2 had been seen and was locked separately.
- Limitations: test hospitals and eICU training hospitals come from the same database (2014–2015), so improvement in group 2 may partly come from “being more like the test hospitals”, which group 3 partly separates; in group 2a, patients and hospitals increase together, which group 2b partly separates; hyperparameters are fixed; this is pre-specified batch retraining, not learning by the models themselves after deployment.

#### 6. Decisions taken (review comments, 14 November 2026)

1. 3a first; 3b after locking.
2. Group 1 is kept.
3. The order in which group 2a adds hospitals is fixed once in advance with a fixed seed (one order); several orders are not repeated.
4. This plan and the 3a results are sent to the clinical reviewer.
5. 3a passed (14 November 2026); clock time and the hospital without usable GCS values are unchanged in the main analysis, each with a sensitivity analysis; the scope of 3a is not extended further, and the learning curves are not redesigned.

#### 7. Revisions (v0.1 → v0.2, following review)

| Review comment | v0.1 | v0.2 |
| --- | --- | --- |
| 1. Data volume and hospital source mixed together | Group 2 only added hospitals in batches | Kept as group 2a; new group 2b (all training hospitals fixed, patients increasing by percentage); changes in group 2a not attributed to data volume alone |
| 2. Group 1 at 100% is not necessarily the frozen model | Written as “group 1 at 100% is the frozen model itself” | Deleted; frozen model A and MIMIC-retrained model R0 distinguished; reproduction check before running, stop if not passed; comparisons between training points use R0 as reference |
| 3. Better performance is not models learning by themselves | Learning by the model itself stated as the aim of the test | States explicitly that only pre-specified batch retraining is tested; wording changed to “ability to learn from additional data / learning curves under data expansion”; “what is not done” adds that no claim is made that the models learn by themselves or continuously |
| Part 2 conclusions cannot be a premise | Section 0 restated the Part 2 conclusions | Section 0 changed to “the conclusions rest on the formal results of the locked analyses”; the design of Part 3 does not depend on the Part 2 results |
| The four other | To be decided | Written into section 6 following review |

| Review comment | v0.1 | v0.2 |
| --- | --- | --- |
| decisions | | |

#### 8. Revisions (v0.2 → v0.3, 14 November 2026, both additions approved in review)

| Addition | Content |
| --- | --- |
| 1. Relative learning gain | New key secondary comparison Δ (section 2.4); interval computed in pairs by hospital-cluster bootstrap; the two primary comparisons unchanged; no training or simulation added |
| 2. Case mix of training sets | The quality-control table reports age, stroke subtype, neuro ICU proportion, hospital size, numbers of patients and hospitals for each training point (section 3); not used for adjustment after the fact |

Order of work (review comment): 3a first (checking only input terms, mappings, distributions and timing patterns of records); v0.3 sent to the clinical reviewer together with the 3a results; whether to lock 3b decided only after review; no Part 3 model training or outcome evaluation before locking.

#### 9. Revisions (v0.3 → v0.4, 14 November 2026, following review)

| Content | v0.4 |
| --- | --- |
| 3a results and handling | New section 1.1: main analysis keeps clock offsets and the hospital without usable GCS values; seizures stated as not observable; admission source and physicalExam GCS pending clinical review |
| Conditions before locking | New section 1.2: clinical review comments handled before locking; if a mapping must be revised, it is revised and refrozen as v1.2 first, then the plan is locked |
| Sensitivity analyses | New section 2.4a: S-a (excluding the hospital without usable GCS values) and S-b (offset −8 in 8 hospitals), carried out only at 100% of group 2a and the R0 and GBM references; not used to reselect the rules of the main analysis |
| Estimated run time | S-a and S-b about 2 hours each added |

#### 10. Revisions (v0.4 → v0.5, 14 November 2026, following methodological review)

| Content | v0.5 |
| --- | --- |
| Inheritance of parameters for modules with too few events (section 2.3) | “Previous training point” changed to a fixed source per group: groups 1, 2a and 2b inherit from the next smaller point in the group, the first point from R0; group 2b never inherits from 2a; group 3 may inherit R0 and is then not called a strictly eICU-only model; expected inheritance listed before running and checked after |
| Interpretation of group 3 (section 2.4) | Group 3 − group 2a (100%) interpreted as a comparison of training schemes, without claiming to fully isolate the effect of the data source (review comment, 14 November 2026) |
| Other | Unchanged |

#### 11. Locking record (14 November 2026)

| Item | Content |
| --- | --- |
| Methodological review | v0.5 approved methodologically, with no further changes requested; methodological review closed (14 November 2026) |
| Clinical review | The three questions of the review document 10_paper5_eicu_simulator/review/PART3A_INPUT_CHECK_FOR_REVIEW. Ping Lei relayed: “the reviewer has confirmed; entirely correct” (14 November 2026). That is: (1) eICU Other Hospital and Direct Admit classified as direct, kept; (2) the hospital without usable GCS values kept in the main analysis, with its exclusion as sensitivity analysis S-a; (3) GCS from physicalExam not used as an hourly source |
| Input version | No mapping revision needed; 3b uses the Part 2 v1.1 inputs (the inputs of U1); no v1.2 is produced |
| Order of work (approved by Ping Lei) | Pre-run quality control (R0 reproduction check, expected inheritance, case mix) → small-sample test → formal run (over two nights) |
| Status before locking | No Part 3 model training or outcome evaluation had been done |
| Version | v0.1–v0.5 kept; v1.0 read-only, hashes below |

#### Appendix: file hashes at locking of v1.0 (SHA-256)

The first line is the v1.0 text before this appendix was written; the others are input files used by 3b (10_paper5_eicu_simulator/).

```
054c67d498d734c6fc1201de51b5ed122d297e72bbc15625744b224691d9e5d6  第五篇_第三部分_数据量与模型学习方案_v1.0.md
07fbe8a051b92d22c5c66b4e61c607d1c84f0d77b3111870f13769f706146513  work/hourly_components.pkl
8009cb431bb0d89f76a1c3399887927ec8496289c27e1fa7f868d32ef04f5881  work_var/P2_U1/v1_hourly.pkl
4a4f20d25aa56e8087f7a2783b5315862281ffdb44fffcc2dab2406f2668e153  prelock/固定名单_医院钟点偏移.csv
6d736d5ac54b3af6e914240ff8dac0f87e256f9eb109fcb451f987a735094929  frozen_boundary_devices_v1.0.csv
```

---

### Part 3a: report on checking the remaining inputs (14 November 2026, without looking at any outcome)

Basis: Part 3 plan v0.3, section 1. Only input terms, mappings, distributions and timing patterns of records were used; no Part 3 outcome was computed, and exit times and deaths were not used. Scripts: `36_part3a_clock.py`, `37_part3a_inputs.py`, `38_part3a_mimic_gcs_clock.py` (`10_paper5_eicu_simulator/`). Summary tables: `audit/t36_*.csv`, `audit/t37_*.csv`, `audit/t38_*.csv`. Population: primary population (36 hospitals, 2,911 patients); inputs are Part 2 v1.1 (the inputs of U1); comparator is the MIMIC-IV development period (≤2016).

#### Conclusion (in one sentence)

**No input-mapping error requiring change was found.** Two issues need the clinical reviewer’s judgement: one hospital has almost no usable GCS values; clock time can be checked only to ±1 hour. It is proposed that the main-analysis inputs of 3b stay at v1.1, and that these two issues become pre-specified sensitivity analyses (see section 5).

#### 1 Local clock time

**Method.** The locked offsets were inferred from the clock times of laboratory blood draws, with candidates only within the region’s time zones (±1 hour, corresponding to daylight saving time). This check used two independent kinds of records, unrelated to laboratory tests and to outcomes:

times of GCS records and times of order entry. With Northeast hospitals (offset fixed at −5) as reference, the best offset for each hospital was chosen by the same method as at locking; MIMIC-IV (Boston) clock times of GCS records and laboratory tests served as an external reference.

**Results.**

| Region | Hospitals | Both markers agree with the locked offset | Both markers agree on another offset | Markers contradict each other |
| --- | --- | --- | --- | --- |
| Northeast | 4 | 4 | 0 | 0 |
| South | 11 | 6 | 1 | 4 |
| Midwest | 13 | 3 | 2 | 8 |
| West | 7 | 0 | 6 (all pointing to −8; locked −7) | 1 |
| Region unknown | 1 | 0 | 1 (pointing to −8; locked −7) | 0 |

In 13 hospitals, both markers could be assessed and both agreed with the locked offset.

**Interpretation.** Both markers are influenced by each hospital’s working habits and cannot be precise to 1 hour: - GCS is usually recorded every 2 hours. The MIMIC reference shows that the L1 distance alternates between odd and even shifts (for example, shifting the Northeast reference by 0 / ±1 / ±2 hours gives 0.691 / 0.514–0.609 / 0.691), reflecting whether each hospital records at odd or even hours, not the time offset. Western hospitals are closest to MIMIC GCS clock times under the locked offset (0.456; shifted ±1 hour, 1.09–1.10), the opposite of the conclusion given by the Northeast reference. - Order entry is influenced by ward-round times; for Western hospitals, the best of all offsets from −9 to −3 was mostly −9, outside any time zone, showing that it reflects the working rhythm, not the clock. - External check of laboratory clock times:

eICU Northeast laboratory clock times are closest to MIMIC when shifted by −6 (0.268; 0.388 at −5), which may likewise reflect different blood-draw habits.

**Judgement.** Current records cannot verify the time offset more precisely than ±1 hour; there is no evidence that the locked offsets are wrong by more than 1 hour. Part 1 already has a ±1-hour sensitivity analysis (S2). The difference in night exits seen in Part 1 is about 22 percentage points; a one-hour offset moves only 1 hour at each end of the night period, and is inferred to be insufficient to explain this difference on its own (this is reasoning, not tested with outcomes).

#### 2 Remaining readiness criteria (share of ICU hours, eICU against the MIMIC development period)

Screening rule (written in advance, used only to highlight items): ratio > 1.5 or < 0.67, and absolute difference ≥ 2 percentage points.

| Criterion not met | eICU (%) | MIMIC (%) | Ratio | eICU hospital median (range) | Screen |
| --- | --- | --- | --- | --- | --- |
| Respiratory support (U1) | 29.8 | 45.7 | 0.65 | 29.6 (10.6–68.1) | Flagged |
| Vasopressor infusion | 7.4 | 10.8 | 0.69 | 6.5 (0.6–29.2) | — |
| Intravenous antihypertensive infusion | 9.0 | 7.3 | 1.23 | 6.9 (0.4–31.3) | — |
| Within 24 hours of reperfusion | 3.8 | 3.1 | 1.23 | 4.0 (0.8–13.9) | — |
| Metabolic abnormality or treatment | 18.3 | 13.4 | 1.37 | 15.4 (1.8–53.1) | — |
| Continuous sedation | 19.9 | 18.3 | 1.09 | 19.6 (2.6–47.3) | — |
| RASS agitation | 0.2 | 0.7 | 0.34 | 0.0 (0.0–0.9) | — |
| Seizure | 0.0 | 1.0 | 0 | 0.0 | — (see below) |
| Confirmed GCS decline | 3.5 | 5.5 | 0.64 | 3.6 (0.0–9.1) | — |
| GCS not recorded (eICU 8 | 11.0 | 4.5 | 2.45 | 6.9 (0.4–99.4) | Flagged |

| Criterion not met | eICU (%) | MIMIC (%) | Ratio | eICU hospital median (range) | Screen |
| --- | --- | --- | --- | --- | --- |
| hours; MIMIC 6 hours) | | | | | |
| GCS not recorded (eICU 8 hours; MIMIC 8 hours) | 11.0 | 3.3 | 3.32 | As above | Flagged |
| All six met (U1) | 40.9 | 37.0 | — | — | — |

Hospitals: the 28 with ≥ 20 patients. Components of the eICU metabolic criterion: abnormal laboratory results 7.7%, events (such as transfusion, hypertonic saline, mannitol) 6.3%, insulin infusion 7.4% (MIMIC has only the combined value).

*Translator’s note: the row “RASS agitation” translates “RASS 深镇静” (literally “RASS deep sedation”) as it appears in the original; under the mapping table (S2, section 6.3) this component is RASS ≥ +3.*

**Item by item.** - **Respiratory support.** After the Part 2 correction it is lower than in the MIMIC development period (29.8% against 45.7%) but close to MIMIC 2017–2019 (27.7%). Being lower than MIMIC does not in itself prove undercounting (already recorded at the Part 2 revision). No further change is proposed. - **GCS not recorded.** Concentrated in a few hospitals. **One hospital [ID withheld] (35 patients) has 99.4% of hours classified as GCS not recorded**: it has GCS entries in nurseCharting, but almost none have values (numeric records make up only 0.2% of the eye, verbal and motor entries). This is not a mapping error but essentially missing GCS values in that hospital. It passed the locked rule for primary hospitals (taken from Paper 2’s “GCS charting coverage” criterion), possibly because that criterion counts entries rather than values. The other hospitals with high shares of GCS not recorded (32–36%) also have a few GCS records in the physicalExam table (about 4–9 per stay), far fewer than hourly assessment requires, insufficient as an hourly source; adding them is not proposed. -

**Seizures.** eICU has no time-stamped seizure observations; mapping table v1.0, section 6.3, specified in advance “not observable, treated as no seizure”, which is disclosed in the manuscript. Not an error. - **All other items** are within the screening range.

#### 3 Inputs of the destination module

| Input | Value | eICU (%) | MIMIC (%) | Screen |
| --- | --- | --- | --- | --- |
| Unit type (hourly) | Standard ICU / neuro intermediate care | 97.1 / 2.9 | 96.3 / 3.7 | — |
| Clock block (hourly, 6 blocks) | Each block | 16.3–17.0 | 16.3–17.0 | — |
| Admission source (per patient) | Emergency department | 67.9 | 72.7 | — |
| | Operating room | 5.3 | 5.3 | — |
| | Direct admission | 18.2 | 7.2 | Flagged |
| | Ward | 7.5 | 14.8 | Flagged |
| | Another ICU | 1.1 | 0.1 | — |

“Direct admission” in eICU comes from Direct Admit (388 patients) and Other Hospital (143 patients), classified as direct by the rules of mapping table v1.0; “ward” comes from Floor (191 patients) and Acute Care/Floor (26 patients). The rules were applied correctly; the difference may reflect different admission practices in the two settings, or the way of classifying, and needs the clinical reviewer’s judgement.

#### 4 Not checked

- Weekday: not available in eICU, assigned at random; cannot be checked.
- Inputs of the condition states (hidden Markov model): externally validated in Paper 2; not repeated here.

#### 5 Proposals (for confirmation by the clinical reviewer)

1. **Keep the main-analysis inputs of 3b at v1.1** (no change to clock offsets, GCS sources or the admission-source mapping). Reasons: no mapping error was found; clock time can

be checked only to ±1 hour; the problem of the hospital without usable GCS values is missing data, not a rule.

2. **Add two pre-specified sensitivity analyses to the 3b plan** (written into v0.4, fixed before locking):
   - S-a: exclude the hospital without usable GCS values, from both training and evaluation;
   - S-b: change the offset of the 7 Western hospitals and the 1 hospital with unknown region to −8 (the direction on which both markers agree). Both are based only on input distributions and are fixed before any Part 3 outcome is examined.
3. Questions for the clinical reviewer: (a) whether classifying eICU admission sources “Direct Admit” and “Other Hospital” as direct is appropriate; (b) whether the handling of the hospital without usable GCS values is agreed; (c) whether not using GCS from physicalExam as an hourly source is agreed.
